# Development and initial psychometric evaluation of a postural health literacy scale (PHL-14) among Chinese university students

**DOI:** 10.64898/2026.12.27.26371539

**Authors:** Kai Ding, Zhi Li

## Abstract

**Background:** Health literacy — the ability to access, understand, appraise and apply health information — shapes health behaviour; no posture instrument is framed on it (documented single-reviewer scoping search). We developed and evaluated the Postural Health Literacy Scale (PHL-14), a posture-specific instrument with uneven coverage of the four processes (access 1, understand 1, appraise 4, apply 5, 3 outside).

**Methods:** Preregistered (AsPredicted #302421) in Chinese university students, oversampling sports majors: exploratory factor analysis (Wave 1, *N* = 1,231); confirmatory factor analysis, invariance, validity testing (Wave 2, *N* = 781); two-week retest (Wave 3, *n* = 74 matched pairs).

**Results:** A dominantly unidimensional structure with two weak specifics was recovered in all three administrations, post hoc (the preregistered three-factor model did not hold in Wave 1) but the two-factor CFA missed the a priori absolute-fit criteria on three of four indices (CFI .936, TLI .923, RMSEA .134; SRMR .043). Internal consistency was high (***α*** .865–.931; ***ω_h_*** .867, not separable from response style). Scores correlated weakly with pain (*r* = ***−***.217) and pain-site count (***ρ*** = ***−***.176), adding 2.1% of variance beyond general health literacy; sports majors scored higher (*d* = .50, ***≈***0 after covariates); scalar invariance provisional, total score only; uniform DIF on 7 of 14 items.

**Two-week reliability was not supported: ICC(2,1) .492 (95% CI .297–.648), SEM 0.71, SDC_95_ 1.98.** Pairing error is bounded: on the sex-based definition at most 17% of pairs can be incidental collisions, capping the reliability implied by .492 at about .59; the observed-score interval excludes .70, the de-attenuated does not (Layer 3). All 14 items showed ceiling effects; the HLS-EU-Q16 was equally unstable (.414).

**Conclusions:** The PHL-14 is, provisionally, usable only for group-level cross-sectional comparison of mean total scores, allowing for measurement error; correlational uses are attenuated; no item-level comparison with existing instruments was possible. It is a determinant-side measure for group-level HRQoL research, not an outcome (§4.4). Neither the preregistered reliability criterion **(.70)** nor the summary criterion (5 of 7) was met, so any use requiring temporal stability is not supported. Group comparisons must allow for DIF; the ceiling is the main lever.

## 1 Background

Health literacy — the knowledge, motivation and competences to access, understand, appraise and apply health information [1] — is one of the few modifiable determinants of health behaviour that can be addressed through education. The HLS-EU matrix crosses those four processes with three domains (health care, disease prevention, health promotion); the domain axis was not used here, so the content of the present instrument is specified by the four processes alone. Most of the health literacy measurement effort has gone into general instruments such as the HLS-EU questionnaires [2], and a more recent strand has built instruments for specific domains: oral health [3], orthodontics [4], sleep in college students [5], and musculoskeletal problems [6, 7]. Whether general health literacy carries over to posture is itself doubtful: among 274 office workers it was essentially unrelated to postural habits and awareness [8]. The two are nevertheless not independent constructs, and H3 asks how far a posture-specific measure tracks general health literacy rather than assuming it does not (observed *r* = .408; §3.4).

### No posture instrument framed on health literacy was identified, to the limit of the search reported below

This matters because postural behaviour is a plausible behavioural pathway to a common complaint. Low back pain affected 635 million people worldwide in 2023 and remains a leading cause of disability [9]; musculoskeletal pain is common in Chinese university students — 58.7% in a single-university sample of 9,122 (neck 43.6%, back 37.1%, shoulder 36.2%) [10] and 44.4% neck pain in a medical-and-dental sample [11]. Its main exposures — prolonged sitting, screen use, sustained unergonomic study posture — fall squarely where a health-literacy approach would be applied: in that 9,122-student sample, sedentary time (OR 1.33) and longer screen time (OR 1.49) were associated with pain [10], and a 1-year cohort of 684 undergraduates found 46% developed new neck pain [12].

Instruments that measure *posture-related knowledge, beliefs or behaviour* do exist, but they are of three quite different kinds, and conflating them would misrepresent the field.

### Instruments with genuine structural evidence, but not built on health literacy

The Postural Awareness Scale (PAS; 12 items, two factors, *n* = 512) [13] and the Postural Habits and Awareness Scale (PHAS; 19 items, four factors, *n* = 278) [14] measure postural awareness and habits — the content closest to the present instrument — and their psychometric evidence is not weak; neither is framed in terms of health literacy.

### Knowledge tests whose evidence is thinner

A separate group measures ergonomics or back-care knowledge — for example the back-care knowledge questionnaire for adolescents (*α* = .82; test–retest .76) [15] and a review listing 21 cited reports, most without validity evidence, whose own instrument was evaluated in ten students [16]; that figure counts reports, not scales, and we rely on those authors’ descriptions.

### Terminological overlap

A Polish family is called the Body Posture Literacy Questionnaire, but “literacy” there means recognition and naming of postural abnormalities and ergonomic knowledge, in teachers and parents, without factor analysis, and its development paper does not use the term “health literacy” [17–20]; a Persian adaptation has since been reported, and a Chinese posture cognition scale for university students (13 items, *α* = .959, *n* = 372) reports internal consistency and associations only [21, 22] (Supplementary Table S1).

### We identified no instrument that operationalises posture through a health literacy framework

The search behind that statement is documented query by query (126 queries) in Supplementary Table S1, seventeen sources searched on 21– 25 December 2026 — after the Wave 2 analyses had been closed, so that the gap statement could be re-checked against a documented search rather than asserted. The Chinese databases were screened only in part, so this is a scoped statement about what our search found, not a claim that no such instrument exists; the posture instruments we did identify are knowledge tests, behaviour checklists or belief questionnaires. The closest prior family — a Polish *Body Posture Literacy Questionnaire* — is thinly indexed, so most sources missed at least one of its reports; the per-source detail, the query-level record and the zero that is an artefact of query syntax are in Table S1 and its notes.We therefore developed and evaluated a postural health literacy instrument — the PHL-14, 14 items on a 7-point scale, organised into a cognitive–awareness factor and a behavioural self-regulation factor, whose coverage of the four health literacy processes is uneven (access 1 item, understand 1, appraise 4, apply 5, 3 outside them — limitation 7) — in a preregistered study (AsPredicted #302421) across three administrations: an exploratory sample (*N* = 1,231), a confirmatory sample recruited five months later (*N* = 781), and a two-week retest subsample (*n* = 74 matched pairs). The evaluation addressed structural validity and measurement invariance, internal consistency, criterion-related and incremental validity, known-groups differences, and fitness for use.

We made the last question explicit rather than implicit, because the required precision depends entirely on the intended use. Group-level, cross-sectional uses tolerate moderate measurement error; individual-level uses do not. We therefore preregistered a reliability criterion (ICC *≥* .70, the conventional criterion for group-level comparison [23]) and report it alongside the smallest detectable change (SDC_95_), so that the boundary of use can be read off the data. We deliberately set no second, preregistered threshold for individual-level use: .90 or above is a rule of thumb conventionally quoted for decisions about individuals, not a criterion registered for this construct (§2.9). Because the retest administration departed from the registered protocol by carrying the full ancillary battery, an established general health literacy instrument (HLS-EU-Q16) was administered on both occasions to the same respondents; we use this, post hoc, as an internal comparator for interpreting the stability of the PHL-14 (§2.10, §3.5).

All preregistered hypotheses are reported, including those that were not supported. Health-related quality of life in university students is plausibly conditioned by musculoskeletal pain and by the health literacy that shapes how it is self-managed [1], so a posture-specific health literacy instrument is, provisionally, a determinant-side measure for group-level, cross-sectional HRQoL research rather than a competing outcome instrument (§4.4, Table 8).

### What this instrument is for

A health-literacy instrument of this kind enters musculoskeletal outcome research as an exposure or a mediator rather than as an endpoint — the literacy-in-musculoskeletal-problems questionnaire evaluated in *Health and Quality of Life Outcomes* is of that kind [6] — so what follows is not a new quality-of-life outcome measure but a bounded account of what the PHL-14 score does and does not license (§4.4).

## 2 Methods

### 2.1 Overview of the development and evaluation process

The Postural Health Literacy Scale (PHL) was developed and evaluated in five phases: (a) deductive item generation followed by a three-round modified Delphi expert consultation; (b) three rounds of cognitive interviewing with the target population; (c) exploratory factor analysis (EFA) in an administratively separate sample (Wave 1); (d) confirmatory factor analysis (CFA), measurement invariance testing, and hypothesis testing in a second administratively separate sample (Wave 2); and (e) a two-week test–retest reliability assessment in a subsample of Wave 2.

The study protocol, including the item–reduction rule, the cleaning rules, and the hypothesis set, was registered on AsPredicted (#302421) on 17 July 2026, with the confirmation receipt archived. Deviations from the registered protocol are reported in §2.10.

#### Documented chronology

Registration 17 July 2026 (AsPredicted #302421); ethics approval 18 July 2026 (XAWL-2026005); release of the Wave 1 questionnaire 18 July 2026 at 12:43, the same date as the approval; Wave 1 data export 20 July 2026; Wave 2 export 12 December 2026; Wave 3 export 21–22 December 2026. The instrument was therefore not in the field before the approval date, and the export post-dates the registration by three days. What the record cannot establish is the order of the two events within 18 July, because the approval letter carries no time of signature and the Wave 1 export carries no per-response timestamps; we therefore claim only that registration (17 July) and the approval and release (18 July) precede the export (20 July). The platform’s own activity records list the three questionnaires with their response counts — 1,466 (Wave 1, activity 373423419, opened 18 July 12:43, first submission 12:48:59), 870 (Wave 2, 373680332, 7 December 10:02, first submission 10:12:58) and 425 (Wave 3 retest, 404341579, 21 December 09:45, first submission 09:57:33) — so release times and the counts in §3 can be checked against the platform, not only against our export files. The field window is Saturday 18 July to Monday 20 July, a weekend that the WeChat-based distribution route of §2.2 accounts for; the first recorded submission is five minutes after release (§4.5).

### 2.2 Setting, sampling and wave structure

#### Setting

The study was conducted at a single public university in Xi’an, Shaanxi Province, China, with recruitment coordinated through the School of Physical Education. Participation was voluntary and anonymous, and all data were collected through an online survey platform (Wenjuanxing).

#### Sampling frame and sampling unit

The sampling frame was the roster of undergraduate teaching classes at one Chinese public university; the class, not the individual, was the sampling unit, because the approved protocol administers the questionnaire to whole classes together — the link distributed through each class’s WeChat group, completed during a class-meeting or self-study period and **not during timetabled teaching** (Ethics approval XAWL-2026005; the platform’s own source analysis confirms the route, **97.95% of Wave 1 responses arriving through WeChat** and the remainder as direct mobile submissions, from a single campus IP range in Xi’an). Respondents within a class share a recruitment context, which is why all model-based analyses account for clustering by teaching class (§2.6, §2.9), although only a small fraction of between-person variance in the total score was attributable to class membership (class-level ICC .111; design effect 1.35).

#### Purposive sampling and deliberate oversampling

This is a purposive sample. Sports-related majors were deliberately oversampled to ensure an adequate subgroup for measurement invariance testing and known-groups comparison:

“Sports-related majors were deliberately oversampled in both waves to ensure adequate subgroup size for measurement invariance testing and known-groups validation, and to keep the two waves compositionally comparable for the EFA-to-CFA cross-sample replication. The sample is therefore not intended to represent the major distribution of the general university population, and prevalence estimates should not be generalized.”

Achieved sports-major proportions were lower than planned (6.4% in Wave 1 and 24.1% in Wave 2, against a target of approximately 40%; §2.10). Reported prevalence-type estimates from these samples should therefore not be read as population prevalence.

#### Wave structure

Three administrations were carried out (Table 1):

**Table 1.** The three administrations: field period, role, and the number of responses retained.

|  | Field period | Role | Raw responses | Analytic sample |
|---|---|---|---|---|
| **Wave 1** | July 2026 | Item reduction and EFA | 1,466 | 1,231 |
| **Wave 2** | 7–11 December 2026 | CFA, measurement invariance, criterion validity, known groups | 870 | 781 (758 listwise for CFA) |
| **Wave 3 (retest)** | 21 December 2026 | Two-week test–retest reliability | 425 | 74 matched pairs |

Waves 1 and 2 were two administrations five months apart to a largely different cohort (64.6% of Wave 2 were first-year students not yet enrolled at Wave 1). They are administratively separate rather than independent: the anonymous pairing codes collected in both waves shared 18 codes, and the overlap this implies cannot be pinned down from the codes — the two available readings put it between about 4% and 27% of Wave 2 (§3.7). The registered protocol had specified stratified cluster randomisation of whole classes to the two waves; this was not carried out (§2.10, deviation 1).

### 2.3 Phase 1: Item generation and Delphi expert consultation

The item pool was generated deductively within the access–understand–appraise–apply framework of health literacy [1]. Those four processes specify the *content* to be sampled. They are not a hypothesis about the factor structure. For expert rating, the pool was organised into three content dimensions: cognition (COG), awareness (AWA) and behavioural self-regulation (CON). The 46 items were distributed COG 16, AWA 13, CON 17, and the experts rated them on those three dimensions rather than on the four processes. Supplementary Table S9 lists the 14 retained items and the process each draws on; that assignment is our own post hoc content judgement for the table. The panel did not rate it; it carries no rater-agreement estimate, and it is not an empirically tested structure.

Thirteen experts drawn from sports medicine and spinal biomechanics, health psychology and embodied cognition, spinal surgery, public health, physical education, educational administration, and health technology rated each item on a 5-point necessity scale (1 = *not necessary*, 5 = *essential* ) across three rounds. Open-ended feedback on item wording, dimension assignment, and construct coverage was solicited in each round.

Items were retained if their mean necessity rating was *≥* 3.5, and in Round 3 a stricter threshold of *≥* 4.0 was applied to a subset of contested items; 23 of the 46 items were rated 4 or 5 by at least 10 of the 13 experts in Round 1. That figure is a consensus count, not a content validity ratio: CVR requires the dichotomous essential / not essential judgement for which the Lawshe [24] critical value of .54 was derived [25], and 10 of 13 is I-CVI = .77, below the .78 cut-off. No CVR values are reported, because the item-level progression was not retained (§4.5; §2.10, deviation 4). Items failing either criterion, or judged by the research team to suffer from construct contamination, were revised or removed.

Round 1 removed three items judged to be construct-contaminated or semantically redundant (COG09, mean = 1.69; AWA10, mean = 1.08; CON16, mean = 1.31). Round 2 revised six contested items and evaluated seven newly proposed candidate items (N01–N07). Round 3 converted the procedure into a voting format for seven remaining agenda items, and the panel rejected the addition of any fourth dimension (6 votes against, 3 undecided, 4 in favour of an extension module). The final instrument comprised 16 core items plus one candidate item, with an optional three-item digital postural health literacy (DPHL) extension module that was not administered in this study.

### 2.4 Phase 2: Cognitive interviewing

Three rounds of cognitive interviewing were conducted with Chinese undergraduates following the paradigm of Willis [26], combining concurrent think-aloud with scripted verbal probing; 21 individuals took part (Round 1 *n* = 15; Round 2 *n* = 5 re-tests of instructed items; Round 3 *n* = 5 new respondents, self-completion first). No item was removed on the basis of the interviews; three wording disputes were adjudicated and four changes were made (a situational frame, a “not applicable” option, a two-part spinal-disease screening item, and an anatomical figure for the NMQ). Interviews were documented as interviewer-prepared summaries rather than verbatim transcripts (§4.5).

- Round 1 (*n* = 15; 7 sports majors, 8 non-sports; years 1–4) addressed all 17 items. This round produced the v1.0 instrument: a daily-life situational frame was added to the response instructions; an “not applicable” option was added to the item on differentiating exercise-related from sedentary soreness; the frequency wording of two CON items was revised; the item ordering was adjusted; and the NMQ body-part figure was introduced.
- Round 2 (*n* = 5; targeted re-testing of revised and untested items) produced v1.1, including a two-question version of the spinal-surgery screening item (10a/10b), explicit definitions of the situational frame, and an explicit solar-calendar instruction for the retest pairing code.
- Round 3 (*n* = 5; entirely new participants) produced v1.2, adding a parenthetical clarification to the rehabilitation-exclusion item, labelling the NMQ demarcation lines in text, and revising the wording of the birth-date field.

### 2.5 Phase 3: Wave 1 — exploratory factor analysis

#### Participants and procedure

Wave 1 data were collected in July 2026 via an anonymous online questionnaire (Wenjuanxing platform) distributed to undergraduates at a single Chinese university. Participation was voluntary and required digital informed consent on the first page.

#### Sample

Of 1,466 responses, 1,231 (84.0%) were retained after applying the pre-registered cleaning cascade in a fixed order: (i) non-undergraduate educational stage (*n* = 27 excluded); (ii) self-reported spinal surgery or current musculoskeletal rehabilitation (*n* = 59); (iii) out-of-range values set to missing (age 2, height 8, weight 4 cases); (iv) more than 3 missing values among the 16 core PHL items (*n* = 22); (v) both instructional manipulation checks answered incorrectly (*n* = 127). Retained participants had a mean age of 20.3 years (*SD* = 1.3); 81.2% were female; 6.4% were sports majors; the distribution across academic years 1–4 was 25.8%, 28.8%, 40.5%, and 4.8%.

#### Instrument

All 17 PHL items were administered on a 7-point agreement scale (1 = *completely disagree* to 7 = *completely agree*), with the response instructions specifying a daily-life (non-training) situational frame.

#### Analytic procedure

EFA on the polychoric matrix (WLS extraction, promax/oblimin rotation), with the number of factors fixed by parallel analysis (1,000 simulated datasets). WLS extraction and oblique rotation were fixed in advance because the items are ordinal and the two content domains were expected to correlate (extraction choices in Supplementary Text S1). The preregistered item-reduction rule required both |*λ*| < .40 on all factors and corrected item–total correlation < .30 for removal.

#### Results of the reduction rule and the construct-level decision

No item satisfied both criteria. Three items were nonetheless excluded on construct-level grounds, each supported by three converging internal indices (CITC, correlation with the total score, and factor assignment — all from the same sample, and none of them external): the item that distinguished exercise-related from prolonged-sitting soreness (item 18 of the administered 17-item pool) formed a singleton factor in all solutions with *≥* 4 factors and had CITC = .206; two reverse-keyed items — items 22 and 28 of the administered questionnaire (PHL items 11 and 17: “Even when I know a posture is bad for me, I still find it hard to change it” and “To be honest, I rarely pay attention to my own posture problems”) — formed a distinct method factor in every solution and had CITC of .004 and .006. Both were reverse-scored as 8 *−* x before any analysis, and both were answered across the whole range rather than piled at one end (item 22 *M* = 4.85, *SD* = 1.62; item 28 *M* = 3.82, *SD* = 1.79; response distributions in the Table S9 note). Their removal leaves the retained 14 items in a single agreement direction — the limitation recorded as §4.5 limitation 9. The exclusion of these three items is reported in the Results as a construct-level decision, explicitly distinguished from the preregistered empirical rule (§3.1).

AWA did not separate, so items 1–8 are reported as one cognitive–awareness factor. The resulting two-factor solution (8 items loading on a cognitive–awareness factor, 6 items on a behavioural self-regulation factor) was retained as the hypothesised structure for confirmatory testing in Wave 2.

### 2.6 Phase 4: Wave 2 — confirmatory factor analysis and measurement invariance

#### Participants and procedure

Wave 2 data were collected between 7 and 11 December 2026 using the same anonymous online platform, five months after Wave 1. This wave was recruited from a different cohort: 64.6% were first-year students who had not yet enrolled at the university when Wave 1 was conducted, and the sports-major proportion was deliberately higher (24.1% versus 6.4% in Wave 1) to permit measurement invariance testing and known-groups comparisons.

Two fields were added to the Wave 2 questionnaire and were not available in Wave 1: specific major name and self-reported teaching-class name (used solely to define a cluster variable for design-effect estimation).

#### Sample

Of 870 responses, 2 questionnaires that contained no PHL item at all (completed in 56 s and 71 s) were removed as abandoned, and 87 further cases were excluded by the same preregistered cascade (health screening *n* = 31; more than 3 missing core PHL items, *n* = 2; both manipulation checks incorrect, *n* = 54), yielding N = 781 (89.8%). Listwise deletion across the 14 items left N = 758 for CFA (2.9% loss). The removal of the two abandoned questionnaires is an addition to the preregistered cascade and is registered in Table S5 (deviation 14).

Retained participants had a mean age of 18.8 years (*SD* = 1.2); 62.5% were female; 24.1% were sports majors; 64.6% were first-year students. The two waves did not differ in the pattern of item-response quality indicators in the direction of lower quality in Wave 2 (see §3.7).

#### Analytic procedure

CFA used WLSMV for ordinal indicators in Mplus 8.3; because the class-level ICC exceeded .05, the primary confirmatory models used cluster-robust standard errors (TYPE = COMPLEX; CLUSTER = teaching class), and the models estimated in lavaan without clustering are identified in §3.1.2 (Table 3, rows 3–5). Fit was evaluated with the scaled *χ*^2^, CFI, TLI, RMSEA and SRMR, with CFI/TLI *≥* .95, RMSEA *≤* .08 and SRMR *≤* .08 fixed a priori as good fit and no post hoc modification. ΔCFI *≥ −*.010 was taken as the invariance criterion because *χ*^2^ difference tests are not comparable across these ordinal multi-group estimators (full procedure, Supplementary Text S1).

Four competing models were compared: a unidimensional model; the hypothesised two-factor model; a bifactor model (one general, two orthogonal specific factors); and an ESEM with two geomin-rotated factors.

Measurement invariance was tested in the sequence configural *→* metric *→* scalar with ΔCFI *≥ −*.010 as the criterion for non-invariance [27], on a five-category collapsed response format applied identically to both groups (some response categories were empty in the sports subgroup), with a continuous-item robust-ML test as a sparse-cell-free sensitivity check. The same sequence was run with sex as the grouping variable (*n* = 756) and the same item-level DIF procedure applied (§3.3, Supplementary Table S10); the design of both sequences, the reason for the collapse and the collinearity of the categorical and clustered estimators are set out in Supplementary Text S1.

### 2.7 Phase 5: Test–retest reliability

A subsample of Wave 2 respondents who had indicated willingness (*n* = 285 in the cleaned sample) was re-administered the 17 PHL items approximately two weeks after their initial completion (the retest day is taken as 21 December 2026: the platform’s response list records every retest submission on that date, the first at 09:57:33, but the export carries no per-response timestamps, so the interval was reconstructed from each respondent’s Wave 2 submission date; taking 22 December instead lengthens every interval by one day, and under neither reading does any pair exceed the 21-day rule). Matching used a self-generated anonymous code (maternal surname initial plus solar-calendar birth month and day), captured as two structured fields rather than a free-text string to reduce format errors.

#### Wave 3 rule set

The retest applied its own frozen rule set, not the Wave 1–2 cascade of §2.5, and the two differ in the opposite direction on attention checks (Table S5, deviation 12): Wave 3 excludes on completion time below 60 s and only flags check failures and straight-lining, which are therefore retained in the primary H9 analysis. The rule set in full is in Supplementary Text S3.

Test–retest reliability was quantified with the two-way random-effects, absolute-agreement, single-measure ICC (ICC(2,1)) — absolute agreement, because §4.4 treats the score as an absolute level rather than a rank order — for the PHL-14 total score and for each factor score, together with the standard error of measurement (SEM) and the smallest detectable change (SDC_95_). The preregistered criterion was ICC *≥* .70. Duplicate anonymous codes are disambiguated using sex and year of study only, fixed in advance of data inspection; teaching class, although also collected, was not used, because the preregistered rule specified those two variables only (§2.10). How the duplicate-code rule was *read* — at the key level rather than the code level — was decided after the data were seen and is recorded as deviation 16 (Table S5). Because a duplicated code could also be declared *unusable as a whole*, both readings are reported: the primary analysis matches records within a code on sex and year of study, and an alternative analysis discards every code duplicated in either wave (*n* = 68 of the 74 pairs; §3.5).

#### Standard error of measurement

The frozen protocol specified SEM = SD × √(1 – ICC) but not which SD enters it; we used the SD pooled over the two occasions of the paired sample, and report the baseline-only and retest-only versions as a sensitivity check (§3.5), alongside SDC_95_ = 1.96 × √2 × SEM.

### 2.8 Criterion measures

#### General health literacy

The HLS-EU-Q16 (0–16), the criterion for H3, with its scoring and its Chinese adaptation [28] in Supplementary Text S1.

#### Musculoskeletal pain

The Chinese Nordic Musculoskeletal Questionnaire (7-day and 12-month frames; criterion for H5), with its reliability basis and its limitation [29], in Supplementary Text S1.

#### Pain intensity

Three 0–10 numerical rating scales (neck/shoulder, upper back, lower back), averaged [30], in Supplementary Text S1.

### 2.9 Statistical analysis

Hypotheses (registered a priori; H4, H8, and H10 were withdrawn because the BPQ discriminant measure was not administered, and numbering was retained for traceability; Table 2):

**Table 2.** The preregistered hypothesis set with the criterion registered for each hypothesis.

| # | Hypothesis | Criterion |
|---|---|---|
| H1 | **Structural validity — as preregistered: “the three-factor oblique model (COG, AWA, CON) fits better than the one-factor model”** | CFI ≥ .95, RMSEA ≤ .08, SRMR ≤ .08 |
| H2 | Internal consistency: *α* ≥ .70 for each dimension | *α* ≥ .70 |
| H3 | Convergent validity: PHL correlates with general health literacy | *r* ≥ .40 |
| H5 | Criterion-related validity: PHL correlates negatively with pain | Negative association with NRS and NMQ |
| H6 | Incremental validity: PHL predicts pain beyond general health literacy | ΔR<sup>2</sup> > 0, *p* < .05 |
| H7 | Known-groups: sports majors score higher | Sports > non-sports |
| H9 | Test–retest reliability | ICC ≥ .70 over two weeks |

#### A note on H1

The preregistered H1 compared the three-factor oblique model against the one-factor model and designated the three-factor model as the primary model. That comparison was not carried out — AWA did not emerge and the reported primary model is two-factor — so the preregistered H1 is reported as not tested (deviation 10, with deviation 11 for the item-reduction rule, in Table S5).

#### Study size and the precision achieved

No a priori power calculation was performed; the approved protocol instead set minimum recruitment floors — at least 400 questionnaires distributed with *≥* 300 analysable for Wave 1, at least 500 with 350–400 analysable for Wave 2, and 50–100 retest pairs (Ethics approval XAWL-2026005). The number actually distributed was not recorded: the 400 and 500 figures are floors fixed in advance, not denominators. The responses received (1,466; 870; 74 pairs) and the analysable samples (1,231; 781) exceeded every floor. The samples were otherwise fixed by the teaching classes available for administration (§2.2) and the retest subsample by the Wave 2 respondents who consented (§2.7). What each test could detect at 80% power (*α* = .05, two-tailed) — a property of the design rather than of the observed effect — is given in Supplementary Text S1; the observed H5 associations (*r* = *−*.217; *ρ* = *−*.176) and the H7 difference (*d* = .50) lie well above those thresholds, while the H6 increments (.021 and .022) clear theirs by about half again, and are the two results whose detection depends most on the sample being this large.

#### Multiplicity

Only two analyses are multiplicity-corrected — the item-level DIF screen and the S-X2 item-fit test [31] (Benjamini–Hochberg) — and the policy, with what it means for the exploratory analyses, is in Supplementary Text S1.

#### The preregistered summary criterion

The hypothesis set was to be judged supported if at least 75% of the tested hypotheses were supported, the denominator being the hypotheses actually tested. Seven were tested (H1, H2, H3, H5, H6, H7, H9); H4, H8 and H10 were withdrawn (§2.10), so at least 6 of 7 had to be supported.

#### Clustering

Cluster-robust standard errors were required for the CFA models and the invariance tests and are used throughout; the decision rule, the class-level ICC that triggers it (ICC .111, design effect 1.35, §3.6) and the exceptions are in Supplementary Text S1.

#### Criteria for fitness for use

The reliability criterion is ICC(2,1) *≥* .70 over two weeks — the conventional criterion for group-level comparison [23], and the preregistered H9 criterion. Individual-level use is conventionally held to a higher standard: .90 or above is the heuristic usually quoted for scores that inform decisions about individuals [32]. That is a rule of thumb for decision-making about individuals in general rather than a benchmark registered for this construct, so we set no second, preregistered threshold; SDC_95_ is reported so that a reader who applies a stricter standard can apply it. What distinguishes the uses is what each inference requires:

1(a). Group-level, cross-sectional comparison of means requires structural validity, measurement invariance and adequate internal consistency. It does not require the temporal stability that individual use does, because random error is averaged over respondents rather than passed into one score — although the retest variance decomposition (§3.5) shows an occasion-specific component as large as the between-person component, so the variance of the measurement error must be allowed for in powering such comparisons. 1(b). Group-level cross-sectional *association* studies need a higher standard, not a lower one: a correlation involving a score whose reliability is around

.5 is attenuated toward zero, so observed associations are lower bounds on the true value rather than estimates of it. Both sides attenuate — in the same 74 retest pairs the NMQ 7-day frame carried an ICC of .362 and the NRS composite .678 (Table S6) — and which reliability enters the correction is not settled: the readings for H3 span about .45 to .90, and a model-based estimate that avoids the choice, which corrects item-level measurement error only and is therefore the reading that matches a cross-sectional association, puts the latent correlation with general health literacy at .506–.634, the two instruments sharing about a quarter of their variance (three readings and the model in Supplementary Text S1). H3 is therefore reported as evidence of convergence, and we do not claim discriminant validity from this one correlation. 2–4. Any use that requires stability over time additionally requires the criterion above; SDC_95_ = 1.96 × √2 × SEM is reported as an auxiliary quantity and is not independent evidence of individual-level unsuitability (it is equivalent to an ICC below about .87), so the ICC criterion is the primary one. The three items in full are in Supplementary Text S1.

#### Exploratory item response theory analysis

Reported in Supplementary Text S1: it is exploratory, supports the ceiling analysis of §3.2, and carries no hypothesis test.

Because the retest carried the full ancillary battery (§2.10), the HLS-EU-Q16 administered in the same questionnaire serves as an internal comparator for the stability of a self-report score in the same respondents over the same interval (§3.5, Table S6).

### 2.10 Deviations from the preregistered protocol

Twenty-one deviations are reported in full in Table S5. One of them changes the primary model and is therefore stated here; the other six that bear on interpretation — wave structure (deviation 1), the age range (deviation 7), retest questionnaire length (deviation 8), the item-reduction rule that never triggered (deviation 11), the retest rule set (deviation 12) and measurement invariance on a collapsed format without clustering (deviation 17) — are summarised in Table S5 with their consequences.

1. *(deviation 10)* The preregistered primary structural model was three-factor, and it was not supported. AWA did not separate (Wave 1 *α* = .677), so the reported primary model is two-factor rather than three-factor, the preregistered model comparison is not the one reported, the preregistered AWA sensitivity models were not fitted, and three items were excluded although the reduction rule never triggered (deviation 11). The preregistered H1 should be read as not tested and the reported structure as a post hoc finding in a second sample. This is the single most consequential departure.
2. *(deviation 11)* The item-reduction rule never triggered. Removal required both |*λ*| < .40 on all factors and corrected item–total correlation < .30; no item met both. Three items (the pain-discrimination item and the two reverse-keyed items — items 18, 22 and 28 of the administered pool) were nevertheless excluded on construct-level grounds on that internal evidence, before Wave 2. This extends the preregistered rule and is reported as such.
3. *(deviation 17)* Measurement invariance was tested on a collapsed response format and could not be clustered. Categories 1–3 were pooled for both groups, so the invariance models (Table S14) refer to a five-category format; the ordinal models are unclustered (lavaan does not support categorical data with clustered standard errors, and the Mplus job with TYPE = COMPLEX produced no output); the cluster-robust continuous-metric check gave ΔCFI *−*.0037 (metric) and *−*.0096 (scalar).

### 2.11 Ethics

The study was approved by the Ethics Committee of the School of Physical Education, Xi’an University (protocol XAWL-2026005, 18 July 2026). The approval covers the design as conducted: a three-round modified Delphi expert consultation (13 experts from six fields), three rounds of cognitive interviewing (21 students, none of whom took part in either questionnaire wave), two administratively separate questionnaire waves, and a two-week retest whose subsample was identified by a self-generated anonymous pairing code rather than by student identifiers. Student identifiers were used only to build the exclusion list of the cognitive-interview participants and were stored separately from the questionnaire data; the pairing codes are destroyed within one month of the retest. The approval provides that a respondent reporting an age outside the approved 18–25 range is flagged and examined in a sensitivity analysis; nine Wave 2 respondents did so, one of them aged 16, and excluding them left the confirmatory results unchanged (§2.10, deviation 7). All participants provided digital informed consent prior to participation; participation was voluntary and could be withdrawn at any time without consequence. This holds for all three administrations: the retest link reached beyond the Wave 2 subsample that had signalled willingness (§3.5; Table S5, deviation 20), but consent was taken in the same way on the same platform, and every respondent who completed the retest questionnaire had given it. Wave 1 and Wave 2 respondents received a token payment of ¥2 on completion and could enter a lottery (ten prizes of ¥50); the retest carried the same arrangement, which is recorded here because payment can affect response quality. Data were collected anonymously; no directly identifying information was requested in the questionnaire. Teaching-class names, reported for clustering purposes, were recoded to numeric class identifiers before any analysis and are not reported at the class level. Anonymised data and analysis code are available at Figshare (https://doi.org/10.6084/m9.figshare.35479741); the README there records the three questionnaire identifiers (373423419, 373680332, 404341579) alongside the export files.

## 3 Results

### Sample description

Sample flow through the three administrations, with the numbers retained and excluded at each step, is shown in Figure 1.

**Figure 1.**
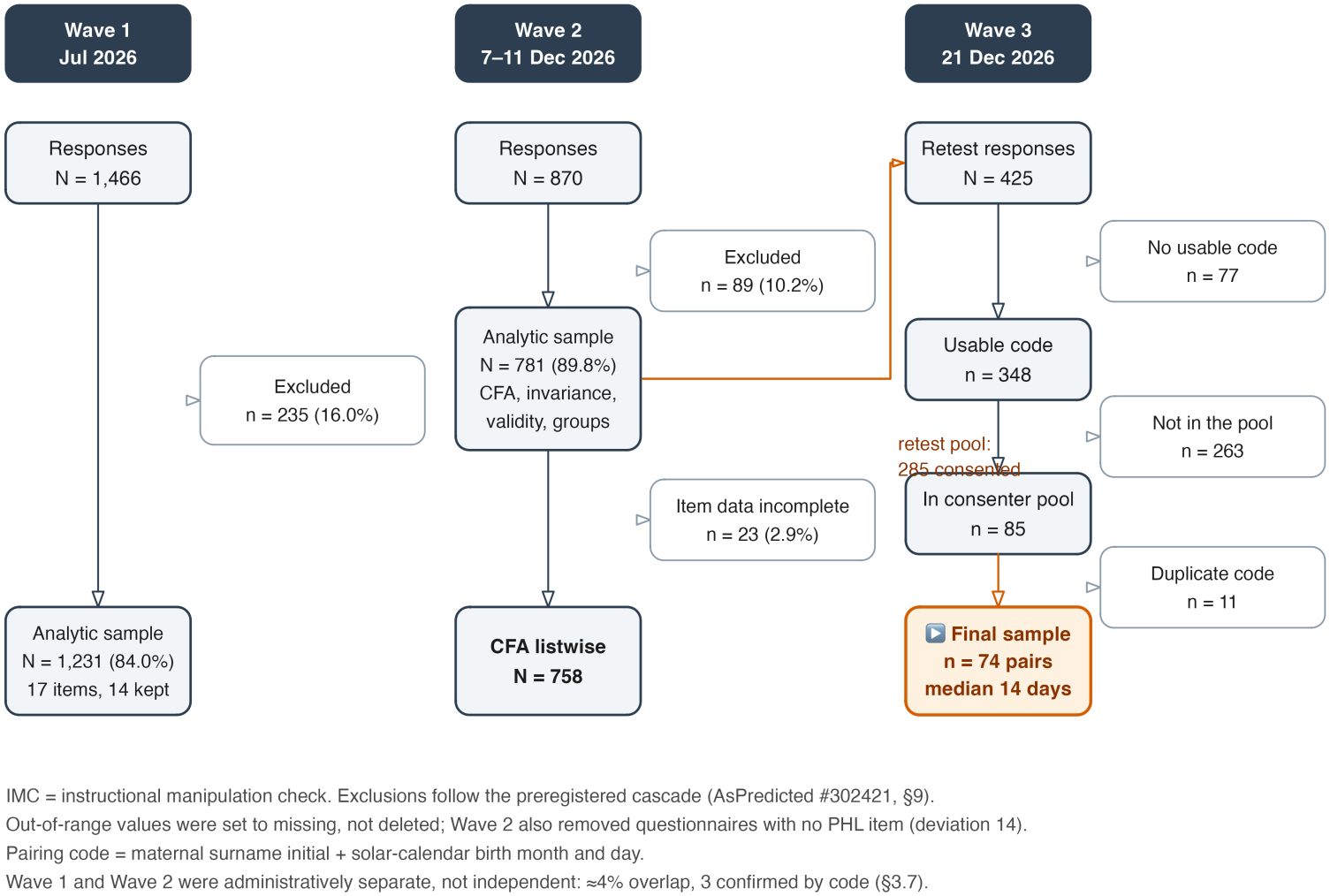
Sample flow diagram for the three administrations of the PHL study. Wave 1 (July 2026) was used for item reduction and exploratory factor analysis; Wave 2 (7–11 December 2026) for confirmatory factor analysis, measurement invariance, criterion validity and known-groups comparison; Wave 3 (21 December 2026) for two-week test–retest reliability (H9). Boxes give the number of questionnaires retained at each step and side boxes the number excluded; the exclusion reasons, in the preregistered order, are listed in §2.5–§2.7 and Table S5. Retention: Wave 1, 1,466 responses *→ N* = 1,231 (84.0%), from which the 14-item, two-factor solution was retained for confirmatory testing (all 17 PHL items were administered in Wave 1); Wave 2, 870 *→ N* = 781 (89.8%) *→ N* = 758 for the CFA after listwise deletion; Wave 3, 425 retest responses *→* **n = 74 matched pairs** (median retest interval 14 days, range 10–14), drawn from the pool of 285 Wave 2 retest consenters, 244 of whom supplied a usable pairing code (233 unique codes; orange arrow). Pairing code = maternal surname initial + solar-calendar birth month and day. IMC = instructional manipulation check. The Wave 1 and Wave 2 samples are administratively separate rather than independent: the overlap lies between about 4% and 27% of Wave 2, and three respondents were confirmed by pairing code (§3.7).

#### Wave 1 (EFA)

*N* = 1,231 of 1,466 responses (84.0% retained). Mean age 20.3 years (*SD* 1.3); 18.8% male; 6.4% sports majors.

#### Wave 2 (CFA)

*N* = 781 of 870 responses (89.8% retained); listwise *N* = 758 for CFA. Mean age 18.8 years (*SD* 1.2) (18.9, *SD* 1.0, if the nine respondents outside 18–25 are excluded); 37.5% male; 24.1% sports majors.

#### Item-level missingness

758 of 781 Wave 2 respondents answered all 14 PHL items, 20 omitted one and 3 omitted two; scores are therefore the mean of the items available (12–14 items for 23 respondents). The HLS-EU-Q16 total requires all 16 items and was available for 676 of 781 (658 within the CFA listwise sample), which is the *n* used for H3.

The two samples differed substantially in cohort composition (age, year of study, sex ratio, sports-major proportion). This is a consequence of the two administrations occurring five months apart and spanning the enrolment of a new first-year cohort; its implications are addressed in §3.7 and in the Discussion.

### 3.1 Structural validity

#### 3.1.1 Wave 1: exploratory factor analysis

The 17-item pool was factor-analysable (KMO = .935; Bartlett *χ*^2^(136) = 12,770.2, *p*< .001). Parallel analysis on the polychoric matrix supported more than two factors for the full 17-item pool, but solutions with *≥* 3 factors were dominated by two reverse-keyed items forming a method factor and by a singleton item (the pain-discrimination item). After excluding these three items on construct-level grounds (see §2.5), parallel analysis of the remaining 14 items clearly supported two factors.

The two-factor solution explained 70.3% of the common variance (40.9% and 29.4%), with a factor correlation of *r* = .72. All primary loadings were *≥* .48 and the pattern was stable (Tucker’s congruence coefficients for the loadings obtained in the two random halves were .999 and .999). Cronbach’s *α* was .884 (8-item cognitive–awareness factor) and .942 (6-item behavioural self-regulation factor), and .938 for the 14-item total. Under the preregistered three-factor structure the awareness dimension itself was internally inconsistent (*α* = .677, below the .70 criterion of H2), which is one of the findings that led to its dissolution (§2.10, deviation 10).

##### The preregistered diagnostic on the “not applicable” option (protocol §8)

One awareness item (“can distinguish exercise soreness from soreness caused by prolonged sitting”) offered a “not applicable” response, and the protocol specified a check of whether it was being used as a satisficing exit: the rate of “not applicable” was to be examined by exercise frequency. It was not (all four strata: 0.0%–1.1%; *n* = 280 / 654 / 205 / 90; 9 respondents in total). The option therefore behaved as designed and did not act as a shortcut; the item was subsequently dropped for construct reasons (it formed a singleton factor, §2.10 deviation 11), not because of this response pattern.

#### 3.1.2 Wave 2: confirmatory factor analysis

The Wave 2 data were also factor-analysable (KMO = .944; Bartlett *χ*^2^(91) = 8,831.4, *p* < .001), and parallel analysis again supported two factors.

The class-level ICC for the PHL-14 total score was .111 (design effect 1.35), exceeding the .05 threshold specified a priori; the primary CFA models therefore used cluster-robust estimation (TYPE = COMPLEX; CLUSTER = teaching class), while the unidimensional comparison, the unclustered two-factor sensitivity model and the bifactor model were estimated in lavaan without clustering (Table 3, rows 3–5; §2.6). Row 2 is the same two-factor model with single-level standard errors estimated in Mplus — the within-program counterpart of row 1.

**Table 3.** Model fit in Wave 2.

| Model | Software | χ<sup>2</sup> | df | CFI | TLI | RMSEA [90% CI] | SRMR |
|---|---|---|---|---|---|---|---|
| 1. Two-factor CFA with cluster-robust SE *(primary)* | Mplus 8.3 (TYPE = COMPLEX) | 1117.3 | 76 | **.936** | .923 | **.134** [.128, .141] | .043 |
| 2. Two-factor CFA, single-level (sensitivity) | Mplus 8.3 | 1261.4 | 76 | .948 | .937 | .143 [.137, .150] | .042 |
| 3. Unidimensional model (unclustered WLSMV) | lavaan | 2035.3 | 77 | .921 | .906 | .183 [.176, .190] | .079 |
| 4. Two-factor model (unclustered WLSMV) | lavaan | 1308.8 | 76 | .950 | .940 | .146 [.139, .153] | .058 |
| 5. Bifactor (general + two orthogonal specifics) | lavaan | 597.1 | 63 | **.978** | .969 | .106 [.098, .114] | .028 |
| 6. ESEM, two geomin-rotated factors, cluster-robust SE | Mplus 8.3 (TYPE = COMPLEX) | 697.4 | 64 | **.961** | .944 | .114 [.107, .122] | .023 |
| 7. Unidimensional model, cluster-robust SE (the DIFFTEST comparator of §3.1.2) | Mplus 8.3 (TYPE = COMPLEX) | 1671.1 | 77 | .902 | .884 | .165 [.158, .172] | .057 |

All statistics are scaled WLSMV statistics. Rows 2 and 4 are the same model (unclustered two-factor CFA) estimated in two programs, not two different models: Mplus and lavaan use different estimators for the χ<sup>2</sup> scaling and different treatment of the polychoric correlations in this design, so their fit indices differ (χ<sup>2</sup> 1261.4 vs 1308.8; SRMR .042 vs .058) and should not be read as two independent replications. Models 3–5 were estimated in lavaan without clustering because a cluster-robust χ<sup>2</sup> is not available there for scaled difference testing across models; the Mplus bifactor model with TYPE = COMPLEX did not identify (§3.1.4). Row 7 is the cluster-robust unidimensional model fitted in Mplus for the DIFFTEST comparison reported in §3.1.2, and is the counterpart of row 3; the two are the same model estimated with and without clustering, so their fit indices (.921/.902; RMSEA .183/.165) should not be read as two independent replications.

The hypothesised two-factor model was significantly better than a unidimensional model (Δ*χ*^2^(1) = 305.31, *p* < 2.2 *×* 10*^−^*^16^; ΔCFI = .029; ΔRMSEA = *−*.037), and the two smaller post hoc samples gave the same picture: the Wave 1 split-half sample (*n* = 593) gave CFI .942, TLI .930, RMSEA .161 and SRMR .066, and Wave 3 CFI .950, TLI .940, RMSEA .188 and SRMR .047 (§3.1.3). That split is a post hoc stratified random halving of the Wave 1 data (1,231 cleaned; seed 20260717): half 1 (*n* = 600) analysed exploratorily and half 2 (*n* = 593) with a confirmatory factor model by WLSMV, the two halves comprising 1,193 of the 1,194 listwise cases of the full-sample EFA. Being random halves of the same Wave 1 data, they check stability within Wave 1, not replication in a new wave; the independent checks are Wave 2 and Wave 3. A cluster-robust counterpart agrees — an Mplus DIFFTEST under TYPE = COMPLEX (WLSMV, cluster = teaching class) gives *χ*^2^ difference = 222.42, df = 1, *p* < .0001, reproducing rows 1 and 7 of Table 3 (§2.10, deviation 17) — but the two difference statistics come from different estimators and are not on a common scale (Supplementary Text S1). However, RMSEA exceeded the a priori criterion of *≤* .08 in both waves, and CFI/TLI fell just short of the .95 criterion when clustering was accounted for (.936/.923). Of the four a priori fit criteria, SRMR met its threshold (.043) while CFI, TLI and RMSEA did not; fit is therefore described as acceptable but marginal, not good, and the category itself is our description, not a registered one. The single-group fit is in any case a mixture fit: Wave 2 combines the two major-type subgroups, which differ on 7 of the 14 items (§3.3), so part of the misfit is the mixing itself.

Standardised loadings in the two-factor model ranged from .675 to .836 for the cognitive–awareness factor and from .837 to .913 for the behavioural self-regulation factor (all *p* < .001); communalities ranged from .456 to .834. The latent factor correlation was .839.

#### 3.1.3 Wave 3: the structure in a third sample

The two-factor model was also estimated in the retest administration, a third sample largely though not entirely distinct from Wave 2 (§3.7): with *n* = 371 respondents with complete PHL-14 data — a sample including respondents from outside the invited retest subsample (Table S5, deviation 20) — the same model (WLSMV, cluster-robust) gave *χ*^2^(76) = 1,077, CFI = .950, TLI = .940, RMSEA = .188, SRMR = .047. The structure was recovered again, again without meeting the absolute-fit criteria: CFI and TLI better than in Wave 2, SRMR slightly worse, RMSEA substantially worse — and RMSEA is *n*-corrected (non-centrality f0 = 2.71 against 1.38), so the higher value reflects misfit rather than the smaller sample. The two administrations were also measurement-invariant (scalar ΔCFI = *−*.0006 across a multi-group model with *n* = 1,129; §3.9). Because the Wave 3 rule set did not apply the screening exclusion, 28 of the 425 retest responses (6.6%) reported a history of spinal surgery or current musculoskeletal rehabilitation and were retained: they enter the Wave 3 confirmatory fit (*n* = 371) and the Wave 2–Wave 3 invariance model (*n* = 1,129) but not the paired analysis (§4.5 limitation 2). Wave 3 should nonetheless be treated as partially independent: it was recruited from Wave 2, and 74 respondents took part in both.

#### 3.1.4 The structure is hierarchical rather than two-dimensional

Both the bifactor model (CFI = .978) and the ESEM (CFI = .961) fitted materially better than the two-factor CFA (Table 4); the bifactor model is not nested with the two-factor CFA, whereas the CFA is nested within the ESEM (df 76 against 64), so a scaled difference test is available there and was not run; the CFI comparison with the bifactor is therefore descriptive rather than a difference test (CFI = .936) — what a model that omits a strong general factor would show. Bifactor indices were computed as defined by Rodriguez, Reise and Haviland [33] and come from the unclustered lavaan solution; Figure 2 plots the two loadings of every item. The identification diagnostics — both Mplus runs that failed to identify, the condition numbers of the parameter covariance matrix, and the two near-zero specific loadings — are in Supplementary Text S2.

**Figure 2.**
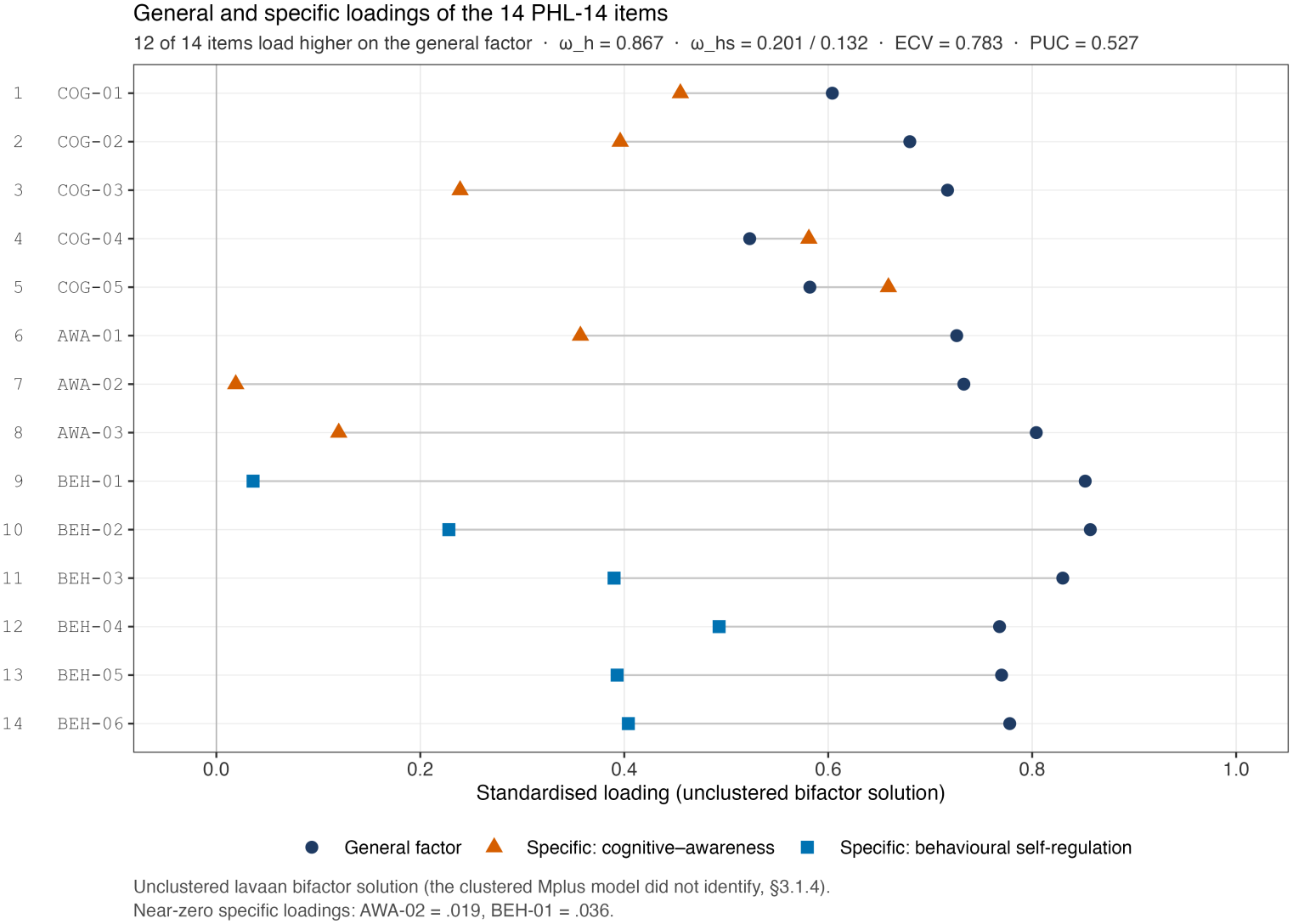
General and specific standardised loadings of the 14 PHL-14 items under the bifactor model (one general factor and two orthogonal specifics). Filled circles are general-factor loadings; triangles and squares are loadings on the item’s own specific factor (vermillion = cognitive–awareness, items 1–8; blue = behavioural self-regulation, items 9–14), each line joining the two loadings of one item. Twelve of the 14 items load higher on the general factor, and two specific loadings are near zero (AWA-02 = .019, BEH-01 = .036); *ω_h_* = .867, *ω_hs_* = .201 and .132, ECV = .783, PUC = .527. Loadings are from the unclustered lavaan solution; the clustered Mplus bifactor model did not identify (§3.1.4; §2.10, deviation 17).

**Table 4.**
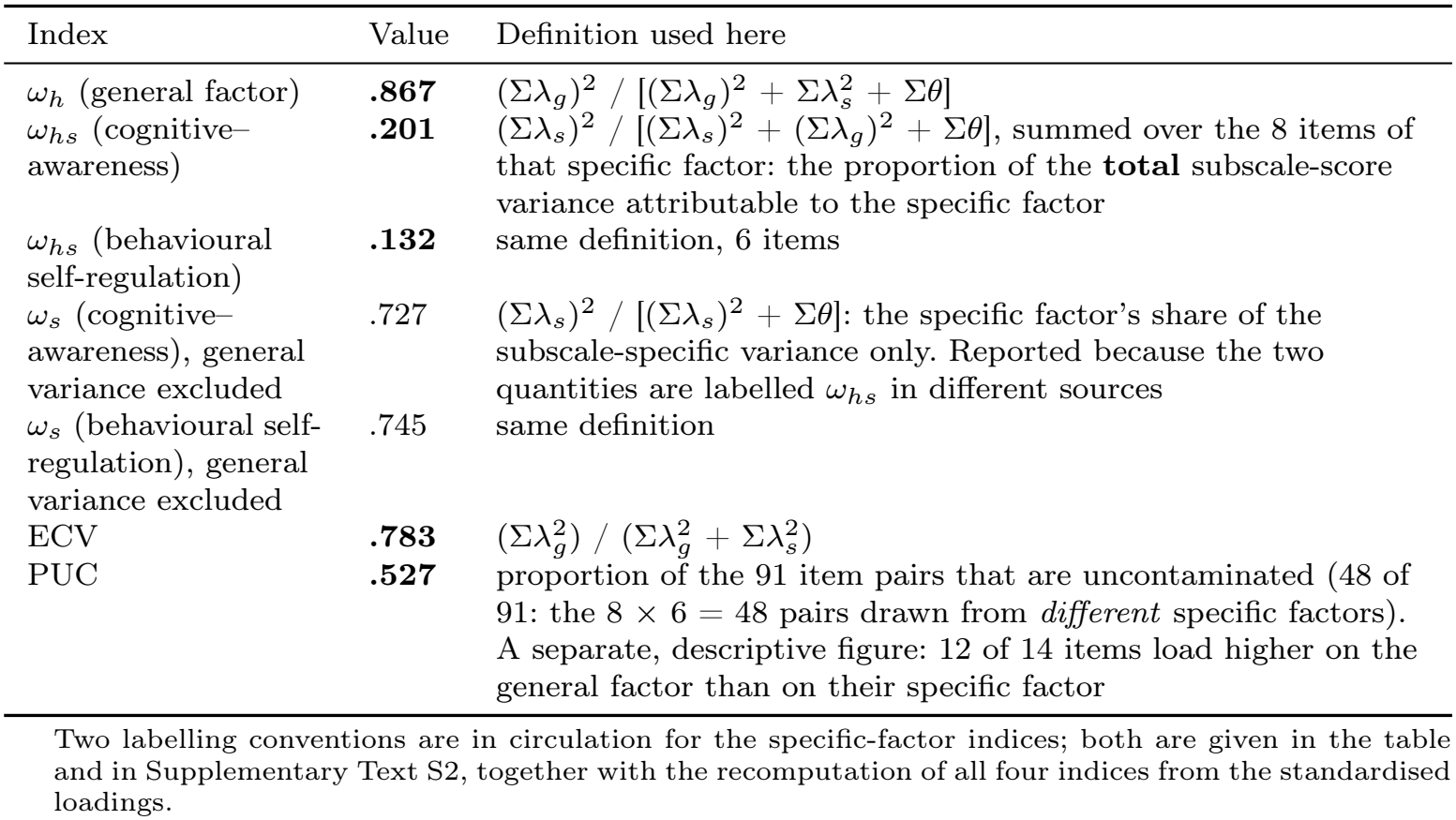
Bifactor indices for the Wave 2 solution, with the definition used for each.

| Index | Value | Definition used here |
|---|---|---|
| *ω<sub>h</sub>* (general factor) | **.867** | (Σ*λ<sub>g</sub>*)<sup>2</sup> / [(Σ*λ<sub>g</sub>*)<sup>2</sup> + Σ*λ<sub>s</sub>*<sup>2</sup> + Σ*θ*] |
| *ω<sub>hs</sub>* (cognitive–awareness) | **.201** | (Σ*λ<sub>s</sub>*)<sup>2</sup> / [(Σ*λ<sub>s</sub>*)<sup>2</sup> + (Σ*λ<sub>g</sub>*)<sup>2</sup> + Σ*θ*], summed over the 8 items of that specific factor: the proportion of the **total** subscale-score variance attributable to the specific factor |
| *ω<sub>hs</sub>* (behavioural self-regulation) | **.132** | same definition, 6 items |
| *ω<sub>s</sub>* (cognitive–awareness), general variance excluded | .727 | (Σ*λ<sub>s</sub>*)<sup>2</sup> / [(Σ*λ<sub>s</sub>*)<sup>2</sup> + Σ*θ*]: the specific factor's share of the subscale-specific variance only. Reported because the two quantities are labelled *ω<sub>hs</sub>* in different sources |
| *ω<sub>s</sub>* (behavioural self-regulation), general variance excluded | .745 | same definition |
| ECV | **.783** | (Σ*λ<sub>g</sub>*<sup>2</sup>) / (Σ*λ<sub>g</sub>*<sup>2</sup> + Σ*λ<sub>s</sub>*<sup>2</sup>) |
| PUC | **.527** | proportion of the 91 item pairs that are uncontaminated (48 of 91: the 8 × 6 = 48 pairs drawn from *different* specific factors). A separate, descriptive figure: 12 of 14 items load higher on the general factor than on their specific factor |

Two labelling conventions are in circulation for the specific-factor indices; both are given in the table and in Supplementary Text S2, together with the recomputation of all four indices from the standardised loadings.

These indices indicate a strong general postural health literacy factor with two weak specific factors, whose contribution to the total score is small (ECV .783; *ω_h_* .867); the specific factors are distinguishable but account for a minority of the variance. The general factor is not separable from acquiescence on these data, because the retained 14 items are all keyed in one direction (limitation 9). The PHL-14 total score is therefore supported as the primary scoring model, with the two factor scores as supplementary indices.

#### 3.1.5 One item’s factor assignment was not stable across waves

In the Wave 1 EFA, the symptom-awareness item (“persistent discomfort for more than two days is a signal that needs attention”) loaded primarily on the cognitive–awareness factor (*λ* = .479). In the Wave 2 EFA it loaded primarily on the behavioural self-regulation factor (*λ* = .535 versus .323). The proprioceptive item (“with my eyes closed I can clearly sense whether my spine is straight”) loaded on the behavioural factor in both waves. The confirmatory model retained the Wave 1 assignment and fitted acceptably, but this instability is reported as a limitation, consistent with the earlier critique that the awareness dimension may lack a stable boundary.

### 3.2 Descriptive statistics, floor and ceiling effects, and reliability

The PHL-14 total score was *M* = 5.52 (*SD* = 0.97; range 1.93–7.00). Every one of the 14 items exceeded the conventional 15% ceiling criterion (17.9%–62.0%; Table S13) — four of the COG items (items 1–5) at or above 48.7% against 23.0–29.3% for the six behavioural items, the extremes being item 7 (17.9%) and item 1 (62.0%); no item exceeded the floor criterion. 9.2% of respondents chose the maximum on all 14 items and 21.1% scored *≥* 6.5 (Figure 3). The Wave 1 pattern was the same (all 14 items over the ceiling threshold; 13.4% answered the maximum throughout), indicating a property of the instrument rather than of a sample.

**Figure 3.**
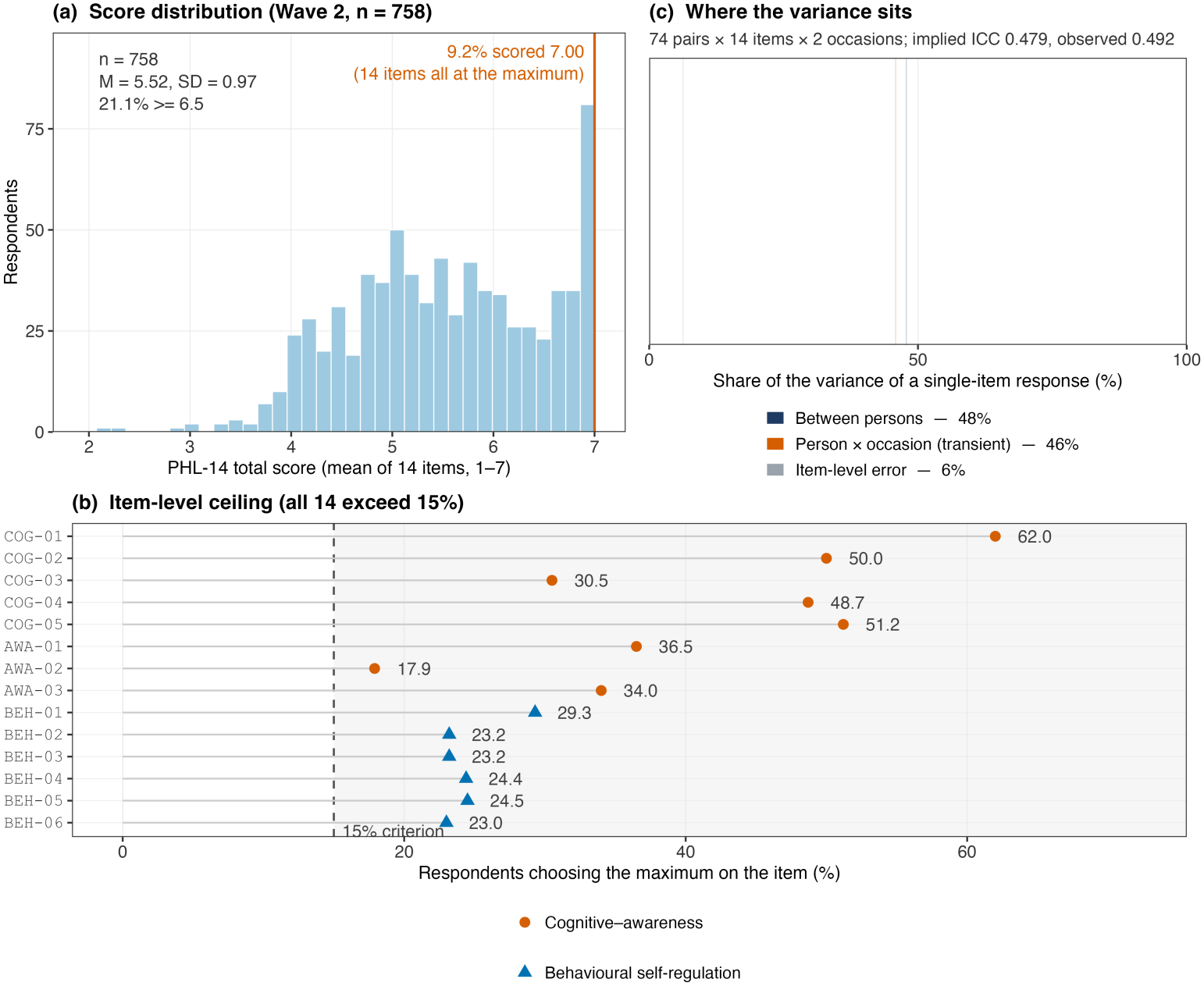
The ceiling and where it leaves the variance (Wave 2; *n* = 758 in panels (a) and (b)). **(a)** Distribution of the PHL-14 total score (mean of the 14 items, 1– 7): *M* = 5.52, *SD* = 0.97, range 1.93–7.00; **9.2% of respondents scored 7.00**, the maximum on all 14 items, and 21.1% scored *≥* 6.5. **(b)** Ceiling percentage of each item (proportion choosing the highest option), one row per item, coloured and shaped by the item’s factor; the dashed line is the conventional 15% criterion, which **all 14 items exceed** (17.9%–62.0%; Table S13), concentrated in the cognitive–awareness content. **(c)** Three-way variance decomposition of a single-item response (person *×* occasion *×* item; 74 matched pairs *×* 14 items *×* 2 occasions; Supplementary Text S3): between-person variance 48%, person *×* occasion (occasion-specific) 46% and item-level error 6%, implying a composite ICC of .479 against the observed .492. The between-person component is the denominator against which reliability is computed, and the ceiling compresses it (§4.2).

Reliability was *α* = .865 (cognitive–awareness), .931 (behavioural self-regulation) and .930 (PHL-14 total); McDonald’s *ω* for the total was .961.

#### Item response theory (exploratory; Supplementary Text S1, Table S2, Figure 4)

A unidimensional graded response model gave peak information 33.1 at *θ* = *−*2.10, conditional reliability *≥* .90 only up to *θ ≈* +1.35, and 4.6% of the information received below the *θ ≥* +1.0 region that held 18.1% of respondents; the model fits the item-pair margins poorly (C2 [34] RMSEA .149; the more fully collapsed M2* [35] has only 7 df), so those figures are an upper bound. Categories 1 and 2 together took 2.5% of responses and category 7 took 34.2%. The item parameters, discriminations and person-fit detail are in Supplementary Text S1.

**Figure 4.**
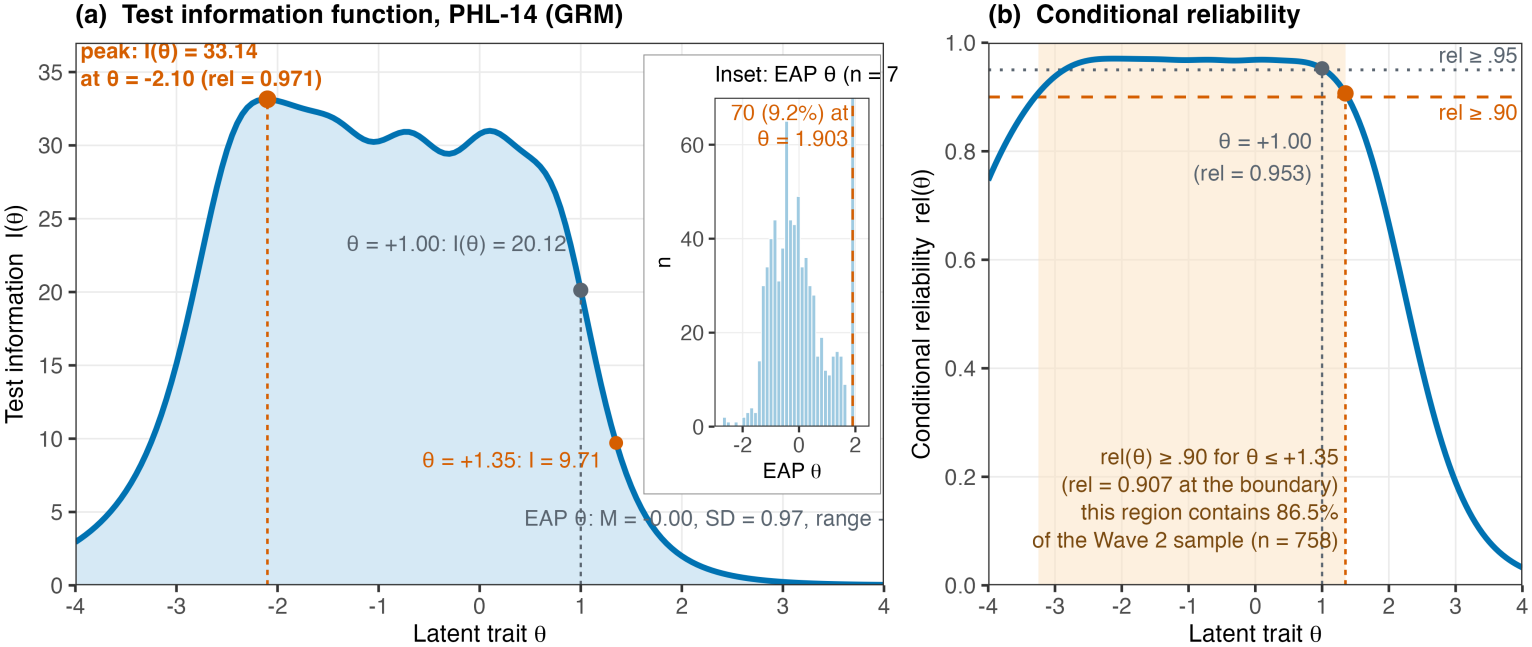
Test information and conditional reliability of the 14-item Postural Health Literacy scale (PHL-14) under a graded response model (GRM), estimated with mirt 1.49 on the Wave 2 sample (*N* = 758; 14 items, 7 response categories, 61 quadrature points). **(a)** Test information function *I* (*θ*) for *θ ∈* [*−*4, +4]. Information peaks at *I* (*θ*) = **33.14 at** *θ* **=** *−***2.10** (conditional reliability .971) and is still **20.12 at** *θ* **= +1.00**. From *θ ≈* +1.35 the function falls steeply (*τ* = +1.35: *I* = 9.71), and precision is lost above *θ ≈* +1.4. **Inset:** empirical distribution of the expected a posteriori trait estimates (EAP *θ̂*, *n* = 758; *M* = 0.00, *SD* = 0.97, range *−*2.65 to 1.90); **70 respondents (9.2%) sit exactly at** *θ̃*, the upper bound reached under the 7-point ceiling of every item. **(b)** Conditional reliability rel(*θ*) = *I* (*θ*) / [1 + *I* (*θ*)], with reference lines at .90 and .95. Reliability is *≥* **.90 over** *θ ∈* [*−***3.25, +1.35]** (rel = .907 at the upper boundary) and *≥* **.95 up to** *θ* **= +1.00** (rel = .953). The shaded band *θ ≤* **+1.35 marks the region in which scores are measured with acceptable precision; it contains 86.5% (656/758) of the Wave 2 respondents**. The remaining 13.5% fall above this cut point.

### 3.3 Measurement invariance and item-level DIF by major type Measurement invariance (Table S14)

Across major type, both the metric (ΔCFI = +.012) and the scalar (ΔCFI = *−*.009) constraint met the a priori non-invariance criterion of ΔCFI *≥ −*.010 [27], so scalar invariance was supported at the total-score level. The verdict is provisional on three counts: the configural baseline itself fitted poorly (CFI = .966 but RMSEA = .128, SRMR = .060), and a ΔCFI criterion is weak evidence when the baseline does not fit; the scaled *χ*^2^ fell from 1088.3 to 778.0 when the metric constraints were added (df +12), so the *χ*^2^ sequence is not monotone across these WLSMV scales and no *χ*^2^ difference test is read from it, while the RMSEA change is ΔRMSEA = *−*.028 at the metric step and +.008 at the scalar step; the models use the five-category collapsed format and are unclustered (§2.10, deviation 17); and *−*.009 sits at the boundary. The cluster-robust continuous-metric check gave ΔCFI = *−*.0037 (metric) and *−*.0096 (scalar), the same verdict. Full detail is in Supplementary Text S1.

#### Item-level differential item functioning (DIF)

Scalar invariance is a model-level criterion and is insensitive to moderate DIF in individual items, so item-level DIF was also screened by ordinal logistic regression, the ordinal extension of the procedure of Swaminathan and Rogers [36], matching on the total score of the remaining 13 items and corrected for multiplicity (Benjamini–Hochberg), in the 757 Wave 2 respondents with complete data. Seven of the 14 items showed uniform DIF by major type (q < .05; items COG-03, COG-04, COG-05, BEH-02, BEH-03, BEH-04, BEH-05), with group coefficients of |b| = 0.39 to 0.82 (odds ratios 0.51 to 2.26); no item showed non-uniform DIF. At an equal total score, sports majors were more likely to endorse some items and less likely to endorse others. Two features qualify the screen — the observed total score as matching variable, which the ceiling of §3.2 renders imperfect, and the non-independent groups of the Wave 2–Wave 3 comparison (Supplementary Text S1).

Does that DIF carry the known-groups difference? A post hoc check says no: dropping all seven DIF items leaves a seven-item total that correlates *r* = .964 with the 14-item total, and the sports–non-sports difference falls only from *d* = .498 to .439 (Supplementary Table S8; detail in Supplementary Text S1). The purified score is a post hoc construction and is not proposed for use.

#### The same sequence run by sex (Supplementary Table S10)

With sex as the grouping variable the same sequence met the a priori criterion (metric ΔCFI = +.010; scalar ΔCFI = *−*.008), subject to the same three caveats. Item-level DIF by sex was present on 5 of 14 items (COG-03, COG-04, BEH-02, BEH-03, BEH-05) with non-uniform DIF on one (BEH-02); five items carry uniform DIF under both groupings, so sex was not a cleaner grouping variable than major type (detail in Supplementary Text S1).

#### The substantive constraint this imposes

Sports and non-sports majors differ, on average, by about half a standard deviation on the PHL-14 (d = 0.50; §3.4). That *mean difference* is interpretable, because scalar invariance was supported at the total-score level only provisionally. It does not follow that the two groups are comparable item by item: on 7 of 14 items they are not. Any group-level comparison using the PHL-14 should therefore be read as a comparison of overall scores, not as a comparison of specific content domains.

### 3.4 Convergent, criterion-related, and incremental validity; known groups

#### Cluster-robust sensitivity

Because the class-level ICC for the total score was .111 the protocol required cluster-robust standard errors (§3.6); where an estimate was not clustered, a clustered counterpart is reported beside it and in Supplementary Text S1.

H3 met the preregistered threshold of *r ≥* .40 only marginally (.408 vs .400; Table 5) and was essentially identical in the two administratively separate samples; with reliability around .5 the observed value is a lower bound on the true association, and the implied true value depends on which reliability enters the correction (.90 / .66 / .45; §2.9). H3 is therefore reported as convergence evidence only, and not as evidence that the PHL-14 is distinct from general health literacy. The model-based estimate of that association — a three-factor ordinal CFA putting the latent correlation between the PHL factors and the HLS-EU-Q16 factor at .506 [.421, .590] and .515 [.431, .599] (§2.9 item 1(b); Supplementary Table S11) — corrects item-level measurement error only and implies a moderate rather than a near-perfect overlap; it sits below the .66 and .90 disattenuations but above the .45 obtained with both instruments’ *α*, which is what distinguishes the two-week ICCs from internal consistency (§3.5). H5 was in the predicted direction with a small effect (*r* = *−*.217 with pain intensity; *ρ* = *−*.176 with pain sites). H6: controlling for general health literacy, the PHL factor scores added a small but significant increment (Δ*R*^2^ *≈* .021, *p* < .01); in the NRS model general health literacy (*β* = *−*.177) and cognitive–awareness (*β* = *−*.133) were significant and behavioural self-regulation was not (*β* = *−*.030). H7: sports majors scored higher on every score (total *d* = .50; cognitive–awareness .33; behavioural .62) — a known-groups difference at the total-score level, which does not by itself establish construct validity. These are observed-score differences and are attenuated like the correlations (§2.9 item 1(b)): measured on the latent variable the gap would be larger, so *d* = .50 is a conservative figure.

**Table 5.** Validity evidence in Wave 2, with Wave 1 values for comparison.

| Hypothesis | Association | Wave 2 | Wave 1 |
|---|---|---|---|
| H3 | PHL-14 ↔ HLS-EU-Q16 | **.408** [.342, .469], *n* = 658 | .407 [.356, .457] |
| H3 | Cognitive–awareness ↔ HLS | .378 [.310, .441] | .402 |
| H3 | Behavioural self-regulation ↔ HLS | .380 [.313, .443] | .352 |
| H5 | PHL-14 ↔ NRS pain intensity | **−.217** [−.284, −.148], *n* = 755 | −.168 |
| H5 | PHL-14 ↔ NMQ 7-day sites (Spearman) | −.176, *n* = 711 | −.189 |

#### Formal test of the cross-wave “reversal”

Contrast tests within each wave show that the two factors were *not* distinguishable from one another in either wave (Wave 1 contrast +0.192, SE 0.139, *p* = .167; Wave 2 contrast *−*0.202, SE 0.205, *p* = .323), and the bootstrap confidence interval for the between-wave difference in that contrast included zero (*−*0.394, 95% CI *−*0.880 to +0.106). The data therefore support no differential claim about which component matters — neither Wave 1’s “knowledge–behaviour gap” nor a Wave 2 “reversal” — while H6 itself is supported in both waves (Δ*R*^2^ *≈* .02, *p* < .01). The estimators, and why the two contrasts are compared by bootstrap, are in Supplementary Text S4.

#### H7 (known groups)

Sports majors scored higher than non-sports majors on all scores (PHL-14 total 5.88 [*SD* 0.97] against 5.40 [0.94], *n* = 182 versus 575; *t* = 5.77, *d* = 0.498; Table S15).

#### Layer 2 (interpretive, not preregistered)

Adding sex, grade, screen time and exercise frequency to a linear model moves the sports–non-sports coefficient from +0.47 to +0.03 points (cluster-robust SE 0.10, *p* = .75, *n* = 756; Supplementary Table S12), so the major-type difference should not be read as an effect of major type; H7 stands as registered because its criterion is the zero-order comparison, and H3 was not adjusted. Men scored higher than women (*d* = .33).

### 3.5 Test–retest reliability (H9)

Test–retest reliability was assessed in a subsample of the Wave 2 cohort. Of 285 Wave 2 respondents who consented to re-testing, 244 supplied a usable anonymous pairing code (233 unique); 425 retest responses were collected — more than the 285 who had consented, so the retest link reached beyond the invited pool (Table S5, deviation 20) — 77 had an unusable code, 263 of the 348 usable Wave-3 codes were absent from the Wave 2 retest-consenter pool, and 11 were lost to unresolvable duplicates, leaving 74 pairs (COSMIN sample-size rating: adequate, doubtful once questionnaire length and administration are considered; 30.3% of the usable Wave 2 codes) at a median interval of 14 days (range 10–14). The paired test–retest analysis is restricted to those 74 pairs. The Wave 3 administration as a whole is not: 371 Wave-3 respondents with complete PHL-14 data supply the single-group confirmatory fit of §3.1.3 and the Wave 2–Wave 3 invariance model (§3.1.3; *n* = 1,129), and that sample, to which the Wave 3 rule set of §2.7 applies with no filter on the Wave 2 willingness item, is therefore not restricted to the invited pool either — every Wave 3 respondent nevertheless gave digital informed consent before proceeding (§2.11) (§4.5).

Pairing was checked post hoc: matched pairs agreed on sex in 93.2% of cases and on year of study in 87.8%, 86.5% on both (Monte-Carlo null 95% range 17.6%–37.8%; chance agreement from the pairs’ own marginals 59.9% and 60.5%).

Absolute agreement was poor and the preregistered criterion (ICC *≥* .70) was not met for any score (Table S16; the same rows with the full measure set are in Table S6). All three point estimates fell between .39 and .55, and the upper limit of all three F-based 95% confidence intervals lay below .70 — these are confidence intervals for ICC(2,1), not a test of ICC = 0, which a sample of this size would reject for any of the three; a percentile bootstrap (B = 2,000) puts the behavioural factor’s upper limit at .71 and the total’s at .67 (Supplementary Text S3). Sample size and case selection move the upper limit far more than the point estimate (Table S4).

The standard error of measurement for the total score was 0.71 points (SDC_95_ = 1.98) against an observed between-person SD of 0.97; both come from these 74 pairs and therefore include whatever pairing error they contain, so they are upper bounds on the instrument’s measurement error. SEM computed with the baseline-only or retest-only SD was 0.69 or 0.74 (SDC_95_ 1.91 / 2.04), so no conclusion depends on that choice (§2.10, deviation 15 in Table S5), and SDC_95_ exceeding the observed SD is not independent evidence of unsuitability (§2.9, item 3).

There was no systematic shift between administrations: the mean difference was *−*0.02 points, *t* (73) = *−*0.13, *p* = .897; Bland–Altman bias was *−*0.02 with 95% limits of agreement from *−*2.00 to +1.97, and there was no proportional bias (*b* = .09, *p* = .530). Figure 5a shows the same 74 pairs. The instability is thus person-specific rather than a uniform drift.

**Figure 5.**
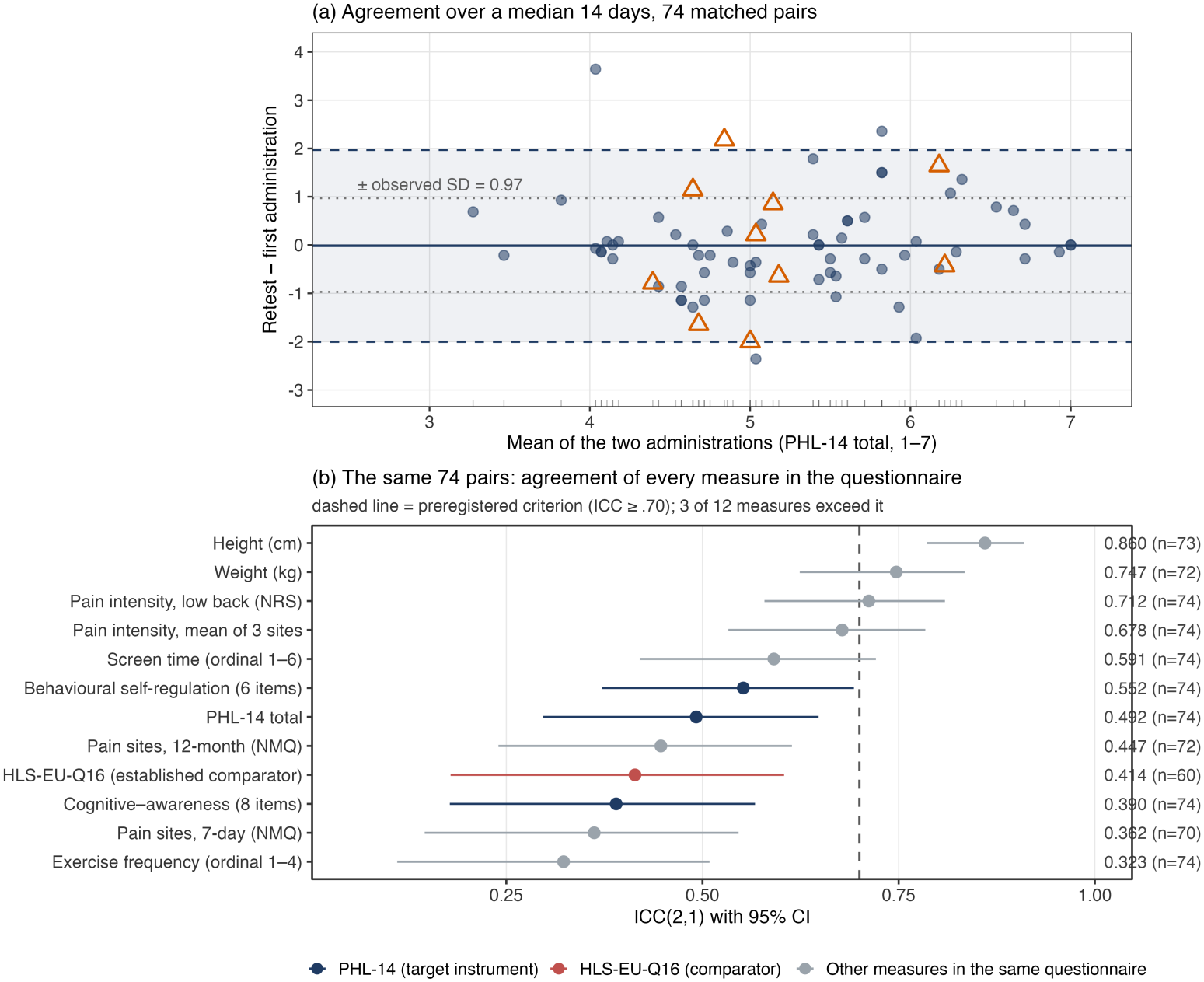
Test–retest agreement of the PHL-14 over a median 14-day interval (*n* = 74 matched pairs). **(a)** Bland–Altman plot of the PHL-14 total score; the horizontal axis is the mean of the two administrations and the vertical axis the retest minus the first administration. The solid line is the mean difference (bias = *−*0.02; *t* (73) = *−*0.13, *p* = .897), the dashed lines are the 95% limits of agreement (*−*2.00 to +1.97) and the shaded band spans them; tick marks along the horizontal axis show the distribution of the 74 pair means. For scale: SDC_95_ = 1.98 points against an observed between-person SD of 0.97, which the dotted lines mark (*±* 1 SD). Open triangles mark the 10 pairs that disagree on sex or year of study, attributes that cannot change in two weeks (§3.5): they are retained in every analysis, not removed, and a mismatch cannot be identified from them. **(b)** ICC(2,1) with 95% confidence interval for every measure administered in the same questionnaire, on the same 74 pairs (the HLS-EU-Q16 row uses the 60 pairs complete at both occasions). Measures are ordered by ICC; the dashed line marks the preregistered criterion (ICC *≥* .70), which 3 of the 12 measures exceed. The PHL-14 total is .492 (95% CI .297–.648). Value labels are printed to the right of each interval.

Degraded responding did not obviously explain the poor agreement, although Wave 3 responding was of lower quality than Wave 2 on some indicators (§3.7). Internal consistency at retest was *α* = .949, *higher* than at first administration in the same individuals (*α* = .923), and item-level ICCs were low across all 14 items rather than concentrated in a few; excluding flagged responses raised the total-score ICC only to .545–.553, and neither subset approaches .70 (item-level ICCs, the direction of item-mean movement, the completion-time check and the quality-flagged subsets are in Supplementary Text S3 and Table S4).

#### Two explanations of the low agreement cannot be separated, and one of them is pairing error

The weak agreement was *not* specific to the PHL-14 (Figure 5b orders all 12 measures): the co-administered HLS-EU-Q16 obtained ICC .414, and on the same 60 pairs the PHL-14 gave .466 (difference *−*.052, CI spanning zero; ICC/*α* .53 vs .47). But that comparison cannot be read as an instrument-independent noise floor, because the HLS-EU-Q16 shares the same pairing codes. More directly, 10 of the 74 pairs (13.5%) disagreed on sex or on year of study, and about one in five on age — none of which can change in two weeks. Those disagreements admit two readings — mis-reporting on one occasion, or *some pairs not being the same person* — and the data cannot choose between them; the second is at least as parsimonious, and the match rate (only 85 of 348 usable Wave-3 codes found a code in the Wave-2 retest-consenter pool) points the same way. If some pairs are mismatched, mismatches attenuate ICC, so .492 is biased downward by that mechanism — though selection of lower scorers into the retest and the longer questionnaire act in directions that cannot be signed, so .492 is not a lower bound overall. How far that mechanism could have depressed the ICC is bounded, and simulated, in Supplementary Text S3: agreement on sex in the 74 pairs was 93.2% against 59.9% expected by chance from these pairs’ own marginals, which caps incidental collisions at *≈*12 of 74 pairs and implies a true reliability of about .59 (range .55–.59); reaching .70 would require about 22 pairs to be unmatched. Two further readings belong to Layer 3 and do not enter the verdict on H9: on the year-of-study definition the same ceiling is 31%, and de-attenuating the interval’s upper limit (.648) at the sex-based ceiling gives .78.

#### Three versions of the retest analysis are therefore reported side by side

All 74 pairs: ICC = .492 (95% CI .297–.648) — the frozen-rule primary analysis; the 68 code-unique pairs .496; the 64 remaining after dropping the 10 discordant pairs .565 (upper limit .711, a post hoc exclusion not adopted). We treat H9 as not supported on the preregistered sample and the magnitude of the instability as unresolved (§4.5, limitation 2); the three versions in full are in Supplementary Text S3.

#### The ceiling is a plausible contributor

Absolute occasion-to-occasion fluctuation was essentially constant across score levels, so scores do not fluctuate *more* at the top; what is depressed is between-person variance (*SD* 0.97) against noise of about one point, and about 88% of the composite’s error variance is occasion-specific movement of the whole self-rating [37] (Figure 3c). The decomposition, its assumptions and the design projection are in Supplementary Text S3 and Table S12.

### 3.6 Clustering and design effects

The class-level ICC was .111 for the PHL-14 total score (design effect 1.35), .061 for the cognitive–awareness score, and .139 for the behavioural self-regulation score. These values were estimated from the 143 classes with at least two respondents (592 of the 758 respondents, mean 4.14 per class), which is the standard one-way-ICC estimator; using all 309 classes gives .137, .097 and .155 (design effects 1.20, 1.14 and 1.22). Either way the .05 threshold for cluster-robust inference specified a priori was exceeded. Cluster-robust standard errors were used for the primary CFA models and the ESEM, and for a supplementary set of H3/H5/H7 and H6 analyses; the primary H3/H5/H7 estimates (Tables 5 and S15), the invariance models (Table S14) and the H6 models in Table 6 were estimated without clustering, as originally run. Both versions are reported and reach the same conclusions (§2.10).

**Table 6.**
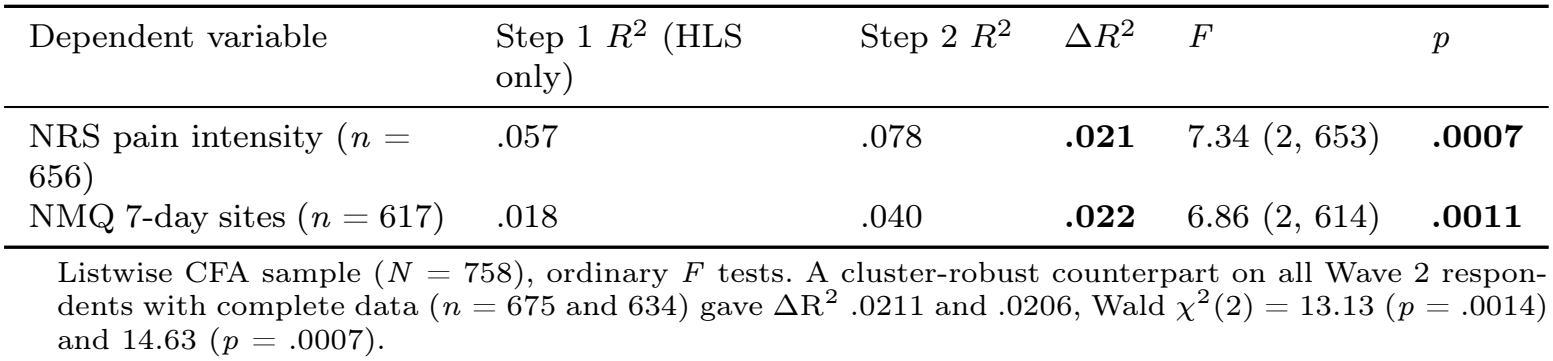
Incremental validity of the two PHL-14 factor scores over general health literacy (H6).

| Dependent variable | Step 1 *R*<sup>2</sup> (HLS only) | Step 2 *R*<sup>2</sup> | Δ*R*<sup>2</sup> | *F* | *p* |
|---|---|---|---|---|---|
| NRS pain intensity (*n* = 656) | .057 | .078 | **.021** | 7.34 (2, 653) | **.0007** |
| NMQ 7-day sites (*n* = 617) | .018 | .040 | **.022** | 6.86 (2, 614) | **.0011** |

Listwise CFA sample (*N* = 758), ordinary *F* tests. A cluster-robust counterpart on all Wave 2 respondents with complete data (*n* = 675 and 634) gave ΔR<sup>2</sup> .0211 and .0206, Wald *χ*<sup>2</sup>(2) = 13.13 (*p* = .0014) and 14.63 (*p* = .0007).

### 3.7 Wave comparability and response quality

Because the two administrations differed in timing and organisation, response-quality indicators were compared across waves (Table S17; the same indicators across three waves are in Table S3). Wave 2 was not of lower response quality than Wave 1 on any indicator (median completion time 4.7 against 3.4 minutes; completed in under two minutes 5.1% against 18.8%). Wave 3 was not of the same quality as Wave 2 — a run of *≥* 8 identical options appeared in 42.0% of responses and a within-person SD < 0.5 in 19.8%, against 26.3% and 8.6% in Wave 2 — which is expected from a much longer questionnaire and is registered as a protocol deviation (§2.10, deviation 8 in Table S5). The full ten-indicator three-wave table and the per-wave detail are in Table S3.

#### The two waves are administratively separate rather than independent

Both collected the same self-generated anonymous pairing code; the code pools share 18 codes, which enumerate 22 same-code pairs, of which three survive agreement on sex, height and weight. Because only 27.6% of Wave 1 and 31.2% of Wave 2 supplied a usable code, the overlap lies between about 4% and 27% of Wave 2 and we report no point estimate: neither of the two checks that might settle it does so, and any overlap runs in one direction only. The derivation — the code pools, the attribute check (10/48), the Wave 1 *∩* Wave 3 collision baseline and the direction of the resulting bias — is in Supplementary Text S4.

### 3.8 Summary of hypothesis tests

The seven tested hypotheses, their results and their verdicts are collected in Table 7. **Count against the preregistered criterion.** Counting the seven tested hypotheses and treating H1 (not tested as registered) as not supported, five of seven met their criterion (H2, H3, H5, H6, H7) — 71% — so the preregistered *≥* 75% summary criterion was not met; counting H1 as supported would give six of seven (86%). Counting H2 on the preregistered three-dimension criterion, on which the awareness dimension was *α* = .677 (§3.1.1), would give four of seven (57%). None of the three counts reaches 75%. One further reading must be stated: §2.9 defines the denominator as the hypotheses actually tested, and H1 was not tested as registered, so read literally the count is five of six (83%) and the criterion would be met; the count used above keeps H1 in the denominator and treats it as not supported, which is the conservative reading and the one we report.

**Table 7.**
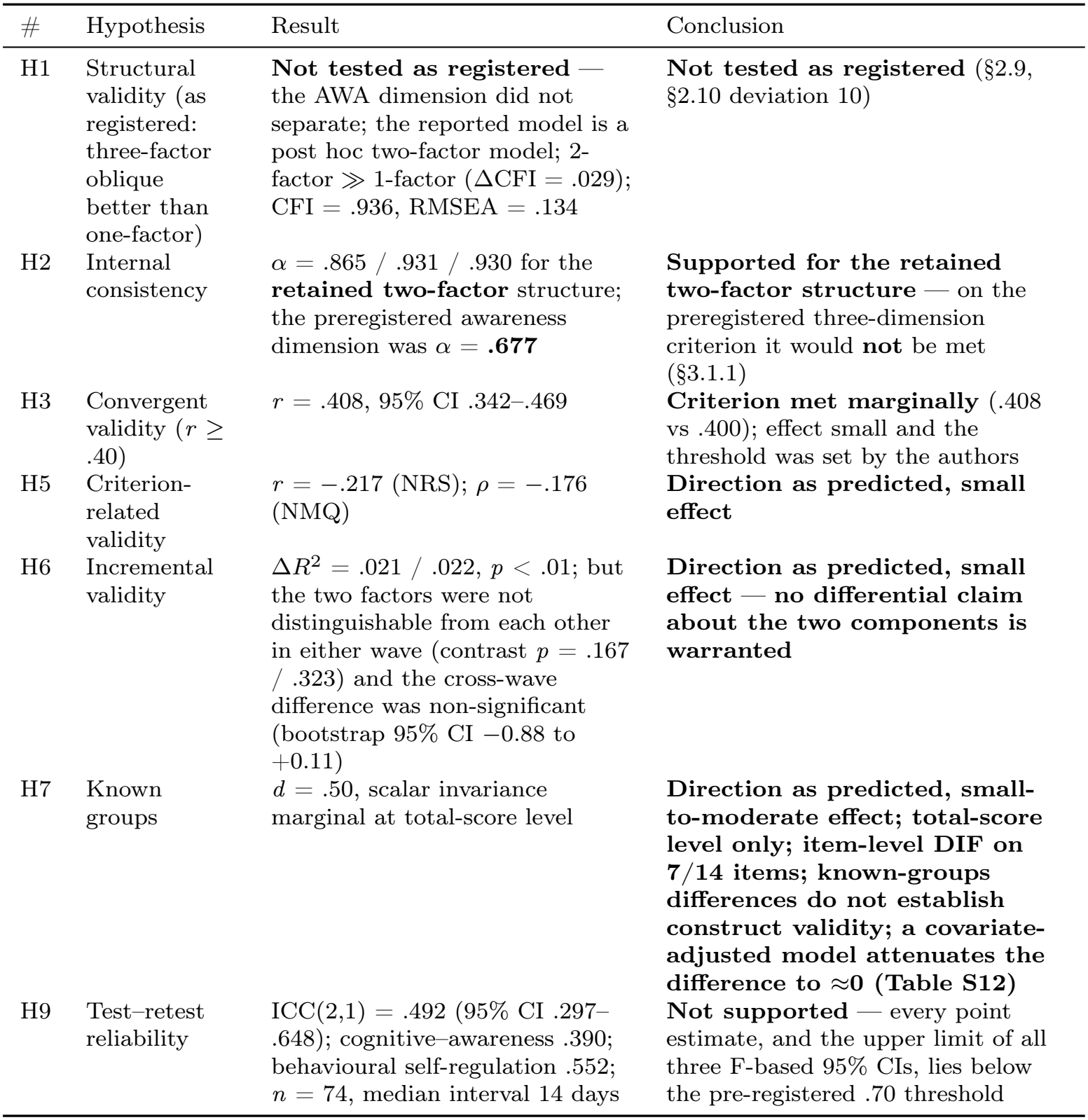
Summary of the seven tested hypotheses, their results and their verdicts.

### 3.9 Analysis provenance

Results are separated into three layers so that the preregistered status of each analysis is unambiguous. Layer 1 contains the preregistered confirmatory tests (H1, H2, H3, H5, H6, H7, H9).

Layer 2 contains interpretive supplements, carried out *after* the results were seen, to determine what a preregistered result means or how far it reaches. These are the co-administered comparator, the ICC/*α* ratio, SDC_95_ against the observed SD, DIF by major type, the known-truth anchors, the invariance and DIF analyses by sex, the latent-correlation model of §2.9 item 1(b), and the covariate-adjusted sensitivity analyses of H5 and H7 (which fix how far the H7 difference reaches).

Layer 3 contains purely exploratory analyses, none carrying the verdict on a pre-registered hypothesis (Table 7 rests on Layer 1): the graded response model, the ceiling mechanism, the three-way variance decomposition and its design projection, the attribute-matching rule and the enlarged retest set, the Wave 2–Wave 3 invariance model, the code-collision calibration, the cross-wave H6 contrast, the three descriptive correlates of §3.4, the by-sex mean comparison, the Wave 2 exploratory factor analysis of §3.1.5, the Wave 1 split-half CFA of §3.1.2 (seed 20260717) and the single-group Wave 3 confirmatory fit of §3.1.3. Supplementary Table S7 lists each analysis with its layer and location; its Layer 3 block has 14 rows, two not enumerated above (DIF-purified total, Table S8; pairing-error bound), while two items enumerated above (the Wave 2 exploratory factor analysis of §3.1.5 and the single-group Wave 3 confirmatory fit of §3.1.3) have no row there.

## 4 Discussion

### 4.1 Principal findings

#### What the study contributes

Its only claim to difference from existing posture instruments is the health-literacy framing, and that claim is about content coverage rather than a tested item-level comparison (§4.3). A scoped gap documented query by query (Supplementary Table S1 — all Supplementary Tables and Texts are in Additional file 1 — so that “no instrument operationalising posture through a health literacy framework” is what a documented search found and not a claim of non-existence); a preregistered, three-administration evaluation in which every hypothesis is reported, including the one that failed; the ceiling quantified on all 14 items; and a bounded negative test–retest result — agreement below the preregistered criterion in every version run, from the frozen 74 pairs (.492, upper .648) to the enlarged 152 pairs (.637, upper .723; Table S4).

#### In one sentence

The PHL-14 is a 14-item, dominantly unidimensional self-report measure whose internal consistency is high and every item of which shows a ceiling, and whose two-week test–retest reliability did not meet the criterion registered for it: it can be used provisionally for group-level cross-sectional comparison of mean total scores, and not for any use that requires scores to be stable over time (§4.4, Table 8). We developed the PHL-14 as a posture-specific, health-literacy–framed instrument — its coverage of the four processes is uneven, and limitation 7 states the counts — built within the access–understand–appraise–apply framework of health literacy and evaluated it in a preregistered, three-administration study. The framework is a content specification, not a structural hypothesis: items were generated deductively within it, and the empirical structure is two factors, not four processes (Supplementary Table S9 maps each item to the process it draws on; that mapping is a post hoc content assignment by the authors, not an expert-rated or empirically tested one). A dominantly unidimensional structure with two weak specifics was recovered in all three administrations (*ω_h_* .867; ECV .783 — not separable from acquiescence on these data, limitation 9), while the two-factor CFA met the a priori absolute-fit criteria on one of four indices (SRMR .043 against CFI .936, TLI .923, RMSEA .134 — Table 3); internal consistency was high (*α* .865–.931). Criterion-related associations were in the predicted direction but small (*r* = *−*.217 with pain intensity; *ρ* = *−*.176 with pain sites) and added about 2% of explained variance beyond general health literacy. Known-groups differences were as expected (sports majors *d* = .50), with scalar invariance supported only provisionally at the total-score level and DIF on 7 of 14 items; the difference itself is largely attributable to sex, grade, screen time and exercise frequency (§3.4, Table S12). Reliability did not meet the preregistered criterion: ICC(2,1) = .492 (95% CI .297–.648), SEM .71, SDC_95_ 1.98 against an observed SD of 0.97, with a ceiling on all 14 items. The preregistered summary criterion (*≥* 75% of the tested hypotheses supported) was not met — five of seven, 71% — or four of seven (57%) if H2 is counted against the preregistered three-dimension criterion — and the preregistered H1 was never tested as registered, because the three-factor primary model did not hold in Wave 1 (§2.10, deviation 10).

**Table 8.** Fitness for use: what the present evidence supports, and what it does not.

| Use | Status | Basis |
|---|---|---|
| Group-level **cross-sectional comparison of means** | **provisional** | structure recovered in three administrations, but the two-factor CFA met the a priori absolute-fit criteria on one of four indices (SRMR .043; CFI .936, TLI .923, RMSEA .134); α high; known groups *d* = .50 (attenuated to ≈0 by sex, grade, screen time and exercise frequency — §3.4, Table S12); scalar invariance at total-score level — but **estimated on the five-category collapsed format, not on the seven-point scale the means are computed from**, and the ΔCFI sequence is not monotone (configural .966 → metric .978 → scalar .969), so the criterion is weak evidence when the baseline fits poorly (§3.3). *Provisional* because the preregistered reliability criterion (ICC ≥ .70) was **not** met and the retest evidence cannot be adjudicated independently of pairing quality (§3.5); inflate the standard error of a mean difference for measurement error (the four conditions in §4.4) |
| Group-level **cross-sectional association** (correlations with other variables) | **provisional, attenuated** | §2.9 item 1(b) sets a **higher**, not a lower, evidentiary demand for this use than for a mean comparison; a score with reliability ≈ .5 attenuates correlations toward zero, so observed associations (H3 .408, H5 −.217) are **lower bounds** on the true association, not estimates of it (§2.9) |
| Group-level comparison **by major type** | **provisional, total score only, collapsed format** | scalar invariance marginal (**−.009**) on a five-category collapsed format; uniform DIF on 7/14 items; the *difference* between majors is largely attributable to sex, grade, screen time and exercise frequency (§3.4, Table S12) |
| Group-level comparison **by sex** | **provisional, total score only, collapsed format** | scalar invariance marginally met (ΔCFI −.008); uniform DIF on 5/14 items (COG-03, COG-04, BEH-02, BEH-03, BEH-05) and non-uniform DIF on 1 |
| Group-level comparison **by any other grouping variable** | **no evidence** | invariance and DIF were tested for major type and sex only |
| Group-level **change monitoring** | **not supported** | the ceiling leaves no room at the top (§3.2); no responsiveness data; no MIC; and the preregistered criterion (ICC ≥ .70) was not met (ICC .49, CI upper .648) |
| Individual assessment / screening | **not supported** | ICC .49 against the .90+ heuristic for individual-level decisions [32]; the group-level criterion of .70 [23] is already unmet |
| Detecting individual change / evaluating interventions | **not supported** | ICC .49; SDC<sub>95</sub> = 1.98 > observed SD 0.97; no responsiveness data |
| Cross-cultural generalisation | not supported | one university, one province; purposive oversampling |
| Respondents with a history of spinal surgery, or currently in rehabilitation | **no evidence in this population** | the two screening items were administered in all three administrations but only Waves 1 and 2 excluded on them (Wave 1: *n* = 59; Wave 2: health screening positive *n* = 31); no respondent in the 74 retest pairs was screening-positive (73 answered “no” to both, one did not answer); the instrument has not been tested in the population whose posture problem is clinically significant |

### 4.2 What the low agreement can and cannot be attributed to

Three observations qualify the negative reliability result, and all three come from the present data.

First, the instability has the signature of transient error rather than careless responding, although limitation 9 notes that an occasion-specific response style would look the same on these data. Internal consistency at retest was *higher* than at first administration (*α* .949 vs .923), item-level ICCs were uniformly low (median .39), item means moved in both directions, and completion time was unrelated to the discrepancy (*r* = *−*.029). The variance decomposition shows the person *×* occasion component (0.459) as large as the between-person component (0.480) against item-level error of 0.063 — the classical signature of transient error [37]: internal consistency indexes the non-transient part of the variance and is silent about the part that moves.

Second, the comparator cannot serve as an independent baseline. The co-administered HLS-EU-Q16 gave ICC .414, and .466 for the PHL-14 on the same 60 pairs (difference *−*.052, CI spanning zero; ICC/*α* .53 vs .47) — but it shares the same pairing codes, so it cannot separate instability of scores from imperfection of pairing (§3.5).

Third, the ceiling compresses the variance that reliability is computed against. Absolute occasion-to-occasion fluctuation was essentially constant across score levels (mean |Δ| 0.73, 0.75 and 0.71 in the low, middle and top thirds) and smallest among those nearest the ceiling (0.58), so the ceiling did not make responses less stable; what it shrinks is the denominator. Noise of about one point on a 7-point scale is unremarkable, but against a between-person SD of 0.97 the same noise yields a low ICC — and transient error of that magnitude, and imperfect pairing, do the same (§3.5). The ceiling statistics themselves and the graded response model on which the information figures rest are in §3.2.

Taken together, these data do not point to poor items or careless respondents; they point to a self-report measure compressed against its upper bound, which can support little individual-level discrimination over two weeks.

### 4.3 Comparison with existing instruments

Posture-related measurement is crowded, but differently aimed, and we distinguish four kinds of existing instrument rather than dismissing them.

#### Instruments with structural evidence, not framed on health literacy

The Postural Awareness Scale and the Postural Habits and Awareness Scale (§1) are the closest existing instruments in content and their psychometric evidence is not weak. The present data give no basis for claiming that the PHL-14 measures posture-related awareness or habits better than they do — its only claim to difference is the health literacy framing — and no head-to-head comparison was undertaken (Limitations). Nor was an item-level comparison possible: the wording of the PAS and the PHAS items was not obtained, so those instruments are classified by what their reports state, and the difference claimed here rests on the content coverage of the framework rather than on tested item wording.

#### Knowledge tests with thinner evidence

Ergonomics and back-care knowledge instruments are usually reported with content validity and test–retest only; the one review that listed 21 cited reports in this area — a count of reports, not of scales with validity evidence — noted that most had none, and evaluated its own instrument in ten students [16].

#### Terminological overlap

The Polish Body Posture Literacy Questionnaire family uses “literacy” for the recognition and naming of postural abnormalities in teachers and parents, evaluated by content validity and test–retest kappa without factor analysis [17–20]; a Persian-language adaptation reported in 2025 is recorded in Supplementary Table S1 rather than cited, because its full text was not obtained. A Chinese posture cognition scale for university students (13 items, *α* = .959, *n* = 372) has also been reported [21]. Neither is a health literacy instrument in the access–understand–appraise–apply sense.

#### Health literacy instruments in adjacent domains

The framework has been operationalised for oral health [3], orthodontics [4], sleep in college students [5] and musculoskeletal problems [6, 7], all of them instruments in an established stage of development (sizes, dimensions and the development status of the MSK-PLq in Supplementary Text S1). The difference from the present instrument is one of stage rather than of framing: both take health literacy as the construct, and what separates them is how far the instrument has been taken. Posture is the domain for which we identified no such instrument — a statement scoped by the search limits noted above; Chinese and Polish posture instruments do exist but are not framed on the health literacy framework [17–22].

One contrast should be stated plainly. The sleep health literacy scale reported a test–retest coefficient of .974 in 77 students over half a month [5]; our .492 was obtained in a much smaller retest with a longer questionnaire and a ceiling, so the comparison is not like-for-like and we do not read it as showing that the present instrument is intrinsically less stable.

### 4.4 Implications for public health practice and research

What follows is summarised in Table 8, which states for each use what the evidence supports and on what basis — what it does not, because the two are usually blurred in instrument-development papers.

#### Who the evidence is for

The user we have in mind is a student-health-service or health-education coordinator deciding whether to add a short posture self-report to a cross-sectional survey of a university cohort — to compare mean scores between subgroups, or to relate them to screen time, sedentary behaviour or musculoskeletal pain. That is the decision the evidence below can inform; giving a student an individual score is not.

#### What the PHL-14 is provisionally usable for

Group-level cross-sectional comparison of mean total scores within a comparable student population (the same sampling frame: undergraduate teaching classes in one university, §2.2), and group-level cross-sectional association with variables such as screen time or pain — provided the ceiling is allowed for, the measurement-error variance is allowed for in powering the comparison, and the item-level DIF documented above is disclosed. No worked example of the licensed use exists in these data: the only contrast with a preregistered criterion, sports versus non-sports majors, was *d* = .50 and fell to *≈*0 once sex, grade, screen time and exercise frequency were allowed for (§3.4, Table S12); the by-sex contrast was *d* = .33; and no minimal important change (MIC) or norm exists against which a group difference could be called meaningful. Subgroup comparisons are interpretable for the total score only, on the five-category collapsed format on which invariance was estimated (ΔCFI *−*.009 major type, *−*.008 sex), and not item by item: item-level DIF is present on 7 of 14 items by major type and 5 of 14 by sex (§3.3). Repeated surveillance (trend monitoring) is not supported, for the reasons under *monitoring change at group level* below.

#### What the PHL-14 is not

It is a health-literacy–framed measure — the label names the framework the items were generated within and does not claim coverage of all four processes (limitation 7) — and not a health-status or health-related-quality-of-life outcome measure: in an outcome study the score would enter as an exposure or a mediator rather than as an endpoint, as the literacy-in-musculoskeletal-problems questionnaire [6], likewise a literacy instrument rather than a quality-of-life one, is evaluated for its measurement properties.

#### Monitoring change at group level is not supported

Repeating the instrument before and after an intervention, or across survey waves, requires the score to be stable when nothing has changed, and the preregistered criterion for that was not met (ICC .492, CI upper .648) — and three further obstacles apply: the ceiling leaves no room at the top, no responsiveness data, and no MIC (§4.5 limitations 3 and 6; Table 8 rows 6 and 8). One cannot assume that group means average the error away: the retest variance decomposition shows an occasion-specific component as large as the between-person component (§3.5).

#### Individual-level use is not supported

It would require reliability of a different order: .90 or above is the heuristic conventionally quoted for scores that inform decisions about individuals [32], and the observed ICC of .49 does not reach even the group-level criterion of .70 [23]. The smallest detectable change was 1.98 points on a 7-point scale, so a pre–post change smaller than that cannot be distinguished from measurement error; no responsiveness data exist. This is a limitation of the present evidence, not a prohibition: any future individual-level use would require new evidence.

#### What “provisional” means in practice

A group mean from the PHL-14 is reportable when four conditions hold, and not otherwise: (i) the comparison is cross-sectional — a cross-sectional group mean does not depend on the temporal stability the retest could not establish (§2.9, item 1); (ii) its standard error is inflated for measurement error: the standard error of a difference between two group means is *SD* · √(2/*n*) per group, inflated by 1/√*ρ*, where *ρ* is the reliability of the score being compared — 1.00 for a perfectly reliable score, *ω* = .961 for a single-occasion internal-consistency reading, the two-week ICC of .492, or the .59 implied by the pairing ceiling (§3.5); we recommend the single-occasion internal-consistency value (*ρ* = .961, the *ω* of §3.2) for cross-sectional comparisons, since the two-week ICC carries the occasion-specific component that a single-occasion score does not have (limitation 9) — so at *n* = 200 per group and 80% power the smallest detectable difference is 0.272, 0.277, 0.387 and 0.354 points on the 1–7 scale respectively, and the choice of *ρ* moves that threshold by about 40%; and (iii) the item-level DIF is disclosed — 7 of 14 items for a comparison by major type, 5 of 14 (non-uniform on BEH-02) by sex; and (iv) the ceiling is allowed for in the interpretation, since a large fraction of respondents sit at or near the maximum. A further restriction, which is a boundary rather than a condition: respondents with a history of spinal surgery or in current musculoskeletal rehabilitation were excluded at screening in Waves 1 and 2 (and, in Wave 3, asked but not excluded), so the score has no evidence in that population and must not be applied to it. One limitation attaches to all of the above: the invariance evidence rests on the five-category collapsed format whereas the means compared are computed on the seven-point total, and the link between the two is a single ΔCFI verdict read off a sequence that is not monotone (configural .966 *→* metric .978 *→* scalar .969), which is weak evidence when the baseline fits poorly (§3.3). We deliberately do not propose qualitative “low/medium/high” stratification: both the ceiling and the DIF affect any such cut, and none has established evidence.

### 4.5 Strengths and limitations

#### Strengths

The study was preregistered before the Wave 1 data export (§2.1) and every preregistered hypothesis — including the one that failed — is reported; structural validity was tested in two administratively separate samples and again in a third; and the reliability analysis has a preregistered primary criterion and an explicit statement of what the design cannot settle.

#### Limitations

1. External validity. One university in one Chinese province; sports majors oversampled but the target missed (6.4% / 24.1% against *≈*40%), so cohort composition differs between waves and prevalence-type estimates are not population prevalence. Cross-cultural validity was not examined.
2. The reliability evidence cannot be adjudicated. The retest rested on 74 pairs (COSMIN [38] sample-size rating *adequate*, *doubtful* once questionnaire length and administration are considered — the sample-size item of [39]), with wide intervals and 10 pairs disagreeing on attributes that cannot change in two weeks; the subsample scored lower (5.24 vs 5.52, *p* = .017) and was more often female, which biases the estimate upward if anything, and the SDs match to two decimals, so the direction can be stated and the size cannot. The retest link reached beyond the invited pool (285 consented, 425 responses, 263 of the 348 usable codes absent from the consenter pool; Table S5, deviation 20), and the 371 Wave-3 respondents behind the unpaired analyses of §3.1.3 are not restricted to consenters; the co-administered HLS-EU-Q16 was similarly unstable (ICC .414) but shares the pairing codes. The small sample reflects where the pairing information was lost — only 244 of the 781 Wave 2 respondents had agreed to re-contact with a usable code — not how strictly pairs were screened: the attribute rule of Table S4 holds 89% precision against the 74 confirmed pairs but recovers only 47% of them, and applied to the 425 Wave 3 records it yields 82 further pairs, of which 78 use no Wave 3 record already in the primary analysis (the other 4 do) and 5 share a Wave 2 record used in it, giving a combined 74 + 78 = 152 pairs at ICC .637 (95% CI .532–.723) — a point estimate still below .70 whose interval no longer excludes it. We did not adopt the expansion; the frozen 74-pair analysis remains primary. The Wave 3 rule set did not apply the health-screening exclusion of Waves 1–2: the two items were administered in all three administrations but only Waves 1 and 2 excluded on them, and no respondent in the 74 pairs was screening-positive (73 answered “no” to both, one did not answer) — a statement about the 74 Wave 2-selected pairs only, since 28 of the 425 Wave 3 responses (6.6%) were screening-positive and were retained in the Wave 3 analyses (§3.1.3). A platform-issued one-time identifier would remove this bottleneck in a future retest, at the cost of anonymity and a re-consent (§2.11).
3. Ceiling effects on all 14 items (up to 62%), with categories 1–2 taking 2.5% of responses — a property of the instrument that a larger sample cannot remedy. The ceiling is not evenly spread: it is concentrated at the top of the cognitive–awareness factor — four of the five COG items (items 1–5) reach 48.7–62.0% against 23.0– 29.3% for the six behavioural items (Table S13). Conditional reliability reached .90 only up to *θ ≈* +1.35, and the *θ ≥* +1.0 region (18.1% of respondents) drew 4.6% of the information delivered; the graded response model fits the item-pair margins poorly (C2 RMSEA .149), so those figures are an upper bound. The ceiling is a plausible contributor to the low retest agreement, not a demonstrated cause.
4. Absolute model fit fell short of the a priori criteria rather than only at their margin: of the four criteria set in advance, only SRMR met its threshold in Wave 2 (.043) against CFI .936, TLI .923 and RMSEA .134 (Table 3, row 1). The Wave 1 post hoc split-half sample gave the same picture (CFI .942, TLI .930, RMSEA .161, SRMR .066, *n* = 593), and Wave 3 gave CFI .950, TLI .940, RMSEA .188 (§3.1.3). Part of the excess RMSEA is model misspecification rather than instrument failure — the bifactor (CFI .978) and ESEM (CFI .961) solutions fitted materially better, which is what a model that omits a strong general factor would show (§3.1.4) — and the Wave 3 model shows worse absolute misfit rather than a sample-size artefact: RMSEA is *n*-corrected (f0 = 2.71 against 1.38 in Wave 2). The specific factors account for a small share of subscale variance (*ω_hs_* .201 / .132): the two-factor solution describes a dominantly unidimensional instrument, and it is not evidence for two usable subscales.
5. Structural evidence was partly post hoc — the preregistered primary model was three-factor, AWA did not separate, and three items were excluded although the reduction rule never triggered (§2.10, deviations 10 and 11 in Table S5).
6. Validity evidence is thin — incremental validity small (ΔR^2^ *≈* 2%) and unstable across waves; no gold-standard criterion; the Chinese NMQ rests on a 1-week retest in nurses; no head-to-head comparison against the PAS or PHAS; no responsiveness data, no MIC, no clinical sample; and the known-groups difference is largely attributable to sex, grade, screen time and exercise frequency rather than to major type (§3.4, Table S12).
7. The health-literacy framework is a content specification, and its coverage is uneven. The four processes guided item generation, but only 1 of the 14 items draws on *access* (seeking professional guidance) and 1 on *understand* (spinal curvature); 4 draw on *appraise*, 5 on *apply*, and 3 fall outside the four processes altogether — one belief item and two proprioceptive-awareness items (Supplementary Table S9). The digital postural health literacy module, designed to carry access to and appraisal of online information, was not administered. The empirical structure is two factors, not four processes, and the four processes were not measured as separate dimensions. The label therefore names the framework the items were generated within, and the instrument is described as health-literacy–framed rather than as measuring all four processes.
8. The gap claim rests on a scoping search, not a systematic review. One reviewer ran it, without dual screening, quality appraisal or a registered protocol; of the 126 queries logged in Table S1, about fifty record a hit count only and their records were never screened. Nor is a per-database absence informative here: the closest prior family — four Polish reports of a “Body Posture Literacy Questionnaire” and a Persian-language adaptation — is thinly indexed, so that the databases we searched each missed at least one of its reports. The claim in this paper is therefore about what a documented search found; it is not a claim that no such instrument exists.
9. Acquiescence cannot be separated from trait variance. The two reverse-keyed items were removed on construct-level grounds (§2.5), leaving 14 items in a single agreement direction, and with no reverse-keyed item a general tendency to endorse cannot be distinguished from a general trait on these data: a response style would raise *α* and *ω_h_* as readily as a trait would, and the person *×* occasion component of §3.5 is as consistent with occasion-specific response style as with transient trait error. The design projection that three to four administrations would reach .70 therefore holds only if the occasion-specific component carries no response-style variance. We do not claim that the general factor is a trait factor.
10. The intended user was not involved. The instrument was developed with 13 Delphi experts and 21 student interviewees; no student-health-service or health-education coordinator — the reader §4.4 writes the paper for — took part in item generation, in the cognitive interviews or in any appraisal of usability, so the fitness-for-use table (Table 8) states what the evidence supports, but its usability for that user rests on inference rather than on a tested property.

Further limitations are documented at the locations given rather than repeated here: provisional measurement invariance and item-level DIF (§3.3, Table S14); clustering only partly respected (§3.6); incomplete content-validity evidence, with interview records being interviewer-prepared summaries rather than verbatim transcripts (§2.3– §2.4); administrative non-independence of the waves, with the overlap bounded at 4–27% of Wave 2 (§3.7); and implementation details, including the Wave 1 field window running from Saturday 18 to Monday 20 July and nine Wave 2 respondents outside the approved age range who were retained and flagged (§2.1, §2.10 deviation 7, Table S5).

## 5 Conclusions

Its dominantly unidimensional two-factor structure was recovered in three administrations, although the two-factor CFA met the a priori absolute-fit criteria on one of four indices; internal consistency is high; and it shows small but significant associations with musculoskeletal pain and expected differences between majors, although that difference is largely explained by sex, grade, screen time and exercise frequency (§3.4, Table S12). Two-week test–retest reliability did not meet the preregistered criterion (ICC .492, 95% CI .297–.648; the frozen-rule upper limit lies below .70, while in post hoc subsets and in the enlarged set of 152 pairs the upper limits reach or cross .70 and the point estimates remain at .545–.637). As set out in §3.5, pairing error cannot be separated from instrument instability on these data, and how far it could have depressed the observed value is bounded rather than assumed. The preregistered summary criterion was not met either: five of the seven tested hypotheses were supported (71%) against a 75% threshold, four of seven if H2 is counted on the registered three-dimension criterion (§3.8).

The PHL-14 is therefore, provisionally, usable only for group-level cross-sectional comparisons of mean total scores. Even there, the standard error must allow for the measurement-error variance, because the score does not meet the preregistered reliability criterion (ICC *≥* .70); correlational uses are additionally attenuated, so observed associations are lower bounds. Any use that depends on scores being stable over time is not supported. Two steps are most likely to change that verdict, and neither is expected to reach .70 on its own: attenuating the ceiling by adding items of higher difficulty at the upper end of the range (four of the 14 items are at or below average difficulty for reaching the maximum, and categories 1–2 take 2.5% of responses, §3.2), and retesting the instrument — restricted to the instrument itself, against a stable identifier — rather than the 54-item battery (Supplementary Text S3 gives the projection).

## Data Availability

All data produced in the present study are available in a public repository.
The anonymised dataset, the Wave 1 and Wave 2 questionnaires, the coding table, the analysis scripts (R and Mplus), and a README mapping each reported analysis to the script and output file that produced it are available on Figshare: https://doi.org/10.6084/m9.figshare.35479741
The complete search logs behind Supplementary Table S1 (every query as run, its hit count, and the records exported for screening) and the Supplementary Tables S1-S17 with Supplementary Texts S1-S4 are contained in the supplementary material accompanying this preprint, and are also available from the corresponding author on request.
The preregistered protocol is available at AsPredicted (#302421).
One analysis script, the enlarged-retest-set check (verify_enlarged_set.py), requires the teaching-class identifier, which is not deposited because it would re-identify classes; its output is reported in Supplementary Table S4.

## Declarations

## Ethics approval and consent to participate

The study was approved by the Ethics Committee of the School of Physical Education, Xi’an University (protocol code **XAWL-2026005**, 18 July 2026), which covers the design as conducted: the three-round expert consultation, the three rounds of cognitive interviewing, the two administratively separate questionnaire waves and the two-week retest described here. All participants in all three administrations — including the retest, whose link reached beyond the Wave 2 subsample that had signalled willingness (§3.5) — read an online participant-information preamble and provided digital informed consent before taking part; participation was voluntary and could be withdrawn at any time without consequence. Data were collected anonymously: no directly identifying information was requested, and teaching-class names collected for clustering purposes were recoded to numeric class identifiers before any analysis and are not reported at the class level.

## Consent for publication

Not applicable. This manuscript reports no individual person’s data; all data are anonymised and no identifying images or case descriptions are included.

## Availability of data and materials

The anonymised dataset and the analysis scripts that produce the analyses reported in this article are available at Figshare: https://doi.org/10.6084/m9.figshare.35479741. The preregistered protocol is available at AsPredicted (#302421). The Wave 1 and Wave 2 questionnaires, the coding table, the analysis scripts (R and Mplus) and a README mapping each reported analysis to the script and output file that produced it are included in the Figshare deposit. The complete search logs behind Supplementary Table S1 — every query as run, its hit count, and the records exported for screening — are available from the corresponding author on request. One script, the enlarged-retest-set check (verify_enlarged_set.py), needs the teaching-class identifier, which is not deposited because it would re-identify classes; its output is in Supplementary Table S4.

## Authors’ contributions

Roles are reported using the CRediT taxonomy. KD: Conceptualization, Methodology, Data curation, Formal analysis, Software, Visualization, Writing—original draft, Writing—review and editing. ZL: Writing—original draft, Writing—review and editing. Both authors critically revised the manuscript for important intellectual content, read and approved the final manuscript, and agree to be accountable for all aspects of the work.

## Acknowledgements

The authors would like to acknowledge the support of the Sports and Health Digitalization Research Team. The authors thank the 13 Delphi experts and the 21 students who took part in the cognitive interviews, and the students of Xi’an University who completed the questionnaires.

## Generative AI use declaration

During the preparation of this work the authors used a large language model–based assistant for language editing and to check terminology and citation formatting. All conceptual content, analysis, argumentation, citations, and scientific claims are the authors’ own; no generative AI tool was used to generate research data or to conduct the analysis. The authors reviewed and verified all output and take full responsibility for the content of the publication.

## Reporting standard

The measurement properties are reported against the COSMIN Risk of Bias checklist [39], applied to a single study within the framework of the COSMIN guideline for systematic reviews of patient-reported outcome measures [38] — the standalone format for a single study being the COSMIN Study Design checklist, which carries the same criteria; the rating categories (very good / adequate / doubtful / inadequate) are used in §3.5 and §4.5; the criterion for good model fit and the reliability criterion were specified a priori (§2.6, §2.9) and are reported against the observed values without post hoc adjustment. Study selection and reporting also follow the STROBE statement for cross-sectional studies; **no CONSORT extension applies, because this is not a trial.** The search in Supplementary Table S1 is drawn up in the reporting style of **PRISMA-S**; that is a layout convention for documenting a search, not a claim that the search is a systematic review (§4.5). Completed copies of the two reporting checklists are **Additional file 2** (STROBE, cross-sectional variant, every item located by page and section) and **Additional file 3** (COSMIN Risk of Bias mapping worksheet [39], each box mapped with the appraisal the evidence supports).

## Abbreviations

AWA: awareness (postural awareness/sensitivity) dimension of the hypothesised three-factor model
BEH: behavioural self-regulation item code (BEH-01. . . BEH-06)
CFA: confirmatory factor analysis
CFI: comparative fit index
CI: confidence interval
CITC: corrected item–total correlation
COG: cognition dimension
CON: behavioural self-regulation (control) dimension
COSMIN: COnsensus-based Standards for the selection of health Measurement INstruments
CVR: content validity ratio
DIF: differential item functioning
ECV: explained common variance
EFA: exploratory factor analysis
ESEM: exploratory structural equation model
GRM: (Samejima) graded response model
HLS-EU / HLS-EU-Q16: European Health Literacy Survey matrix (four processes *×* three domains); Q16 = its 16-item short form
HRQoL: health-related quality of life
ICC: intraclass correlation coefficient
IMC: instructional manipulation check
IRT: item response theory
MSK: musculoskeletal
NMQ: Nordic Musculoskeletal Questionnaire
NRS: numerical rating scale
PAS: Postural Awareness Scale
PHAS: Postural Habits and Awareness Scale
PHL / PHL-14: Postural Health Literacy (scale); PHL-14 = the 14-item final form
PUC: percentage of uncontaminated correlations
RMSEA: root mean square error of approximation
SD: standard deviation
SDC_95_: smallest detectable change at the 95% level
SE: standard error
SEM: standard error of measurement
SRMR: standardised root mean square residual
TLI: Tucker–Lewis index
WLSMV: weighted least squares mean- and variance-adjusted estimator

## Supplementary information

**Additional file 1.** Supplementary Tables S1–S17 and Supplementary Texts S1–S4.

**Additional file 2.** STROBE checklist (cross-sectional studies): every item located by page and section.

**Additional file 3.** COSMIN Risk of Bias mapping worksheet: each box mapped to the manuscript, with the appraisal it supports.

**Supplementary Tables.** Table S1. Scoping search (PRISMA-S style). Table S2. Graded response model item parameters and fit. Table S3. Response-quality indicators across Waves 1–3. Table S4. H9 sensitivity analyses. Table S5. Twenty-one preregistered-protocol deviations. Table S6. Test–retest agreement of every measure carried in the retest administration (74 pairs), including the categorical measures (§S6a) and the known-truth anchors (§S6b). Table S7. Analysis provenance by layer. Table S8. DIF-purified total score check (post hoc). **Table S9.** The 14 items as administered, with scoring. **Table S10.** Measurement invariance and DIF by sex. **Table S11.** The latent-correlation model behind §2.9 item 1(b). **Table S12.** Covariate-adjusted H5 and H7 (Layer 2) and the design projection (Layer 3). **Table S13.** Item-level descriptive statistics and ceiling percentages. **Table S14.** Measurement invariance across major type. **Table S15.** Known-groups comparison (H7). **Table S16.** Test–retest agreement over a median 14-day interval: a three-row extract of Table S6. **Table S17.** Response-quality indicators in Waves 1–2: the two-wave extract of Table S3.

**Supplementary Texts.** Text S1. IRT analysis of the ceiling and invariance by major type. Text S2. Recomputation of the bifactor indices. Text S3. Retest detail moved from the main text. Text S4. Wave comparability and response quality.

