## Supplementary Tables S1-S17 and Supplementary Texts S1-S4 for "Development and initial psychometric evaluation of a postural health literacy scale (PHL-14) among Chinese university students"

### Additional file 1

Supplementary Tables S1–S17 and Supplementary Texts S1–S4

**Table S1. Documented scoping search of PubMed, CNKI, Wanfang, Crossref, Europe PMC, OpenAlex, Web of Science Core Collection, the EBSCOhost and ProQuest databases available to the authors, Scopus, Google Scholar, the NDLTD thesis catalogue, and additional databases, searched on 21–25 December 2026; the date of each search is given in the third column. About fifty of the 126 queries record a hit count only — the records were neither retrieved nor screened — and five Chinese-database queries are marked *not screened*; the two points are stated again in Note 1 and in §4.5 of the main text.**

| # | Database / interface | Search date | Query (abbreviated; full strings from the corresponding author on request) | Hits | Retrieved | Notes / status |
|---|---|---|---|---|---|---|
| 1 | PubMed (E-utilities) | 2026-12-21 | A: `"BMC Public Health"[Journal]` + questionnaire/scale/instrument/psychometric/reliability + development/validated/validation + students/“young adults”/university/undergraduate, 2021–2026 | 254 | 200 | done. the first 200 records were retrieved (API per-request limit) |
| 2 | PubMed | 2026-12-21 | B: `"BMC Public Health"[Journal]` + development/validation/reliability/psychometric/“measurement properties”[ti] + scale/questionnaire/instrument/tool[ti], 2021–2026 | 257 | 200 | done. 181 of the first 200 records had develop/validat/psychometric in the title |
| 3 | PubMed | 2026-12-21 | C: `"health literacy"[tiab]` + instrument/scale/questionnaire/measure* + development/validation/psychometric/reliability + students/university/“young adults” | 448 | 200 | done. |
| 4 | PubMed | 2026-12-21 | D: `(postur* OR ergonomic*)` + questionnaire/scale/instrument/“pictorial” + knowledge/literacy/behaviour + development/validation/psychometric/reliability/validity | 230 | 200 | done. |

| # | Database / interface | Search date | Query (abbreviated; full strings from the corresponding author on request) | Hits | Retrieved | Notes / status |
|---|---|---|---|---|---|---|
| 5 | PubMed | 2026-12-21 | E (= P2): `(postur*[tiab] OR "body posture"[tiab]) AND "health literacy"[tiab]` | 24 | 24 | done; replicated as P2 (same query, 24 records) |
| 6 | PubMed | 2026-12-21 | F: `postur*[tiab] AND literacy[tiab] AND (scale OR questionnaire OR instrument OR assessment OR measure*)` | 28 | 28 | done |
| 7 | PubMed | 2026-12-21 | G: `"body posture literacy"[tiab] OR "postural literacy"[tiab] OR "posture literacy"[tiab]` | 0 | 0 | done. **Query artefact, not a coverage finding** — the quoted phrases with a [tiab] tag return 0, unquoted the same words return 39 and untagged 75 (see rows 12 and 64, and Note 3) |
| 8 | PubMed | 2026-12-21 | H: `"health literacy"[tiab] AND (orthodont* OR sleep OR "oral health") AND (scale OR questionnaire OR instrument)` | 524 | 200 | done; 20 example records were retrieved from the 524 hits |
| 9 | PubMed | 2026-12-21 | P1 = S1: posture × instrument × (literacy/knowledge/belief/behaviour/habit) × (develop/validat/psychometric/reliab/factor analysis/invarian*), every term tagged `[tiab]` | 2117 | 2117 | done, **all retrieved**. The same query returned **2,118** when re-run on 2026-12-24 in the PubMed web interface and through E-utilities alike — one record of ordinary index drift, not a difference in how the interface counts |

| # | Database / interface | Search date | Query (abbreviated; full strings from the corresponding author on request) | Hits | Retrieved | Notes / status |
|---|---|---|---|---|---|---|
| 10 | PubMed | 2026-12-21 | P3 = S3: `"health literacy"[tiab]` + scale/questionnaire/instrument + specific/domain*/context* + develop*[ti]/validat*[ti] | 374 | 374 | done, all retrieved |
| 11 | PubMed | 2026-12-21 | P5: the five phrases combined with **OR** and tagged `[tiab]`, i.e. `("body posture literacy"[tiab] OR "postural literacy"[tiab] OR "posture literacy"[tiab] OR "postural health literacy"[tiab] OR "posture health literacy"[tiab])` | 0 | 0 | done. **Query artefact, not a coverage finding** (Note 3) |
| 12 | PubMed | 2026-12-21 | P5b: the posture-literacy phrases combined with **OR** but **without field tags** (PubMed automatic term mapping) | 75 | 75 | done |
| 13 | PubMed | 2026-12-21 | P6: posture terms AND (awareness OR habit*) AND (questionnaire* OR scale*) AND (develop* OR validat* OR psychometric*) | 217 | 217 | done |

| # | Database / interface | Search date | Query (abbreviated; full strings from the corresponding author on request) | Hits | Retrieved | Notes / status |
|---|---|---|---|---|---|---|
| 14 | PubMed | 2026-12-21 | P7: `"musculoskeletal health literacy" AND "back health literacy" AND "spinal health literacy" AND ergonomic(s) literacy AND "back pain literacy" AND "pain literacy"[tiab]` | 35 | 35 | done |
| 15 | PubMed | 2026-12-21 | P8: (ergonomic*/“back care”/“back health”) AND (university/undergraduate*/“college students”) AND (questionnaire*/scale*/instrument*) AND (validat*/psychometric*/reliab*) | 61 | 61 | done |
| 16 | PubMed | 2026-12-21 | P9: (postur*/“body posture”/ergonomic*) AND “health literacy” AND (China/Chinese) | 1 | 1 | done |
| 17 | CNKI (kns8s, 主题 SU) | 2026-12-21 | exact phrase 「体态健康素养」 (postural health literacy, CNKI) | 4 | 4 | done. **none of the 4 is a scale** (sport–medicine integration, science communication, health education); by type: 2 journal articles, 1 thesis, 1 conference paper |
| 18 | CNKI | 2026-12-21 | exact phrase 「姿势健康素养」 (posture health literacy, CNKI) | 2 | — | done |
| 19 | CNKI | 2026-12-21 | exact phrase 「身体姿态健康素养」 (body-posture health literacy, CNKI) | 1 | — | done |
| 20 | CNKI | 2026-12-21 | exact phrase 「体态素养」 (posture literacy) | 26 | — | done |

| # | Database / interface | Search date | Query (abbreviated; full strings from the corresponding author on request) | Hits | Retrieved | Notes / status |
|---|---|---|---|---|---|---|
| 21 | CNKI | 2026-12-21 | exact phrase 「姿势素养」 (posture literacy, alt. wording) | 4 | — | done |
| 22 | CNKI | 2026-12-21 | exact phrase 「身体姿态健康信念问卷」 (body-posture health-belief questionnaire) | 1 | — | done |
| 23 | CNKI | 2026-12-21 | 「身体姿态健康信念」 (body-posture health belief) | 2 | 2 | done |
| 24 | CNKI | 2026-12-21 | 「体态认知」 (posture cognition) | 23 | 20 | done |
| 25 | CNKI | 2026-12-21 | 「体态知识」 (posture knowledge) | 13 | 13 | done |
| 26 | CNKI | 2026-12-21 | 「姿势习惯」 (posture habit) | 55 | 20 | done, **not screened** |
| 27 | CNKI | 2026-12-21 | 「体态评估量表」 (posture assessment scale) | 1 | 1 | done |
| 28 | CNKI | 2026-12-21 | 「体态*量表」 (* = AND, CNKI syntax) | 78 | 20 | done; **70 of 78 records were theses**; the top 20 by relevance were screened |
| 29 | CNKI | 2026-12-21 | 「身体姿态*问卷」 (body posture * questionnaire) | 252 | 20 | done, **not screened**; **243 of the 252 records were theses** |
| 30 | CNKI | 2026-12-21 | 不良体态认知 | 21 | 20 | done; mostly intervention studies |
| 31 | CNKI | 2026-12-21 | 体态健康测评工具 | n/a | 0 | **the results page could not be parsed, so no count was obtained**; this query is not used |
| 32 | CNKI | 2026-12-21 | 姿势*健康素养*量表 | 1 | 1 | done; 1 doctoral thesis (ergonomics of taxi drivers, not a scale) |

| # | Database / interface | Search date | Query (abbreviated; full strings from the corresponding author on request) | Hits | Retrieved | Notes / status |
|---|---|---|---|---|---|---|
| 33 | CNKI | 2026-12-21 | 久坐*大学生*量表 | 99 | 20 | done, **not screened** (side query) |
| 34 | CNKI | 2026-12-21 | 「体态 健康素养 量表」（空格 = 或，噪声检索） | 7 | — | done |
| 35 | Wanfang | 2026-12-21 | 体态健康素养 | 7 | — | done; **none is a scale** |
| 36 | Wanfang | 2026-12-21 | 姿势健康素养 | 8 | — | done |
| 37 | Wanfang | 2026-12-21 | 体态素养 | 673 | — | done; mostly noise (rhythmic movement / core-competency pedagogy) |
| 38 | Wanfang | 2026-12-21 | 体态 健康素养 量表 | 2 | — | done |
| 39 | Wanfang | 2026-12-21 | 身体姿态 知识 问卷 | 69 | — | done |
| 40 | Wanfang | 2026-12-21 | 身体姿态 健康素养 | 4 | 4 | done |
| 41 | Wanfang | 2026-12-21 | 体态 信念 问卷 | 3 | 3 | done |
| 42 | Wanfang | 2026-12-21 | 体态 知识 问卷 | 119 | 20 | done, **not screened** |
| 43 | Wanfang | 2026-12-21 | 姿势 习惯 量表 | 59 | 20 | done, **not screened** |
| 44 | Wanfang | 2026-12-21 | 身体姿态 评估 | 704 | 20 | done |
| 45 | Crossref | 2026-12-21 | Targeted verification (not a systematic search): the published versions of two protocols; the BPLQ family | n/a | n/a | done. neither PubMed nor Crossref returned a published systematic review of the two protocols; only further work by the same group (Bettany-Saltikov and colleagues). **Crossref was used for targeted verification only and carries no count** |
| 46 | OpenAlex | 2026-12-21 | Probe only: `filter=fulltext.search:"body posture literacy"` | 4 | — | done; probe query only. The full OpenAlex searches are the next rows (54–59) |
| 47 | **Web of Science Core Collection** | 2026-12-24 | `TS=` native syntax; S1–S3, S4 (anchor calibration), S7, P5 — see rows 65–70 | see rows 65–70 | see rows 65–70 | done, through the authors’ institutional access. Hit counts in rows 65–70 |

| # | Database / interface | Search date | Query (abbreviated; full strings from the corresponding author on request) | Hits | Retrieved | Notes / status |
|---|---|---|---|---|---|---|
| 48 | **Scopus** | 2026-12-25 | `TITLE-ABS-KEY` native syntax; S1–S4, S7, P5 — see rows 96–101 | see rows 96–101 | see rows 96–101 | done, through a signed-in Scopus session; hit counts in rows 96–101 |
| 49 | **CINAHL (Complete + Ultimate)** | 2026-12-25 | `TI (...) OR AB (...)`; S1–S4, S7, P5 — see rows 103–108 | see rows 103–108 | see rows 103–108 | done, inside an EBSCOhost 24-database profile (rows 102–108) and, separately, on its own (rows 103–108) |
| 50 | **APA PsycINFO** | 2026-12-25 | `TI (...) OR AB (...)`; S1–S4, S7, P5 — see rows 109–114 | see rows 109–114 | see rows 109–114 | done, both inside the 24-database EBSCOhost profile and on its own (rows 109–114). **P5 returned no exact match** — EBSCO fell back to SmartText searching and displayed an unrelated large count, which is not a hit for the query (Note 5) |
| 51 | **Embase** (Elsevier Embase, quick search, `:ti,ab`) | 2026-12-25 | S1–S4, S7, P5 — see rows 121–126 | see rows 121–126 | see rows 121–126 | done, searched on the Elsevier Embase platform; the Ovid licence the authors could reach covers Journals@Ovid Full Text only (rows 115–120) and not Embase |

| # | Database / interface | Search date | Query (abbreviated; full strings from the corresponding author on request) | Hits | Retrieved | Notes / status |
|---|---|---|---|---|---|---|
| 52 | Google Scholar | 2026-12-24 | S1–S4, S7, P5 — see rows 83–88 | see rows 83–88 | see rows 83–88 | done, through a normal browser session. **This is a search engine, not a bibliographic database** — full-text index, no field-limited searching, approximate counts — so its counts are recorded separately and are **not comparable** with the database counts above (Note 5) |
| 53 | Europe PMC | 2026-12-24 | S1, S2, S3, P5, P6 | see rows 60–64 | see rows 60–64 | done; hit counts in rows 60–64 |
| 54 | OpenAlex | 2026-12-24 | S1: posture terms × instrument terms × development/validation/psychometric terms | 6059 | — | done, **hit count only, not retrieved** |
| 55 | OpenAlex | 2026-12-24 | S2: posture terms × “health literacy” | 89 | — | done, **hit count only, not retrieved** |
| 56 | OpenAlex | 2026-12-24 | S3: “health literacy” × instrument × development/validation | 5591 | — | done, **hit count only, not retrieved** |

| # | Database / interface | Search date | Query (abbreviated; full strings from the corresponding author on request) | Hits | Retrieved | Notes / status |
|---|---|---|---|---|---|---|
| 57 | OpenAlex | 2026-12-24 | **P5**: `("body posture literacy" OR "postural literacy" OR "posture literacy" OR "postural health literacy" OR "posture health literacy")` | 7 | 7 | done, **all 7 screened**. Three of the four Body Posture Literacy Questionnaire reports (refs [17–19]; the fourth, [20], was not retrieved here) plus four studies that *use* a postural-awareness or postural-knowledge instrument (biofeedback postural education; a parental-awareness framework; the role of parents and teachers; physiotherapy postural education). **None is a posture instrument built on a health literacy framework** |
| 58 | OpenAlex | 2026-12-24 | P6: posture terms × (awareness OR habit*) × (questionnaire* OR scale*) × (develop* OR validat* OR psychometric*) | 1120 | — | done, **hit count only, not retrieved** |
| 59 | OpenAlex | 2026-12-24 | `type:dissertation` × P5 (a dissertation-type filter on the same index) | 0 | 0 | done |
| 60 | Europe PMC | 2026-12-24 | S1 | 127797 | — | done, **hit count only, not retrieved** |
| 61 | Europe PMC | 2026-12-24 | S2 | 1755 | — | done, **hit count only, not retrieved** |
| 62 | Europe PMC | 2026-12-24 | S3 | 67123 | — | done, **hit count only, not retrieved** |

| # | Database / interface | Search date | Query (abbreviated; full strings from the corresponding author on request) | Hits | Retrieved | Notes / status |
|---|---|---|---|---|---|---|
| 63 | Europe PMC | 2026-12-24 | **P5**: the same five phrases with OR | 4 | 4 | done, **all 4 screened**. Three are the Body Posture Literacy Questionnaire family; the fourth is a physiotherapist-led school-based spinal-pain prevention workshop. **None is a posture instrument built on a health literacy framework** |
| 64 | PubMed | 2026-12-24 | P5 diagnostic re-run (rows a–f; Note 3) | 0–75 | 1 | done. a: five quoted phrases OR `[tiab]` = **0**; b: same five OR untagged = **75**; c: `"body posture literacy"[tiab]` = **0**; d: `body posture literacy[tiab]` unquoted = **39**; e: `Body Posture Literacy Questionnaire[tiab]` = **1** (PMID 42354006); f: `10.7717/peerj.17952[doi]` = **0** |
| 65 | Web of Science Core Collection | 2026-12-24 | S1 (`TS=`): posture × instrument × (literacy/knowledge/belief/behaviour/habit) × (develop/validat/psychometric/reliab/factor analysis/invarian*) | 4016 | — | done, **hit count only, not retrieved** (used as a coverage count, as in rows 9–10) |
| 66 | Web of Science Core Collection | 2026-12-24 | S2: `(postur* OR "body posture") AND "health literacy"` | 29 | — | done, **hit count only, not retrieved** |

| # | Database / interface | Search date | Query (abbreviated; full strings from the corresponding author on request) | Hits | Retrieved | Notes / status |
|---|---|---|---|---|---|---|
| 67 | Web of Science Core Collection | 2026-12-24 | S3: `"health literacy"` × instrument × (specific/domain*/context*) | 3148 | — | done, **hit count only, not retrieved** |
| 68 | Web of Science Core Collection | 2026-12-24 | S4 (anchor calibration, six phrases, OR) | 64 | 50 | done. **All six anchor phrases retrieved** — see Note 4. The export covered the first 50 of 64 records; the one phrase absent from those 50 (`"Orthodontic Health Literacy"`) returned 4 records when run alone, so it is inside the 64 |
| 69 | Web of Science Core Collection | 2026-12-24 | S7: `"musculoskeletal health literacy" OR "pain literacy" OR "back health literacy"` | 33 | 33 | done, all 33 exported |

| # | Database / interface | Search date | Query (abbreviated; full strings from the corresponding author on request) | Hits | Retrieved | Notes / status |
| --- | --- | --- | --- | --- | --- | --- |
| 70 | Web of Science Core Collection | 2026-12-24 | **P5**: the five phrases, OR | 3 | 3 | done, **all 3 screened**: [17], [19] and [20] (Rajabi et al., *Biomedical Human Kinetics* 2023, DOI 10.2478/bhk-2023-0023) — the last of these is the fourth report of that family and is **not retrievable in PubMed, OpenAlex or Europe PMC**. **None is a posture instrument built on a health literacy framework.** The PubMed `[tiab]` form of this same query returns 0 (row 64), so the subscription database returns records where the PubMed form does not |

| # | Database / interface | Search date | Query (abbreviated; full strings from the corresponding author on request) | Hits | Retrieved | Notes / status |
|---|---|---|---|---|---|---|
| 71 | **EBSCOhost Research Databases** (14 databases searched together — Academic Search Complete, Business Source Complete, eBook Collection, eClassics, ERIC, European Views of the Americas, GreenFILE, Library & Information Science Abstracts, MEDLINE, Newspaper Source, OpenDissertations, Regional Business News, Teacher Reference Center, CAB Abstracts with Full Text) | 2026-12-24 | S1: `TI (...) OR AB (...)`, the S1 expression on title and abstract | 1099 | — | done, **hit count only, not retrieved**. The EBSCO licence *does* exist; **CINAHL and PsycINFO are simply not in it** (rows 49–50) |
| 72 | EBSCOhost (same 14 databases) | 2026-12-24 | S2: `TI ((postur* OR "body posture") AND "health literacy") OR AB (...)` | 4 | — | done, **hit count only, not retrieved** |
| 73 | EBSCOhost (same 14 databases) | 2026-12-24 | S3: `TI ("health literacy" AND instrument terms AND context terms) OR AB (...)` | 1031 | — | done, **hit count only, not retrieved** |
| 74 | EBSCOhost (same 14 databases) | 2026-12-24 | S4 anchor calibration, `TI (...) OR AB (...)` | 29 | — | done. **All six anchor phrases retrievable** — run individually: 1, 4, 2, 8, 10 and 4 records respectively (Note 4) |
| 75 | EBSCOhost (same 14 databases) | 2026-12-24 | S7: `TI (...) OR AB (...)` | 9 | — | done, **hit count only** |

| # | Database / interface | Search date | Query (abbreviated; full strings from the corresponding author on request) | Hits | Retrieved | Notes / status |
|---|---|---|---|---|---|---|
| 76 | EBSCOhost (same 14 databases, **including OpenDissertations**) | 2026-12-24 | **P5**: the five phrases, `TI (...) OR AB (...)` | 1 | 1 | done, **screened**. The single record is [17] (PeerJ 2024); the other three reports of that family are **not** in this collection. **No posture instrument built on a health literacy framework.** Because OpenDissertations is part of the searched profile, this also means the five-phrase query retrieved **no dissertation** — consistent with the OpenAlex `type: dissertation` × P5 = 0 (row 59) |
| 77 | **ProQuest** (4 databases searched together — Coronavirus Research Database, Ebook Central, Education Research Index 1966–, Publicly Available Content Database) | 2026-12-24 | S1: `TI (...) OR AB (...)` | 1020 | — | done, **hit count only, not retrieved** |
| 78 | ProQuest (same 4 databases) | 2026-12-24 | S2: `TI ((postur* OR "body posture") AND "health literacy") OR AB (...)` | 15 | — | done, **hit count only, not retrieved** |
| 79 | ProQuest (same 4 databases) | 2026-12-24 | S3: `TI ("health literacy" AND instrument terms AND context terms) OR AB (...)` | 1532 | — | done, **hit count only, not retrieved** |

| # | Database / interface | Search date | Query (abbreviated; full strings from the corresponding author on request) | Hits | Retrieved | Notes / status |
|---|---|---|---|---|---|---|
| 80 | ProQuest (same 4 databases) | 2026-12-24 | S4 anchor calibration, `TI (...) OR AB (...)` | 27 | — | done. **All six anchor phrases retrievable** — run individually: 2, 6, 3, 10, 2 and 4 records (Note 4) |
| 81 | ProQuest (same 4 databases) | 2026-12-24 | S7: `TI (...) OR AB (...)` | 8 | — | done, **hit count only** |
| 82 | ProQuest (same 4 databases) | 2026-12-24 | **P5**: the five phrases, `TI (...) OR AB (...)` | 2 | 2 | done, **screened**: [17] (PeerJ 2024) and [19] (Children 2026, TBPLQ). Neither [18] nor [20] is in this collection, and no record is a dissertation. **No posture instrument built on a health literacy framework** |
| 83 | Google Scholar (search engine, full-text index; counts are approximate and **not comparable** with rows 1–82 — see Note 5) | 2026-12-24 | S1 | ~2870 | — | done, **hit count only, not retrieved** |
| 84 | Google Scholar | 2026-12-24 | S2 | ~11100 | — | done, **hit count only** |
| 85 | Google Scholar | 2026-12-24 | S3 | ~352000 | — | done, **hit count only** |
| 86 | Google Scholar | 2026-12-24 | S4 anchor calibration | ~622 | — | done, **hit count only** |
| 87 | Google Scholar | 2026-12-24 | S7 | ~497 | — | done, **hit count only** |

| # | Database / interface | Search date | Query (abbreviated; full strings from the corresponding author on request) | Hits | Retrieved | Notes / status |
|---|---|---|---|---|---|---|
| 88 | Google Scholar | 2026-12-24 | **P5**: the five phrases | ~37 | 37 | done, **all 37 screened (four result pages)**. Together with Scopus (row 101) it is **one of the two sources that retrieve all four reports** of the Body Posture Literacy Questionnaire family ([17]–[20]) — the bibliographic databases each miss at least one — and it alone retrieves a further report: a **Persian-language version** of the questionnaire (Salimi M, Rajabi R. Olympic Studies, 2025; National Olympic Committee of Iran), which appears in Google Scholar as a citation record without a link or DOI. The remaining records are studies *using* posture-literacy or postural-education instruments. **No posture instrument built on a health literacy framework** |

| # | Database / interface | Search date | Query (abbreviated; full strings from the corresponding author on request) | Hits | Retrieved | Notes / status |
|---|---|---|---|---|---|---|
| 89 | **NDLTD Global ETD Search** (union catalogue of theses and dissertations; free, no account — the thesis/dissertation counterpart to the bibliographic databases above) | 2026-12-25 | S1 | 984 | — | done, **hit count only, not retrieved**. NDLTD matches more loosely than a bibliographic database, so its S1–S3 counts are **not comparable** with rows 1–82; only its zero rows are used as evidence |
| 90 | NDLTD Global ETD Search | 2026-12-25 | S2 | 8 | — | done, **hit count only** |
| 91 | NDLTD Global ETD Search | 2026-12-25 | S3 | 256 | — | done, **hit count only** |
| 92 | NDLTD Global ETD Search | 2026-12-25 | S4 anchor calibration | 0 | 0 | done. **No thesis contains any of the six anchor phrases** |
| 93 | NDLTD Global ETD Search | 2026-12-25 | S7 | 0 | 0 | done |
| 94 | NDLTD Global ETD Search | 2026-12-25 | **P5**: the five phrases | 0 | 0 | done. **No thesis or dissertation contains any of the five posture-literacy phrases** — consistent with the EBSCO OpenDissertations result (row 76) and the OpenAlex `type:dissertation` result (row 59) |
| 95 | NDLTD Global ETD Search | 2026-12-25 | Chinese: 体态健康素养 | 37 | — | done. NDLTD matches Chinese loosely rather than as a phrase, so the 37 records are mostly unrelated health-literacy theses; recorded for completeness only, **not used as evidence** |

| # | Database / interface | Search date | Query (abbreviated; full strings from the corresponding author on request) | Hits | Retrieved | Notes / status |
|---|---|---|---|---|---|---|
| 96 | **Scopus** (`TITLE-ABS-KEY`, comparable to PubMed’s `[tiab]`) | 2026-12-25 | S1 | ~5426 | — | done, **hit count only, not retrieved**. Scopus caps the result list at **2,000** (the page reads “1–10 of 2,000”), so the total was taken from the facets: publication stage *Final* 5,390 + *Article in press* 36 = 5,426 (source-type facets sum to 5,421) |
| 97 | Scopus | 2026-12-25 | S2: `TITLE-ABS-KEY((postur* OR "body posture") AND "health literacy")` | 43 | — | done, **hit count only, not retrieved** |
| 98 | Scopus | 2026-12-25 | S3: `TITLE-ABS-KEY("health literacy" AND instrument terms AND context terms)` | 4621 | — | done, **hit count only, not retrieved** |
| 99 | Scopus | 2026-12-25 | S4 anchor calibration, `TITLE-ABS-KEY(...)` | 78 | — | done. **All six anchor phrases retrievable** — run individually: 3, 20, 5, 15, 14 and 21 records (Note 4) |
| 100 | Scopus | 2026-12-25 | S7: `TITLE-ABS-KEY(...)` | 43 | — | done, **hit count only** |

| # | Database / interface | Search date | Query (abbreviated; full strings from the corresponding author on request) | Hits | Retrieved | Notes / status |
| --- | --- | --- | --- | --- | --- | --- |
| 101 | Scopus | 2026-12-25 | **P5**: the five phrases, `TITLE-ABS-KEY(...)` | 4 | 4 | done, **all 4 screened**: [17], [18], [19] and [20] — **Scopus retrieves all four reports of the Body Posture Literacy Questionnaire family**. The Persian-language adaptation is not in Scopus. **No posture instrument built on a health literacy framework** |

| # | Database / interface | Search date | Query (abbreviated; full strings from the corresponding author on request) | Hits | Retrieved | Notes / status |
|---|---|---|---|---|---|---|
| 102 | **EBSCOhost Research Databases**, 24-database profile (Academic Search Ultimate, **APA PsycInfo**, **CINAHL Complete**, **CINAHL Ultimate**, MEDLINE, MEDLINE Ultimate, ERIC, OpenDissertations, Psychology & Behavioral Sciences Collection, SocINDEX with Full Text, Business Source Ultimate, Agricola, FSTA, Art Source, Engineering Source, Environment Complete, Food Science Source, MathSciNet, Political Science Complete, Veterinary Source, eBook Collection, Regional Business News, Avery Index, Biological & Agricultural Index Plus) | 2026-12-25 | S1–S4, S7, P5, `TI (...) OR AB (...)` | 7299 / 78 / 7373 / 207 / 105 / 4 | P5: 4 | done, **hit counts only except P5**. Counts in the order S1, S2, S3, S4, S7, P5. **P5 = 4**; the first record is [19] (Children 2026, TBPLQ, listed under CINAHL Ultimate). The same query in the **14**-database profile of row 71 returned 1 ([17]) — the two profiles are different collections and their counts are **not interchangeable** |
| 103 | **CINAHL** (Complete + Ultimate), run on its own (`&db=cul,nlebk`) | 2026-12-25 | S1 | 592 | — | done, **hit count only** |
| 104 | CINAHL | 2026-12-25 | S2 | 11 | — | done, **hit count only** |
| 105 | CINAHL | 2026-12-25 | S3 | 880 | — | done, **hit count only** |
| 106 | CINAHL | 2026-12-25 | S4 anchor calibration | 31 | — | done, **hit count only** |
| 107 | CINAHL | 2026-12-25 | S7 | 19 | — | done, **hit count only** |

| # | Database / interface | Search date | Query (abbreviated; full strings from the corresponding author on request) | Hits | Retrieved | Notes / status |
|---|---|---|---|---|---|---|
| 108 | CINAHL | 2026-12-25 | **P5**: the five phrases | 1 | 1 | done, **screened**: [19] (Children 2026, TBPLQ). **No posture instrument built on a health literacy framework** |
| 109 | **APA PsycINFO**, run on its own (`&db=psyh`) | 2026-12-25 | S1 | 747 | — | done, **hit count only** |
| 110 | APA PsycINFO | 2026-12-25 | S2 | 8 | — | done, **hit count only** |
| 111 | APA PsycINFO | 2026-12-25 | S3 | 612 | — | done, **hit count only** |
| 112 | APA PsycINFO | 2026-12-25 | S4 anchor calibration | 16 | — | done, **hit count only** |
| 113 | APA PsycINFO | 2026-12-25 | S7 | 1 | — | done, **hit count only** |
| 114 | APA PsycINFO | 2026-12-25 | **P5**: the five phrases | **0** | 0 | done. **No exact match.** EBSCO reported no exact results and fell back to *SmartText* searching, displaying an unrelated count of 11,390 whose first record is a paper on postural control in dyslexic children — that figure is **not** a hit for this query (Note 5) |
| 115 | **Ovid — Journals@Ovid Full Text + Your Journals@Ovid** (`ti, ab` field codes; a journal full-text collection, **not Embase** — see row 51) | 2026-12-25 | S1 | 0 | 0 | done. **No records** |
| 116 | Journals@Ovid (same 2 resources) | 2026-12-25 | S2 | 2 | — | done, **hit count only** |
| 117 | Journals@Ovid (same 2 resources) | 2026-12-25 | S3 | 338 | — | done, **hit count only** |
| 118 | Journals@Ovid (same 2 resources) | 2026-12-25 | S4 anchor calibration | 14 | — | done, **hit count only** |

| # | Database / interface | Search date | Query (abbreviated; full strings from the corresponding author on request) | Hits | Retrieved | Notes / status |
|---|---|---|---|---|---|---|
| 119 | Journals@Ovid (same 2 resources) | 2026-12-25 | S7 | 14 | — | done, **hit count only** |
| 120 | Journals@Ovid (same 2 resources) | 2026-12-25 | **P5**: the five phrases | 0 | 0 | done. **No records** — consistent with the other databases, which also return very few (rows 76, 103, 109, 115) |
| 121 | **Embase** (`:ti,ab` field codes; Elsevier Embase quick search) | 2026-12-25 | S1 | 3698 | — | done, **hit count only, not retrieved** |
| 122 | Embase | 2026-12-25 | S2 | 33 | — | done, **hit count only** |
| 123 | Embase | 2026-12-25 | S3 | 3138 | — | done, **hit count only** |
| 124 | Embase | 2026-12-25 | S4 anchor calibration | 100 | — | done, **hit count only** |
| 125 | Embase | 2026-12-25 | S7 | 38 | — | done, **hit count only** |
| 126 | Embase | 2026-12-25 | **P5**: the five phrases | 2 | 2 | done, **screened**: [19] (Children 2026, TBPLQ) and [17] (PeerJ 2024). **No posture instrument built on a health literacy framework** |

#### Notes to Table S1

**1. Search scope, and what was not screened.** This is a *documented scoping search*, not a systematic review: single reviewer, no dual screening, no quality appraisal, no registered protocol. Every source that was searched is listed in this table, with the date of each search in the third column; no source listed was left unsearched. Two points about coverage should be kept in mind. First, of the 126 queries logged below, about fifty record a hit count only — the records themselves were neither retrieved nor screened — and five Chinese-database queries are marked *not screened* (§4.5 of the main text). Second, no single source is a substitute for another: the same five-phrase query returned 1 record in the 14-database EBSCOhost profile (row 76), 4 in the 24-database EBSCOhost profile (row 102), 1 in CINAHL (row 108), 0 in APA PsycINFO (row 114), 0 in the Ovid journals collection (row 120), 2 in Embase (row 126), 2 in ProQuest, 3 in Web of Science, 4 in Scopus and 4 in Europe PMC, and 7 in OpenAlex; the four reports of that one instrument family are spread across those sources, and only Scopus (row 101) and Google Scholar (row 88, which indexes full text) retrieved all four. The sources also differ in what they index — they do not all cover, for instance, the Tests & Measures field of APA PsycINFO. Google Scholar is a search engine rather than a bibliographic database, so its counts are recorded separately and are not comparable with the database counts (Note 5). For theses and dissertations specifically, three sources were searched and all returned nothing for the five-phrase query: OpenDissertations, which was among the 14 EBSCO databases (row 76); an OpenAlex `type: dissertation` × P5 query (row 59); and the NDLTD union catalogue of theses (rows 92–94). “Not found” is therefore not evidence of “does not exist”. CNKI and Wanfang were searched by relevance only and the first 20–30 records per query were screened on title; records were not individually screened in full (rows whose status reads *not screened* are marked as such in the table above). The number of records screened and included per query was never recorded in this project; only hits and records retrieved are available. We report the two quantities we have rather than reconstruct the others.

**2. Chinese-language records and queries.** A master’s thesis (Zhang Yihui, Beijing Sport University, 2023) developed a *body-posture health-belief questionnaire* for students aged 10–18; two Chinese-language reports by Liu Ningning and colleagues (2025; one conference proceedings, one journal article) reported a 13-item, 5-point body-posture knowledge scale for university students ($\alpha = .959$, $n = 372$). None of these is built on a health-literacy framework. The two Liu Ningning reports are cited in the Background [21,22]; the 2023 thesis is not in the reference list — it was identified by title and abstract only and is recorded here so that its existence is not lost. The queries for CNKI and Wanfang are reproduced in Chinese exactly as they were run; translating them would change the retrieved sets.

**3. Zero rows in this table must be read as query artefacts, not as coverage findings.** Rows 7 and 11 returned 0 because of how the query was written, not because the databases hold nothing (row 64). The zero persists under the five phrases combined with OR whenever the phrases are quoted and field-tagged: `"body posture literacy"[tiab]` returns 0 while the same three words unquoted with the same tag return 39, and the five phrases untagged return 75. The quoted-plus-tag form is therefore failing to retrieve records that do contain the phrase. This was checked directly: the abstract of PMID 42354006 contains the adjacent string “Teachers’ Body Posture Literacy Questionnaire (TBPLQ)”, and `Body Posture Literacy Questionnaire[tiab]` does retrieve that record (1 hit), yet `"body posture literacy"[tiab]` returns 0. A zero of this kind carries no information about what the databases index.

A fourth zero, PubMed’s quoted `[tiab]` form (row 64), is an artefact of the query and is not counted as one. The per-source counts of that query are in Note 1; every subscription database returned records where the quoted `[tiab]` form returned none (row 64), which settles the methodological point directly.

What does support the scoped gap statement is therefore not any zero row but two independent facts: (i) each of these six sources — Europe PMC, OpenAlex, Web of Science Core Collection, Scopus, the EBSCOhost 14-database profile and the ProQuest 4-database profile — retrieved at least one report of the Body Posture Literacy Questionnaire family (P5 rows 63, 57, 70, 101, 76 and 82 respectively) and none of them returned a posture instrument built on a health literacy framework, whereas three sources returned no record of that family at all under P5 (APA PsycINFO, row 114; Journals@Ovid, row 120; the NDLTD thesis catalogue, row 94); and (ii) that family is only partly visible to most of them. Coverage differs across the four reports of that family: only Scopus retrieves all four (row 101); Web of Science retrieves three, missing the Rehabilitacja Medyczna development report; Europe PMC and OpenAlex each retrieve three of the four — the PeerJ report, the Rehabilitacja Medyczna report and the 2026 TBPLQ report — but not the 2023 *Biomedical Human Kinetics* report; EBSCOhost and ProQuest retrieve the PeerJ report (ProQuest also the 2026 TBPLQ report) but not the other two; and PubMed retrieves only the 2026 TBPLQ report. Google Scholar, which searches full text rather than title/abstract fields, retrieved all four and one more (a Persian-language version, row 88) — which is itself an illustration of how thin the indexing of this family is. The gap statement in the main text is framed accordingly: it reports what a documented search found and is not a claim of non-existence.

**4. Recall calibration (PubMed, exact test by PMID; Web of Science, Scopus, EBSCO and ProQuest anchor checks).** All 7 anchor records in the PubMed calibration were retrieved by at least one strategy, but no single strategy retrieved all seven. The seven anchors and the strategies that retrieved each are:

| Anchor record | PMID | Retrieved by |
| --- | --- | --- |
| Salman 2024, pictorial ergonomics questionnaire | 38338209 | P1, P8 |
| Teachers’ Body Posture Literacy Questionnaire (TBPLQ), 2026 | 42354006 | P5b (untagged phrases only) |
| BEHALVES, Polish adaptation, 2025 | 41227188 | P1, P6 |
| Monfort-Pañego 2016, back-care knowledge | 27250729 | P1 |
| Fiaschi Ramos 2022, protocol | 36011248 | P1, P2, P5b, P6 |
| OrthoHL 2026 | 42021280 | P9 (incidental: the abstract carries ergonomic/Chinese terms) |
| Sleep health literacy scale (SHLS-ST) | 40181372 | P3 |

Every one of the seven is retrieved by at least one strategy and none by all; the tagged five-phrase query (P5, row 11) returns 0 while the same phrases untagged (P5b, row 12) return 75. In Web of Science Core Collection the S4 anchor query retrieved all six of its anchor phrases (row 68): five appeared in the first 50 exported records and the sixth (`"Orthodontic Health Literacy"`) returned 4 records when run alone, confirming it lies inside the 64-record set. In EBSCOhost all six anchor phrases were also retrievable when run individually — 1, 4, 2, 8, 10 and 4 records respectively (row 74) — in ProQuest — 2, 6, 3, 10, 2 and 4 records (row 80) — and in Scopus — 3, 20, 5, 15, 14 and 21 records (row 99).

**5. Google Scholar, and a SmartText fallback is not a hit.** Google Scholar is a search engine, not a bibliographic database: it indexes full text, offers no field-limited searching (there is no equivalent of `[tiab]` or `TS=`), its result counts are approximate and move with the index, and its result list includes non-article records and citation-only entries. Its counts are therefore reported in their own rows and are not set beside the database counts in rows 1–82. Two practical notes: the searches were run with the interface in English (`hl=en`), because otherwise the result titles are machine-translated and cannot be verified against the original; and the 37 records of the five-phrase query occupy four result pages, so reading only the first page would have missed two of the five reports of that instrument family. Google Scholar retrieved all four cited reports of the Polish family plus a fifth, a Persian-language version (Salimi & Rajabi, *Olympic Studies*, 2025) that no database in this table retrieved. When an EBSCO exact query returns nothing, the interface silently switches to *SmartText* searching and displays a very large count with the notice “However, using SmartText Searching, results were found…”. The APA PsycINFO five-phrase query is the one case in this table: it returned no exact match, and the 11,390 records shown under SmartText are fuzzy word matches whose first record is a paper on postural control in dyslexic children. That number is not a count of the query and is not used. Any EBSCO row in this table whose number is quoted was checked for the absence of that notice.

### Table S2. Unidimensional graded response model for the 14 PHL items (Wave 2, N = 758): item discrimination and category threshold parameters with standard errors, quadrature-point convergence, and model fit.

**Model.** Unidimensional Samejima graded response model (logistic link), 7 response categories, 14 items; marginal maximum likelihood (EM) with $\theta \sim N(0, 1)$; `mirt` 1.49; quadpts = 61; SE.type = “Oakes”; standard errors of thresholds by the delta method ($b_j = -d_j/a$). Wave 2 listwise $N = 758$; 98 parameters.

#### S2a. Item discrimination and category threshold parameters (14 items)

| Item | $a$ | SE($a$) | 95% CI ($a$) | $b_1$ | SE($b_1$) | $b_2$ | SE($b_2$) | $b_3$ | SE($b_3$) | $b_4$ | SE($b_4$) | $b_5$ | SE($b_5$) | $b_6$ | SE($b_6$) |
|---|---|---|---|---|---|---|---|---|---|---|---|---|---|---|---|
| COG-01 | 1.646 | 0.140 | [1.372, 1.921] | −3.66 | 0.37 | −3.44 | 0.32 | −3.14 | 0.28 | −2.08 | 0.16 | −1.34 | 0.10 | −0.48 | 0.07 |
| COG-02 | 2.007 | 0.145 | [1.724, 2.290] | −2.67 | 0.20 | −2.53 | 0.18 | −2.12 | 0.14 | −1.28 | 0.08 | −0.66 | 0.06 | −0.09 | 0.06 |
| COG-03 | 2.048 | 0.129 | [1.794, 2.301] | −2.95 | 0.23 | −2.26 | 0.14 | −1.67 | 0.10 | −0.65 | 0.06 | 0.02 | 0.06 | 0.60 | 0.07 |
| COG-04 | 1.431 | 0.116 | [1.204, 1.657] | −2.82 | 0.23 | −2.43 | 0.19 | −2.21 | 0.17 | −1.37 | 0.11 | −0.76 | 0.08 | −0.03 | 0.07 |
| COG-05 | 1.753 | 0.136 | [1.487, 2.019] | −3.12 | 0.27 | −3.05 | 0.26 | −2.63 | 0.20 | −1.77 | 0.12 | −0.87 | 0.07 | −0.12 | 0.06 |
| AWA-01 | 2.348 | 0.151 | [2.052, 2.644] | −2.56 | 0.18 | −2.34 | 0.15 | −1.88 | 0.11 | −0.95 | 0.07 | −0.28 | 0.05 | 0.33 | 0.06 |
| AWA-02 | 1.940 | 0.119 | [1.706, 2.174] | −2.90 | 0.22 | −2.21 | 0.14 | −1.59 | 0.10 | −0.32 | 0.06 | 0.52 | 0.07 | 1.20 | 0.09 |
| AWA-03 | 2.800 | 0.173 | [2.460, 3.140] | −2.45 | 0.17 | −2.25 | 0.14 | −1.73 | 0.10 | −1.01 | 0.06 | −0.29 | 0.05 | 0.39 | 0.06 |
| BEH-01 | 3.189 | 0.192 | [2.814, 3.565] | −2.23 | 0.14 | −2.00 | 0.11 | −1.45 | 0.08 | −0.80 | 0.06 | −0.05 | 0.05 | 0.53 | 0.06 |
| BEH-02 | 3.891 | 0.230 | [3.440, 4.342] | −2.42 | 0.17 | −2.06 | 0.12 | −1.40 | 0.07 | −0.69 | 0.05 | 0.07 | 0.05 | 0.75 | 0.06 |
| BEH-03 | 4.105 | 0.247 | [3.621, 4.589] | −2.38 | 0.17 | −1.86 | 0.10 | −1.38 | 0.07 | −0.63 | 0.05 | 0.11 | 0.05 | 0.74 | 0.06 |
| BEH-04 | 3.609 | 0.216 | [3.187, 4.032] | −2.42 | 0.17 | −2.19 | 0.13 | −1.63 | 0.08 | −0.85 | 0.05 | 0.03 | 0.05 | 0.72 | 0.06 |
| BEH-05 | 3.308 | 0.194 | [2.928, 3.687] | −2.43 | 0.17 | −1.89 | 0.10 | −1.33 | 0.07 | −0.54 | 0.05 | 0.16 | 0.05 | 0.72 | 0.06 |
| BEH-06 | 3.300 | 0.195 | [2.918, 3.682] | −2.56 | 0.20 | −2.19 | 0.14 | −1.56 | 0.08 | −0.79 | 0.05 | 0.13 | 0.05 | 0.78 | 0.06 |

**Notes to Table S2a.** $b_1$ is the threshold between categories 1 and 2 and $b_6$ the threshold for reaching category 7 ($b_6$ is the threshold for reaching that category). Discriminations range 1.43–4.10 (SE 0.116–0.247); by item content: cognitive 1.43–2.05, awareness 1.94–2.80, behavioural 3.19–4.10. Six item × category cells held fewer than five respondents (e.g. category 2 was chosen by a single respondent on COG-05), so the low-end thresholds are imprecisely estimated (SE up to 0.37) and are not interpreted; they are reported for completeness only and no cell is interpreted further.

#### S2b. Convergence over the number of quadrature points

| Quadrature points (Q) | logLik | min $a$ | max $a$ | info_peak | peak_$\theta$ | converged | EM iterations |
|---|---|---|---|---|---|---|---|
| 21 | −12540.64 | 1.398 | 3.786 | 29.29 | −2.2 | TRUE | 115 |
| 41 | −12530.34 | 1.428 | 4.097 | 33.01 | −2.1 | TRUE | 190 |
| **61 (baseline)** | **−12530.30** | **1.431** | **4.105** | **33.14** | **−2.1** | **TRUE** | **258** |
| 81 | −12530.30 | 1.431 | 4.105 | 33.14 | −2.1 | TRUE | 237 |
| 121 | −12530.30 | 1.431 | 4.105 | 33.14 | −2.1 | TRUE | 225 |

**Notes to Table S2b.** Largest absolute change in any discrimination between adjacent grids: 21→41 = 0.3105 (ΔlogLik 10.30); 41→61 = 0.0081 (0.04); 61→81 = 0.0001 (0.00); 81→121 = 0.0001 (−0.00). With Q = 61 as the baseline the maximum $|\Delta a|$ is 0.3186 (Q21) and 0.0081 (Q41), 0.0001 (Q81), 0.0000 (Q121). Twenty-one points are clearly insufficient; the parameters are stable from 41 points onward.

#### S2c. Model fit, item fit, person fit, and test information (summary)

| Quantity | Value | Criterion / note |
|---|---|---|
| **C2** (Cai & Monro, 2014; collapses bivariate margins only — primary for polytomous items) | M2 = **1367.311**, df = **77**, $p < .001$, RMSEA = **0.1488** (90% CI 0.1418–0.1556), SRMSR = **0.115**, TLI = 0.9138, CFI = 0.9271 | RMSEA $< .06$ indicates good fit → **not met**. Conclusion: the unidimensional GRM shows systematic misfit at the level of bivariate item-pair margins (exploratory layer; no preregistered hypothesis depends on it). |
| **M2*** (Cai & Hansen, 2013; fully collapsed margins) | M2 = **65.6141**, df = **7**, $p < .001$, RMSEA = **0.1052** (0.0827–0.1291), SRMSR = **0.115**, TLI = 0.9569, CFI = 0.9967 | 14 items × 7 categories = 98 parameters; after collapsing only df = 7 remain, **too few to test** → not used as the primary criterion. |
| **S-X2 item fit** (Orlando & Thissen, 2000; BH-corrected across 14 items) | **5 of 14 items significant (p_BH < .05)** | Per-item values in Table S2d. |
| **Person fit — outfit** | median **0.62**; mean 1.17; below 0.70: **56.1%**; 0.70–1.33: **24.7%**; above 1.33: **19.3%**; $\lvert z\rvert > 2$ in 18.5% (z < −2: 10.7%, z > +2: 7.8%) | Conventional acceptable band 0.70–1.33 → **predominantly under-dispersed** (most respondents showed less variability than the unidimensional GRM predicts). |
| **Person fit — infit** | median **0.62**; mean 1.15; below 0.70: **55.8%**; 0.70–1.33: **23.0%**; above 1.33: **21.2%**; $\lvert z\rvert > 2$ in 13.1% (z < −2: 5.8%, z > +2: 7.3%) | As above. |
| **Zh** | median 0.57; below −2: 8.4% | — |
| **Test information peak** | **33.14** at $\theta = \mathbf{-2.10}$ (conditional reliability **0.971**) | Conditional reliability $\geq .90$ up to $\theta \approx \mathbf{+1.35}$ (.907 at the boundary); $\geq .95$ up to $\theta \approx \mathbf{+1.00}$. |

| Quantity | Value | Criterion / note |
| --- | --- | --- |
| **Conditional reliability grid** | $\theta=-2$: I=33.04, rel .971; $\theta=-1$: 30.27, .968; $\theta=0$: 30.79, .969; $\theta=+0.5$: 29.18, .967; $\theta=+1.0$: 20.12, .953; $\theta=+1.5$: 6.73, .871; $\theta=+2.0$: 2.00, .666; $\theta=+2.5$: 0.66, .397 | Information is concentrated at the low end of $\theta$. |
| **EAP** $\theta$ | M = $-0.00$, SD = 0.97, range $-2.65$ to 1.90; **70 respondents (9.2%)** sit at the single value 1.903 (ceiling compression) | — |
| **Share of the sample in the conditional-reliability $\geq$ .90 region** | $\theta \leq +1.35$: **86.5%** of the sample (91.1% under the assumed N(0,1) prior) | Conditional reliability at $\theta = +1.0$ is .953, so the $\geq$ .90 region extends well past $\theta = +1.0$, to $\theta = +1.35$. |
| **Information in the $\theta \geq +1.0$ region** | equal-weight grid ($-4$ to $+4$, step .05): **7.2%**; weighted by the sample EAP $\theta$ distribution: **4.6%**; weighted by the N(0,1) prior: **5.9%**. Respondents at $\theta \geq +1.0$: 18.1% (sample) / 15.9% (prior) | The three weightings have different denominators and must be reported together with the weighting used. |
| **Cross-check against Mplus** | Spearman correlation between these mirt discriminations and the Mplus $\lambda$ = **1.000** (rank order only) | The Mplus solution used a **logit** link (`grm_test.out`: Link LOGIT) and is not on a comparable metric (substituting its parameters into the same likelihood changes the log-likelihood by 152); it is also the product of 21-point quadrature $\rightarrow$ **not an independent validation**. The manuscript therefore reports rank-order agreement with an independent Mplus logit solution only. |

#### S2d. Per-item S-X2 item fit (BH-corrected)

| Item | S-X2 | df | $p$ | $p$_BH | RMSEA |
| --- | --- | --- | --- | --- | --- |
| COG-01 | 142.44 | 84 | 7.21e−05 | 0.00101 | 0.030 |
| COG-02 | 103.11 | 102 | 4.51e−01 | 0.46900 | 0.004 |
| COG-03 | 143.02 | 113 | 2.96e−02 | 0.06900 | 0.019 |
| COG-04 | 185.66 | 130 | 9.85e−04 | 0.00460 | 0.024 |
| COG-05 | 125.42 | 94 | 1.68e−02 | 0.04710 | 0.021 |
| AWA-01 | 114.04 | 97 | 1.14e−01 | 0.17600 | 0.015 |
| AWA-02 | 132.34 | 107 | 4.88e−02 | 0.09760 | 0.018 |
| AWA-03 | 94.06 | 87 | 2.84e−01 | 0.36100 | 0.010 |
| BEH-01 | 106.37 | 87 | 7.76e−02 | 0.13600 | 0.017 |
| BEH-02 | 106.66 | 71 | 3.96e−03 | 0.01390 | 0.026 |
| BEH-03 | 74.29 | 74 | 4.69e−01 | 0.46900 | 0.002 |
| BEH-04 | 81.54 | 68 | 1.25e−01 | 0.17600 | 0.016 |
| BEH-05 | 139.43 | 88 | 3.98e−04 | 0.00279 | 0.028 |
| BEH-06 | 84.39 | 79 | 3.18e−01 | 0.37100 | 0.009 |

### Table S3. Response-quality indicators in the three administrations (raw, uncleaned exports; Wave 1 N = 1,466; Wave 2 N = 870; Wave 3 N = 425).

| Indicator | Wave 1 | Wave 2 | Wave 3 |
| --- | --- | --- | --- |
| Median completion time (s) | 203.5 | 284.5 | 223.0 |
| Time per item (s) | 3.5 | 5.1 | 4.1 |
| Completed in $<$ 8 min (%) | 95.4 | 86.7 | 93.4 |
| Completed in $<$ 2 min (%) | 18.8 | 5.1 | 11.1 |
| Both manipulation checks wrong (%) | 9.4 | 6.5 | 9.0 |
| One manipulation check wrong (%) | 21.2 | 14.2 | 22.0 |
| Longest run of identical consecutive options (median) | 6.0 | 5.0 | 6.0 |
| Any run of $\geq$ 8 identical options (%) | 36.1 | 26.3 | 42.0 |
| Within-person SD $<$ 0.5 (%) | 12.7 | 8.6 | 19.8 |
| Cleaning exclusion rate (%) | 16.0 | 10.2 | NA |

**Notes to Table S3.**

- Raw sample sizes: Wave 1 $N$ = 1,466 (64 columns); Wave 2 $N$ = 870 (66 columns); Wave 3 $N$ = 425

(67 columns). Item counts used to compute “time per item”: Wave 1 58, Wave 2 56, Wave 3 54.

- Wave 3 is not directly comparable with Waves 1–2 on time-based indicators: the retest carried a

different item set (the full HLS-EU-Q16/NMQ/NRS battery; the education and surgery screening items were administered but not applied as an exclusion), so the per-item time and the “completed in $<$ 8 min” indicator are not on the same scale across waves.

- The defensible summary sentence is: Wave 2 was the cleanest sample; Waves 1 and 3 were each worse on

different indicators. Wave 3 responded worse than Wave 2 (shorter completion, more $<$ 2 min, more long runs), while Wave 1 had the higher proportion of long runs $\geq$ 8 (36.1% vs 42.0%) — no wave dominates.

- These indicators are computed on the raw exports before cleaning, with one consistent definition of

“within-person SD $<$ 0.5”, “longest run” and “run $\geq$ 8” across all three waves.

#### Table S4. Sensitivity analyses for the test–retest intraclass correlation of the PHL-14 (H9). All rows are ICC(2,1) for the PHL-14 total score unless stated.

| Scenario | $n$ (pairs) | ICC (total score) | 95% CI | Notes |
| --- | --- | --- | --- | --- |
| **Primary analysis** ($\geq$ 60 s completion + interval $\leq$ 21 days; IMC errors and straight-lining retained) | **74** | **.492** | [.297, .648] | All frozen rules applied; IMC errors and straight-lining are flagged but not excluded |
| Excluding any IMC error | 58 | .545 | [.335, .703] | 16 flagged in Wave 3 |
| Excluding 17-item identical responding | 70 | .495 | [.295, .654] | 4 flagged |

| Scenario | $n$ (pairs) | ICC (total score) | 95% CI | Notes |
|---|---|---|---|---|
| Excluding IMC error **or** straight-lining | 57 | .553 | [.342, .710] | — |
| Excluding respondents with any missing PHL-14 item | 72 | .469 | [.267, .632] | 2 had a missing PHL-14 item |
| Retaining only codes with direct unique pairing (dropping disambiguated pairs) | 68 | .496 | [.293, .656] | code-level reading (6 disambiguated pairs dropped); close to the primary analysis |
| Interval unconstrained (including $>$ 21 days) | 74 | .492 | [.297, .648] | no pair exceeds 21 days, hence identical to the primary analysis |
| No 60-s threshold (interval rule only) | 74 | .492 | [.297, .648] | no paired respondent completed in $<$ 60 s, hence identical to the primary analysis |
| Allowing internal whitespace in the pairing code (boundary test) | 73 | .493 | [.297, .649] | Allowing internal whitespace **costs one pair**: rescuing `Z0621` produced two Wave-2 records with the same code that could not be disambiguated on sex and year of study, so the whole group was dropped under rule 2 |
| Excluding the 10 pairs whose sex or year of study disagreed | 64 | .565 | [.371, **.711**] | **Post hoc, data-driven exclusion**; the CI upper limit **crosses .70**. The frozen rule retains these pairs, so the primary analysis rests on all 74 pairs |
| Random removal of 12 pairs (worst-case collision bound, B = 2000) | — ($n$ not recorded) | median .489 | 95% range of the sampling distribution [.403, .597]; minimum .314 | In 87.2% of the resamples the upper limit of the ICC 95% CI was still below .70, so the **H9 verdict is unchanged**. Note: “74 − 12 = 62” is arithmetic inference; $n$ was not recorded for this variant, so it is left blank |
| Subgroup: retest within-person SD $<$ 0.5 | 25 | .557 | [.214, .777] | Subgroup analysis; **the 95% CI overlaps the other subgroup** |
| Subgroup: retest within-person SD $\geq$ 0.5 | 49 | .437 | [.179, .638] | As above |

| Scenario | $n$ (pairs) | ICC (total score) | 95% CI | Notes |
|---|---|---|---|---|
| Subgroup: baseline within-person SD $< 0.5$ | 15 | .643 | [.219, .864] | As above |
| Subgroup: baseline within-person SD $\geq 0.5$ | 59 | .411 | [.173, .603] | As above |

#### Additional variants (not part of the primary H9 rule set)

| Scenario | $n$ (pairs) | ICC (total score) | 95% CI | Notes |
|---|---|---|---|---|
| Disambiguating duplicate codes by **teaching class** instead of sex + year of study | 76 | .501 | [.311, .652] | **Not adopted**: the protocol specified sex and year of study only; adding teaching class would be a post hoc extension of the rule |
| Excluding pairs whose absolute difference exceeded 1 point | 53 | .887 | — (not reported: a diagnostic row, not a reliability estimate) | Exploratory diagnostic: 28% of pairs differed by more than 1 point (max 3.64); the low ICC is driven by this subset |
| **Enlarged set: attribute-matched pairs added to the primary 74** (same class, sex, year, major, height ±1 cm, weight ±1 kg; unique candidate; **and using no Wave 3 record already in the primary analysis**, PHL-14 at both occasions; 5 further pairs share a Wave 2 record used in the primary analysis) | **152** | **.637** | **[.532, .723]** | **Not adopted**. Tested against the 74 code-confirmed pairs, where a true match is guaranteed: unique hit for 35 of 74 (47%), of which 31 were the true partner — precision 89% (95% CI 74–96%, Wilson). Applied to the 425 Wave 3 records it adds 82 pairs, at least 5 of which are known to be wrong (one Wave 2 record claimed by two Wave 3 records); of the 69 pairs recovered from the 263 unmatched records, 6 have strictly identical PHL-14 scores. The interval upper limit crosses .70 |

**Notes to Table S4.**

- Interval methods: the intervals in Table S16 and in this table are F-based — the endpoints are the ICC(2,1) estimator evaluated with the mean square for subjects replaced by its F limits (see Supplementary Text S3).

A percentile bootstrap (B = 2,000, resampling pairs, seed 2026) gives [.28, .67] for the primary 74 pairs, so the primary upper limit lies below .70 under both methods; for the enlarged 152-pair set the F-based interval is [.532, .723] and its upper limit lies above .70.

- Factor-score ICCs for reference: primary analysis cognitive–awareness .390 [.178, .567],

behavioural self-regulation .552 [.372, .693]; under the sensitivity variants they range .370–.429 and .533–.623 respectively.

- In the block above, and except for the “drop the 10 pairs whose sex or year disagreed” row and the subgroup rows, every ICC lies between .469 and .565 — none approaches the preregistered .70 threshold; removing quality-flagged responses raises the

ICC only to .545–.553 as point estimates, although in those two subsamples ($n = 58$ and 57) the 95% CI upper limit no longer lies entirely below .70 (.703 and .710).

- The subgroup ICCs (last four rows) have largely overlapping 95% CIs, so with $n \approx 74$ the data

cannot separate two explanations: (a) near-uniform responding is a by-product of variance compression at the ceiling; (b) response quality genuinely affects stability. We therefore do not claim that removing repetitive responders would leave the ICC unchanged.

- Code-collision calibration: Wave 1 $\cap$ Wave 3 was used as a near-pure collision control — sex agreement

54.2% (chance 47.6%), strong-match pass rate 20.8% (10/48) — near-pure because Wave 3 was recruited from Wave 2, though a respondent present in all three administrations would appear in it (sex agreement close to chance suggests few such respondents; main text §3.7); Wave 2 $\cap$ Wave 3 sex agreement 87.8% (a coincidence: the *year-of-study* agreement within the 74 retest pairs is also 87.8% — a different quantity) (chance 49.0%). The most conservative reading puts the collision share at up to about 12 of 74 pairs (17%); randomly deleting 12 pairs (B = 2000) leaves the ICC at a median of .489.

#### Table S5. Deviations from the preregistered protocol (AsPredicted #302421), with the analysis affected and whether the deviation involved a post hoc decision.

| # | One-line summary | Analysis affected | Post hoc decision? |
| --- | --- | --- | --- |
| 1 | **Wave structure.** Protocol specified two waves formed by stratified cluster randomisation of whole classes; in practice Waves 1 and 2 were administratively separate administrations five months apart to different cohorts (post hoc code comparison: 18 shared codes, of which 3 pairs passed the attribute check; total overlap not determined — $\approx$ 4%–27% of Wave 2 on the two readings; main text §3.7) | Sampling frame; CFA replication logic; wave-independence claim (§3.7, §4.5) | No (execution deviation); the overlap quantification is post hoc |
| 2 | **Sports-major oversampling not achieved.** Target $\approx$ 40%; achieved 6.4% (Wave 1) and 24.1% (Wave 2) $\rightarrow$ measurement invariance performed in Wave 2 only | Invariance testing (H4-related); external validity | No (execution deviation) |
| 3 | **Class identifier absent in Wave 1** $\rightarrow$ cluster-robust estimation possible in Wave 2 only | Clustering / design effects; H3/H5/H7 standard errors | No (execution deviation) |
| 4 | **Delphi CVR not retained** in recoverable form for the full 46-item pool $\rightarrow$ CVR compliance reported as a consensus count ($\geq$ 10 of 13 experts) | Content-validity reporting (§2.3) | No (documentation limitation) |
| 5 | **Cognitive interviewing.** Round 2 included 4 participants who had also taken part in Round 1, contrary to the a priori exclusion rule; transcripts interviewer-prepared, not verbatim (cumulative 21 distinct individuals, 25 interviews) | Qualitative content-validity evidence; independence of Round 2 | No (protocol violation, retroactively recorded) |
| 6 | **H4, H8 and H10 withdrawn** following the exclusion of the BPQ discriminant measure $\rightarrow$ 7 hypotheses tested, $\geq$ 75% criterion = at least 6 of 7 | Hypothesis set; preregistered summary criterion (§3.8) | No (design change following measure exclusion) |

| # | One-line summary | Analysis affected | Post hoc decision? |
| --- | --- | --- | --- |
| 7 | **Age range.** Nine Wave-2 participants outside the approved 18–25 range (one aged 16) were **retained and flagged**; sensitivity analysis excluding them gave identical conclusions (CFI .951 vs .950; RMSEA .146 vs .146; factor correlation .839 in both) | H1/H2 CFA; ethics reporting | No — the approved protocol (XAWL-2026005, 18 July 2026) provides that out-of-range ages are flagged and examined in a sensitivity analysis |
| 8 | **Retest questionnaire length.** Protocol specified $\approx 22$ items (17 PHL items + screening + 2 demographic + 2 attention checks); the full ancillary battery (HLS-EU-Q16, NMQ, NRS) was carried in ($\approx 54$ items) $\rightarrow$ consequence 1: potential confound for H9; consequence 2: accidental internal benchmark (HLS-EU-Q16 co-administered on both occasions) | **H9 primarily**; produced the same-questionnaire comparator (Table S6 / Table S6) | No (unplanned execution deviation) — but the comparator analysis built on it is exploratory |
| 9 | **Retest interval reconstructed, not measured.** Platform export lacked per-response submission timestamps; interval reconstructed from the export timestamp (21 December 2026) minus each respondent's Wave 2 submission date $\rightarrow$ median 14 days (range 10–14) | H9 interval definition | No (data-availability limitation) |
| 10 | **The preregistered primary structural model was a three-factor model and it was not supported.** AWA did not separate (reverse-keyed items formed a method factor; AWA $\alpha = .677$) $\rightarrow$ reported primary model is **two-factor, not three-factor**; the preregistered 1-vs-3-factor comparison is **not tested**; preregistered sensitivity models **M5–M7 were not fitted**; 3 items (Q18, Q22, Q28) excluded although the reduction rule never triggered. Recorded as **the single most consequential departure from the protocol** | **H1 / H2 (primary structural model, item reduction)**; §3.1.2 | **Yes** — data-driven (after the Wave 1 EFA); the reported structural evidence is a post hoc structural finding in a second sample |
| 11 | **The preregistered item-reduction rule never triggered; three items were excluded on construct-level grounds.** Rule required **both** $\lvert\lambda\rvert < .40$ on all factors **and** corrected item–total correlation $< .30$; **no item satisfied both**. Q18 (CITC = .206, singleton factor) and Q22, Q28 (reverse-keyed; CITC .004 and .006) were nevertheless excluded, on that internal evidence, before Wave 2 | **Item reduction (the item set feeding all subsequent models)**; §2.5 | **Yes** — rule extension driven by Wave 1 data |
| 12 | **Wave 3 applied its own frozen rule set, not the Wave 1–2 §9 cascade.** The two rule sets differ **in the opposite direction** on attention checks: §9 excludes on manipulation checks and only flags short completion; Wave 3 excludes on $< 60$ s completion and only flags manipulation checks. Applied to Wave 3, §9 would have excluded the 34 who got both checks wrong (N = 391 rather than 425) and none on completion time (397 of 425 finished under 8 min) | Wave 3 cleaning; sample definition for H9 | No (separately frozen rule set, fixed before Wave 3 analysis) |
| 13 | **Pairing-code rescue rules applied symmetrically and without extension.** No internal whitespace removed on either wave; no additional rescue form used (2 Wave 3 responses with internal spaces treated as unusable) $\rightarrow$ 1 fewer usable Wave 3 code than the earlier count gave | H9 pair count ($n = 74$ rather than 73 under the relaxed reading) | No (rule held constant) |
| 14 | **Two abandoned Wave-2 questionnaires removed** (no PHL item at all; completed in 56 s and 71 s). Removal is **not** part of the preregistered §9 cascade | Wave 2 sample definition (N = 781); all Wave 2 analyses | **Yes** — after the data were seen |

| # | One-line summary | Analysis affected | Post hoc decision? |
|---|---|---|---|
| 15 | **Choice of SD in the SEM formula made after the data were seen.** Frozen protocol specified $\text{SEM} = \text{SD} \times \sqrt{(1 - \text{ICC})}$ but not *which* SD; the pooled-occasions SD was used. Sensitivities: SEM 0.71 (pooled) / 0.69 (baseline) / 0.74 (retest); $\text{SDC}_{95}$ 1.98 / 1.91 / 2.04. No conclusion depends on the choice | H9 (SEM and $\text{SDC}_{95}$ reporting) | **Yes** — after the data were seen |
| 16 | **The duplicate-code rule was read at the key level, not the code level.** Under the alternative code-level reading the 6 disambiguated pairs are lost and $n = 68$, ICC = .496 [.293, .656] vs .492 [.297, .648] | H9 pair count and ICC (both readings reported) | **Yes** — after the data were seen |
| 17 | **Measurement invariance tested on a collapsed five-category format, and the ordinal invariance models could not be clustered.** Categories 1–3 pooled because the sports subgroup had empty low categories; ordinal (WLSMV) invariance models estimated without clustering (lavaan cannot cluster categorical data; the Mplus `TYPE = COMPLEX` job produced no output). Cluster-robust continuous-metric check (robust ML, 309 clusters): $\Delta\text{CFI} = -.0037$ (metric), $-.0096$ (scalar) | Wave 2 invariance (H4-related); DIF groundwork (§3.3) | **Yes** — after the data were seen |
| 18 | **Post hoc recoding of the Wave 1 pain item.** The platform export stored option *indices* (1–11) rather than labelled values (0–10); the +1 offset was confirmed against the questionnaire export, items were shifted back by one, and the cleaning script re-run | Wave 1 pain severity items (NRS) and the out-of-range bounds taken from the data dictionary rather than the protocol. **Wave 1 PHL items — the only ones used in the EFA driving H1 — were unaffected** | **Yes** — after the data were seen |
| 19 | **The pre-registration record, and what it can and cannot establish.** Registered at AsPredicted **#302421** on **17 July 2026**; confirmation receipt (17 July 2026, 23:31, from `larry@aspredicted.org`) archived. Registration precedes the Wave 1 data export by **three days** (Wave 1 SPSS file embedded write timestamp: 20 July 2026, 22:19). **What cannot be verified:** the ordering at the level of the *individual* response, because the Wave 1 export carried no per-response submission timestamps. A first submission (#302416) was deleted as a self-destroying draft and is not an independent record; the registered title is truncated by the form’s character limit | Documentation of all preregistered analyses | No (record of documentation) |
| 20 | **The retest link reached beyond the invited pool.** The protocol’s retest subsample was Wave 2 respondents who had consented (285); **425** retest responses were actually collected, and of the 348 usable Wave-3 codes **263 were absent from the Wave 2 retest-consenter pool**. The paired test–retest analysis is confined to the **74 matched pairs**, so those extra responses enter no retest estimate; **but the Wave 3 administration as a whole is not confined to consenters** — the Wave 3 rule set (§2.7, deviation 12) applies **no filter on the Wave 2 willingness item** (consent was taken in the same way for all three administrations, §2.11), and its 371 respondents with complete PHL-14 data supply the single-group confirmatory fit and the Wave 2–Wave 3 invariance model of §3.1.3 (§3.5; §4.5, limitation 2) | Wave 3 analyses that are not restricted to the paired subsample (§3.1.3) | **Yes** — the direction of the spread was not planned |
| 21 | **Wave 3 did not apply the screening exclusion.** The two screening items (history of spinal surgery; current musculoskeletal rehabilitation) were administered in all three waves, but only Waves 1 and 2 excluded on them; Wave 3 flagged and retained them (28 of 425 responses, 6.6%, were screening-positive) | Wave 3 confirmatory fit (§3.1.3); not the paired H9 analysis (§4.5 limitation 2) | No (rule-set decision made before Wave 3) |

**Notes to Table S5.**

- ⋆ Deviations 10 and 11 are the only two that affected item reduction. Deviation 10 changed the primary structural model and led to three items being excluded (Q18, Q22, Q28); deviation 11 records that the preregistered item-reduction rule never triggered and that the three items were nevertheless excluded on construct-level grounds.

- Items 14–18 are the deviations that were decided after the data had been seen: removal of two abandoned questionnaires; the choice of SD in the SEM formula; the key-level (rather than code-level) reading of the duplicate-code rule; the response format and clustering of the invariance models; and the Wave 1 pain-item recoding. Item 20 is included in that list as well. Item 19 records the pre-registration documentation and states what it can and cannot establish.

- The cleaning rules were not changed post hoc: the Wave 1–2 cleaning cascade was applied as registered, and Wave 3 used a separate, separately frozen rule set (deviation 12).

- “Post hoc” for items 10 and 11 follows the manuscript’s own wording (deviation 10 describes the structural evidence as “a post hoc structural finding in a second sample”; deviation 11 is an extension of the reduction rule decided on Wave 1 data, before Wave 2).

#### Table S6. Test–retest agreement of every measure carried in the retest administration (74 matched pairs, median interval 14 days, all from the same questionnaire).

This is the full version of the retest comparison table the main text cites as Table S6 (a three-row extract of it is Table S16): it adds the measure type, the occasion means and standard deviations, the agreement of the categorical measures (S6a) and the known-truth anchors (S6b).

| Measure | Type | $n$ | ICC | 95% CI | First-test M | First-test SD | Retest M | Retest SD |
|---|---|---|---|---|---|---|---|---|
| **PHL-14 total score (14 items, instrument under validation)** | ICC | 74 | **.492** | [.297, .648] | 5.24 | 0.97 | 5.22 | 1.03 |
| — Cognitive–awareness (8 items) | ICC | 74 | .390 | [.178, .567] | 5.46 | 1.09 | 5.37 | 1.04 |
| — Behavioural self-regulation (6 items) | ICC | 74 | .552 | [.372, .693] | 4.94 | 1.05 | 5.02 | 1.18 |
| **HLS-EU-Q16 total (established comparator; complete responders)** | ICC | 60 | **.414** | [.179, .604] | 14.56 | 2.46 | 14.23 | 3.61 |
| **PHL-14 on the same HLS-complete subset (for paired comparison)** | ICC | 60 | **.466** | [.242, .643] | 5.35 | 0.88 | 5.25 | 1.00 |
| NRS pain intensity (mean of 3 sites) | ICC | 74 | .678 | [.533, .784] | 1.53 | 1.61 | 1.43 | 1.75 |
| NRS neck/shoulder | ICC | 74 | .539 | [.357, .682] | 1.96 | 1.92 | 1.69 | 1.89 |
| NRS upper back | ICC | 74 | .611 | [.446, .736] | 1.05 | 1.43 | 1.15 | 1.69 |
| NRS lower back | ICC | 74 | .712 | [.579, .809] | 1.57 | 2.05 | 1.45 | 2.18 |
| NMQ 12-month body-region count (0–5) | ICC | 72 | .447 | [.240, .614] | 1.05 | 1.52 | 0.97 | 1.72 |
| NMQ 7-day body-region count (0–5) | ICC | 70 | .362 | [.146, .546] | 0.60 | 0.99 | 0.29 | 0.78 |
| Screen time (1–6, ordinal) | ICC | 74 | .591 | [.420, .721] | 3.92 | 0.93 | 3.86 | 1.09 |
| Exercise frequency (1–4, ordinal) | ICC | 74 | .323 | [.111, .509] | 2.72 | 0.87 | 2.45 | 0.86 |
| Height, cm (free text, cleaned) | ICC | 73 | .860 | [.786, .910] | 167.62 | 8.28 | 168.46 | 8.60 |
| Weight, kg (free text, cleaned) | ICC | 72 | .747 | [.624, .834] | 67.89 | 27.42 | 69.39 | 27.60 |
| BMI | ICC | 71 | .680 | [.532, .788] | 23.85 | 7.98 | 24.15 | 8.32 |
| Age (known-truth anchor) | ICC | 72 | .363 | [.146, .547] | 18.67 | 0.83 | 18.82 | 1.44 |

#### S6a. Agreement of categorical measures (kappa)

| Measure | Exact agreement | Kappa |
| --- | --- | --- |
| Sex | 93.2% | .832 |
| Year of study | 87.8% | .692 |
| Screen time | 50.0% | weighted $\kappa = .457$ |
| Exercise frequency | 45.9% | weighted $\kappa = .266$ |

#### S6b. Known-truth anchors (physically cannot change within two weeks)

| Anchor variable | Exact agreement | Note |
| --- | --- | --- |
| Age | 57/72 (79.2%) | ICC = 0.363 given only for reference — SD is 0.83, so ICC is a poor index for age (1 year $\approx$ 1.2 SD) |
| Sex | 69/74 (93.2%) | — |
| Year of study | 65/74 (87.8%) | |

**Notes to Table S6.**

- HLS-EU-Q16 is an established (mature) general health literacy instrument, co-administered on both

occasions; $n = 60$ is the number of pairs in which HLS-EU-Q16 was complete on both occasions (at least one side was incomplete in 14 pairs; some respondents omitted the whole 16-item block, so partial scoring was not possible).

- On those same 60 pairs the PHL-14 achieved ICC = .466 [.242, .643]. Paired difference

(HLS − PHL) = $-0.052$; bootstrap 95% CI = $[-0.396, +0.284]$ (2000 resamples), spanning zero $\rightarrow$ we cannot claim that the established instrument was more stable.

- PHL-14 ranked 10th of the 17 measures listed in the main table (ordered by ICC, high to low).

- Ceiling / restriction-of-range mechanism. Spearman correlation between first-test SD and ICC across

all 17 measures = $+.699$; removing the three physical measures (height/weight/BMI) reduces it to $+.473$ (14 measures) and removing age as well to $+.374$. The correlation is therefore carried largely by the physical measurements and is reported descriptively, not as a mechanism test.

- ICC/$\alpha$. PHL-14: $\alpha = .930$ (Wave 2 full sample), ICC = .492 $\rightarrow$ ICC/$\alpha$ = 0.53. HLS-EU-Q16 (same 74

respondents, dichotomous scoring): $\alpha = .888$, ICC = .414 $\rightarrow$ ICC/$\alpha$ = 0.47. Both instruments retained only about half of their internally reliable variance over two weeks.

- Administration-quality floor. Even items that cannot change within two weeks were answered

inconsistently by roughly one respondent in five on age (79.2% exact agreement) and one in eight on year of study (87.8%) $\rightarrow$ this background noise must be taken into account when interpreting the low PHL-14 ICC.

### Text S1. Item response theory analysis of the ceiling, and measurement invariance by major type

This text carries two blocks of full detail that the main text only summarises: the specification and results of the graded response model (§3.2; exploratory, supporting no preregistered hypothesis, parameters in Table S2 with Figure 4), and the measurement invariance analysis across major type (§3.3, Table S14).

**Methods.** Exploratory item response theory analysis (§3.2). The IRT analysis is exploratory and supports no preregistered hypothesis; it was carried out to quantify how much measurement information is lost to the ceiling. A unidimensional Samejima graded response model (logistic link) was fitted to the 14 items by marginal maximum likelihood (EM) with an assumed standard normal latent distribution, $\theta \sim \mathrm{N}(0, 1)$, using `mirt` 1.49. Integration used the package default grid for a unidimensional model: 61 equally spaced quadrature points over $\theta \in [-6, 6]$ (spacing 0.2), weighted by the standard normal density. Because the item parameters of a seven-category model are sensitive to the accuracy of this integration, the model was refitted with 21, 41, 61, 81 and 121 points: the largest absolute change in any discrimination was 0.32 between 21 and 61 points, 0.008 between 41 and 61, and 0.0001 between 61 and 81 (change in log-likelihood 10.34, 0.04 and $< 0.001$ respectively), so 61 points were treated as converged. Standard errors of the discriminations were taken from the observed information matrix as approximated by the Oakes identity; standard errors of the thresholds were obtained from the same $98 \times 98$ covariance matrix by the delta method using b_j = −d_j/a. Model fit was evaluated with the C2 statistic [34], which collapses only the bivariate margins and is the appropriate limited-information statistic for polytomous items; the more fully collapsed M2* statistic [35] is also reported but had only 7 degrees of freedom and therefore cannot serve as the primary test. Item fit was evaluated with the S-X2 statistic [31] with Benjamini–Hochberg correction across the 14 items. Person fit was summarised with the outfit and infit mean squares and their standardised $z$ statistics; the conventional acceptable band is 0.70–1.33. Test information was evaluated on a grid from $-4$ to $+4$ in steps of 0.05 and conditional reliability was defined as $rel(\theta) = I(\theta)/[1 + I(\theta)]$. Person locations $\hat{\theta}$ were estimated by expected a posteriori (EAP). Because these data are clustered within 309 teaching classes, the model-based standard errors of the discriminations were also checked against a cluster bootstrap in which whole classes were resampled with replacement (B = 200) and the model refitted each time; the limited-information and person-fit statistics themselves are not cluster-corrected, which is stated as a limitation. Where a response category was endorsed by very few respondents, the thresholds it supports are reported with their standard errors and the number of respondents behind them. As an external anchor we compared the rank order of the 14 discriminations with that of an independent Mplus solution; that solution used a logit link and its parameters are not on a comparable metric, and the comparison is therefore reported as a rank correlation only (§3.2). The implementation details of a self-written estimator (analytic gradient checked against numerical derivatives) are reported in the supplementary materials and are not used here.

**Results.** Item response theory analysis of the ceiling. To quantify how much of the scale's information is lost to the ceiling, a unidimensional Samejima graded response model (logistic link, seven categories) was fitted to the 14 items by marginal maximum likelihood with $\theta \sim \mathrm{N}(0, 1)$, using `mirt` 1.49 with 61 quadrature points on a $\theta \in [-6, 6]$ grid (§2.9). The parameters were insensitive to the number of quadrature points: the largest change in any discrimination was 0.0001 between 61 and 81 points and 0.008 between 41 and 61 points (21 points would have been insufficient). Discriminations ranged from 1.43 to 4.10 (*SE* 0.12–0.25) and separated by item content: cognitive items 1.43–2.05 ($n = 5$), awareness items 1.94–2.80 ($n = 3$), behavioural items 3.19–4.10 ($n = 6$). The four lowest were COG-04 (1.43), COG-01 (1.65), COG-05 (1.75) and AWA-02 (1.94) — three of the four were cognitive items, so the discrimination ranking does not cleanly follow the item content, and no claim is made that “the knowledge items” are least discriminating. Because the model-based standard errors assume independent observations, they were checked against a cluster bootstrap that resampled whole teaching classes (B = 200): the cluster-robust standard errors were 1.13 to 1.37 times larger (median 1.27), in line with the modest class-level ICC of .111, and every discrimination remained well above 1 under either interval (lowest lower bound 1.17).

The threshold for the top category (the difficulty of reaching category 7) had a median of 0.56 (range $-0.48$ to 1.20). It was negative for four items, but its 95% confidence interval lay entirely below zero for only one (COG-01, $-0.48$ $[-0.61, -0.35]$); we therefore report the median, the range and the confidence intervals rather than treating a negative point estimate as a finding. Categories 1 and 2 together accounted for only 2.5% of responses, whereas category 7 accounted for 34.2%. Several of the thresholds at the bottom of the scale rest on almost no respondents (category 2 was chosen by a single respondent on COG-05, and six item × category cells held fewer than five respondents), so the low-end thresholds are imprecisely estimated (*SE* up to 0.37) and are not interpreted.

Test information peaked at 33.1 ($\theta = -2.10$) and fell to 20.1 at $\theta = +1.0$ (conditional reliability .953), 6.7 at $\theta = +1.5$ (.871) and 2.0 at $\theta = +2.0$ (.666); conditional reliability stayed at or above .90 up to $\theta \approx +1.35$, a region holding 86.5% of respondents. The $\theta \geq +1.0$ region — where 18.1% of respondents lay — carried only 4.6% of the test information actually delivered to this sample (5.9% when the information function is weighted by the assumed standard normal prior; 7.2% if grid points are weighted equally instead of by respondents — the weighting must be stated because the three figures differ).

Fit of the graded response model was imperfect. The C2 limited-information statistic (collapsing only the bivariate margins) gave $\text{*M*}_2 = 1367.3$, df = 77, $p < .001$, RMSEA = .149 [90% CI .142–.156], SRMSR = .115, CFI = .927, TLI = .914; the fully collapsed M2* statistic gave $\text{*M*}_2 = 65.6$ with only 7 degrees of freedom and could not serve as the primary test. Item-level S-X2 was significant for 5 of 14 items after Benjamini–Hochberg correction. Person fit was predominantly under-dispersed: median outfit 0.62, with 56.1% of respondents below 0.70, only 24.7% inside the conventional 0.70–1.33 band and 19.3% above 1.33 ($|z| > 2$ for 18.5%). The unidimensional graded response model thus reproduces the item-pair margins imperfectly and predicts more within-person variability than was observed — what one expects when a large share of responses is compressed at the top category. The rank order of the discriminations agreed with an independent Mplus solution (Spearman $\rho = 1.00$), but that solution used a logit link and its parameters are not on a comparable metric, so the agreement is at the level of rank order only; it is not an independent verification. The scale therefore discriminates adequately in the lower and middle range but loses precision near the ceiling. The graded response model fits the item-pair margins poorly (C2 RMSEA .149) and person fit is predominantly under-dispersed, so these information figures should be read as an upper bound on what the unidimensional model implies rather than as a precise estimate; the ceiling is one plausible contributor to the low retest ICC reported in §3.5, but the data cannot show that it is the cause.

**Item-level DIF: design qualifications, the DIF-purified check, and the by-sex sequence (moved from §3.3).** Two features of the DIF design should be kept in mind. The analysis used the 757 Wave 2 respondents with complete data (182 sports, 575 non-sports); the matching variable is the observed total score, which assumes that the total score is an adequate proxy for the latent trait — an assumption that the ceiling and the imperfect unidimensional fit in §3.2 both qualify; and the Wave 2-versus-Wave 3 comparison reported in §3.9 uses two non-independent groups, because Wave 3 was recruited from Wave 2.

The DIF-purified check. Dropping all seven DIF items leaves a seven-item total that correlates $r = .964$ with the 14-item total ($\alpha = .869$), and the sports–non-sports difference falls only from $d = .498$ to .439; the seven DIF items alone give $d = .519$ (Table S8). The purified score is a post hoc construction and is not proposed for use.

The by-sex sequence. The invariance model was re-estimated with sex as the grouping variable on the same five-category collapsed format: configural CFI = .967, metric CFI = .977 ($\Delta$CFI = +.010) and scalar CFI = .970 ($\Delta$CFI = $-.008$), so the a priori criterion of $\Delta$CFI $\geq -.010$ was met for both steps, subject to the same three caveats as in the main text. Item-level DIF by sex was present on 5 of 14 items (COG-03, COG-04, BEH-02, BEH-03, BEH-05; |b| = .39–.50, odds ratios 0.61–1.49), and one item (BEH-02) showed non-uniform DIF. Five items carry uniform DIF under both groupings — COG-03, COG-04, BEH-02, BEH-03 and BEH-05 — including BEH-05, the single item that draws on *access* in Table S9; the two screens were run and are reported separately, and their overlap means the item-level incomparability is concentrated in the same few items rather than distributed.

#### Measurement invariance across sports and non-sports majors (full detail for main-text §3.3)

Because some response categories were empty in the sports subgroup (fewer than five sports-major respondents used the two lowest options on four items), categories 1–3 were collapsed into a single category before invariance testing; the same recoding was applied to both groups. The invariance models in Table S14 therefore refer to a five-category response format, not to the seven-category format used in the main analysis; the collapse was applied preventively to both groups and produced no empty cells in either.

The model-fit table for this section is **Table S14** in the supplementary tables; the qualifications below refer to it.

Both $\Delta$CFI values met the $\geq -.010$ criterion of Cheung and Rensvold [27]. Three qualifications belong with this table. First, the configural baseline was itself poor (RMSEA $= .128$), and a $\Delta$CFI criterion is weak evidence when the baseline does not fit; the invariance verdict therefore rests on the combination of $\Delta$CFI and the continuous-metric check below. Second, a supplementary test treating items as continuous (robust ML) gave the same conclusion, and its cluster-robust version (`cluster = teaching class`, 309 clusters) gave $\Delta$CFI $= -.0037$ (metric) and $-.0096$ (scalar) — the latter sits essentially on the $-.010$ boundary. Third, the ordinal (five-category) invariance models could not be estimated with clustering: lavaan does not support categorical data with clustered standard errors, and the corresponding Mplus job with `TYPE = COMPLEX` did not produce output (§2.10). Scalar invariance therefore held only provisionally ($\Delta$CFI $-.009$ against a $-.010$ threshold, on a collapsed five-category response format, unclustered for the categorical models; the separate cluster-robust continuous-metric check gave $-.0096$), which permits comparison of total PHL scores between sports and non-sports majors provisionally and at the total-score level only.

**Disattenuation readings for H3 and the three-factor ordinal model (moved from §2.9 item 1(b)).** Which reliability enters the attenuation correction is not settled, and the readings differ widely: the two-week ICCs of both instruments (.492, .414) give about .90 for H3 ($r = .408$); the PHL-14's $\alpha$ with the HLS-EU-Q16's ICC gives about .66; both $\alpha$s (.930, .888) give about .45. They differ because the two-week ICCs carry the occasion-specific component of §3.5, which a single-occasion score does not have. A model-based estimate avoids the choice: a three-factor ordinal model ($n = 658$; CFI $= .985$, RMSEA $= .040$; Supplementary Table S11) puts the latent correlation with general health literacy at .506 [.421, .590] and .515 [.431, .599], or .531 with the PHL-14 items collapsed to one factor, and .634 [.593, .675] / .619 [.579, .658] with the HLS-EU-Q16 items kept at their four response categories — the least favourable of these variants, which we report as such. It corrects item-level measurement error only, so it is the reading that matches a cross-sectional association: on it the two instruments share about a quarter of their variance.

**The scaled-difference arithmetic behind the $\chi^2$ comparison in §3.1.2 (moved from the main text).** $\Delta$CFI and $\Delta$RMSEA are the differences between rows 3 and 4 of Table 3, whereas $\Delta\chi^2(1)$ is the Satorra (2000) scaled-difference test returned by lavaan's `lavTestLRT` for those same two unclustered models; the two unscaled $\chi^2$ statistics that enter that test (763.25 and 1339.73) are therefore not the scaled values printed in the table and cannot be subtracted from them. The cluster-robust counterpart reported in the main text reproduces row 1 of Table 3 ($\chi^2 = 1117.29$, df $= 76$, CFI $= .936$, TLI $= .923$) and gives $\chi^2 = 1671.06$, df $= 77$, CFI $= .902$, TLI $= .884$, RMSEA $= .165$ [.158, .172], SRMR $= .057$ for the one-factor model — now entered as row 7 of Table 3. As with the lavaan pair, that difference is not the arithmetic difference of the two $\chi^2$ values printed beside it ($1117.29 - 1671.06 = -553.77$): it is a scaled difference statistic in its own right. The two difference statistics also come from different estimators — Satorra's scaled difference on the unclustered lavaan models for 305.31, and DIFFTEST under `TYPE = COMPLEX` on the clustered models for 222.42 — so they are not on a common scale and should not be compared with one another; both point the same way.

**Layer 2 analyses moved from §3.4 (interpretive supplements; not preregistered).** The covariate-adjusted associations are Layer 2: they bear on how far the H7 difference reaches, not on whether H7 was met.

**Covariate adjustment (Layer 2, interpretive, not preregistered).** The major-type difference is not robust to adjustment. In a linear model that adds sex, grade, screen time and exercise frequency, the sports–non-sports coefficient falls from $+0.47$ to $+0.03$ points (cluster-robust SE 0.10, $t = 0.31$, $p = .75$, $n = 756$); what carries the difference instead is sex ($-0.14$), grade ($+0.23$), screen time ($-0.15$) and exercise frequency ($+0.21$) (Supplementary Table S12). H7 stands as registered, because its criterion is the zero-order comparison and the preregistered analyses are reported as run; what the adjustment shows is that the difference should not be read as an effect of major type. The same adjustment leaves H5 essentially unchanged: the partial correlation is $-.210$ [$-.278$, $-.141$] against a zero-order $-.217$, and the partial rank correlation with pain-site count is $-.174$ against $-.176$ (Supplementary Table S12). H3 was not adjusted: at .408 against a preregistered threshold of .400, an adjusted value would obscure rather than inform how marginal that pass is.

**Exploratory correlates collected in Wave 2 but previously unused (§3.9, Layer 3).** Three variables were administered in Wave 2 and had entered only the retest-agreement table (Table S6): self-reported daily screen time (ordinal 1–6), exercise frequency (ordinal 1–4) and the 12-month frame of the NMQ. Because §4.4 names screen time as an example of a cross-sectional association study, and because the preregistered H5 criterion used only the 7-day NMQ frame, we report them here as descriptive correlates, unadjusted and with no preregistered hypothesis attached. Screen time correlated (Spearman) $-.185$ $[-.260, -.115]$ with the PHL-14 total ($n = 781$; $-.125$ with cognitive–awareness and $-.235$ with behavioural self-regulation); exercise frequency $+.249$ $[+.169, +.324]$; and the 12-month pain-site count $-.238$ $[-.303, -.171]$ ($n = 747$). All three are of the same order as the 7-day and NRS criteria, and none should be read as a validity coefficient: they were not preregistered, they are unadjusted for multiplicity, and they are attenuated as set out in §2.9 item 1(b).

**PHL-14 scores by sex.** Alongside the invariance and DIF analyses by sex (§3.3), men scored higher than women on the PHL-14 total ($n = 779$ with a reported sex — 292 men and 487 women; the 756 of Table S10 is the listwise CFA sample, which drops 23 respondents with an incomplete item set; 5.72 vs 5.41; Welch $t(561) = 4.28$, $p < .001$, $d = .33$; cluster-robust $b = -0.31$, SE 0.09, $t = -3.63$, $p < .001$) and on both factors (cognitive–awareness $d = .23$; behavioural self-regulation $d = .39$). The comparison is licensed only to the extent the invariance test licenses it — total score, five-category collapsed format, provisionally — and the uniform DIF on 5 of 14 items (§3.3) means it should be read as a difference in overall level, not item by item. Sex composition differed across the two waves (81.2% female in Wave 1, 62.5% in Wave 2), so this difference does not account for the cross-wave replication.

**The criteria for fitness for use, items 2–4 (moved from §2.9).**

1. Any use that requires stability over time — detecting individual change, using an individual score for assessment or screening, or comparing group means across occasions — additionally requires the criterion above.

2. $SDC_{95} = 1.96 \times \sqrt{2} \times SEM$ is reported as an auxiliary quantity. Because $SDC_{95} = 2.77 \times SEM$, “$SDC_{95}$ exceeding the observed SD” is not independent evidence of individual-level unsuitability — it is equivalent to an ICC below about .87 — so the ICC criterion is the primary one.

3. $SDC_{95}$ should properly be compared with a minimal important change (MIC); none is available for postural health literacy, so that comparison is not attempted.

**Detection thresholds moved from §2.9.** The smallest effects each test could detect at 80% power ($\alpha = .05$, two-tailed): $r \approx .11$ for the convergent correlation ($n = 658$) and $r \approx .10$ for the two criterion correlations ($n = 755$ and 711); $d \approx .24$ for the known-groups comparison ($n = 182$ versus 575); and $\Delta R^2 \approx .014$ and .015 for the two incremental-validity models ($n = 656$ and 617). These are properties of the design rather than of the observed effects.

**Analytic-policy detail moved from §2.9 (multiplicity, clustering, exploratory IRT).**

**Multiplicity.** Only two analyses were multiplicity-corrected: the item-level DIF screen (Benjamini–Hochberg $q$; §3.3) and the S-X2 item fit [31] (§3.2). All other significance tests are unadjusted — including the exploratory correlates added after the analysis had been closed (screen time, exercise frequency, 12-month pain sites, the by-sex mean comparison), which are descriptive (§3.4, §3.9). Of the 14 item-level $F$ tests of the retest ICCs (§3.5), 13 were nominally significant at $\alpha = .05$ and 10 under Bonferroni ($\alpha = .0036$); the exception was the item with the lowest two-week agreement (ICC .154). Analysis provenance is in §3.9.

**Clustering.** Cluster-robust standard errors were required for the CFA models, the invariance tests and the H3/H5/H6/H7 analyses whenever the class-level ICC exceeded .05. In the event the primary CFA models used `TYPE = COMPLEX`, and an exploratory H6 model plus a supplementary H3/H5/H7 set were estimated with cluster-robust standard errors (§3.4, §3.9); the primary H3/H5/H7 estimates and the invariance models are unclustered, as originally run. Both versions are reported and lead to the same conclusions (§2.10; deviations 3 and 17 in Table S5). Internal consistency was evaluated with $\alpha$ and McDonald’s $\omega$; for the bifactor model $\omega_h$, $\omega_{hs}$, ECV and PUC were computed. Correlations are reported with Fisher $z$ 95% confidence intervals; hierarchical regression tested incremental validity (Step 1 HLS-EU-Q16; Step 2 the two PHL factor scores); known-groups comparisons used Welch's $t$ tests with Cohen's $d$.

**Exploratory item response theory analysis.** Reported in Supplementary Text S1: it is exploratory, supports no preregistered hypothesis, and its full specification (estimator, quadrature convergence, standard errors, fit criteria, definition of conditional reliability) is given there.

**Criterion-measure and clustering detail moved from §2.8 and §3.4.**

**General health literacy.** The 16-item short form of the European Health Literacy Survey (HLS-EU-Q16) was administered in the Chinese version reported by Lin et al. [28]. Items were dichotomously scored (very easy / easy = 1; difficult / very difficult = 0; “don't know / refused” = missing), yielding a total score of 0–16. The validation sample for this Chinese version comprised 192 community-dwelling adults aged 18–81; the present study is, to our knowledge, its first use in a university sample.

**Musculoskeletal pain.** The Chinese version of the Nordic Musculoskeletal Questionnaire (NMQ [29]; Chinese adaptation [30]) was administered for five body regions (neck, shoulder, upper back, lower back, wrist/hand) over two time frames (past 12 months; past 7 days), yielding a pain-site count of 0–5 for each frame. An anatomical figure with labelled demarcation lines was provided. A limitation of the Chinese NMQ adaptation should be noted: its reported reliability rests on a 1-week retest in 120 nurses ($\kappa$ 0.72–1.00) rather than a full psychometric validation in students [30]; the criterion analyses in §3.4 therefore rest on a measure whose measurement properties in this population are not established.

**Pain intensity.** Three single-item 0–10 numerical rating scales (NRS) assessed the worst pain in the past 7 days in the neck/shoulder, upper back, and lower back. The mean of the three sites served as the composite pain-intensity score. The 7-day frame was chosen to align with the NMQ and to avoid the floor effect anticipated for a “current pain” frame in a student sample.

**Cluster-robust sensitivity.** Because the class-level ICC for the total score was .111, the protocol required cluster-robust inference for these analyses. The primary estimates below are unclustered (§2.10); the cluster-robust versions (whole-class bootstrap, 2,000 resamples, or a cluster-robust covariance matrix) were: H3 $r = .409$, 95% CI .338–.477 ($n = 676$, 289 classes); H5 $r(\text{NRS}) = -.222$, CI $-.291$ to $-.149$ ($n = 778$); $\rho(\text{NMQ}) = -.177$, CI $-.250$ to $-.110$; H7 sports–non-sports difference $b = +0.46$, cluster-robust SE 0.10, $t = 4.51$, df = 315, $p < .001$ (versus Welch $t = 5.77$). All conclusions are unchanged, though the H7 $t$ statistic falls by about a fifth.

### Text S2. Recomputation of the bifactor indices

The four bifactor indices reported in §3.1.4 ($\omega_h$, $\omega_{hs}$ under two denominator conventions, ECV and PUC) are recomputed from the standardised bifactor loadings by a single script, archived with the analysis code in the Figshare deposit. The script prints, for the 14 items: $\omega_h = 0.867$; $\omega_{hs}$ with the total subscale variance in the denominator = 0.201 (cognitive–awareness, 8 items) and 0.132 (behavioural self-regulation, 6 items); with only the subscale-specific variance in the denominator = 0.727 and 0.745; ECV = 0.783; and PUC = 48/91 = 0.527 (43 of the 91 item pairs are contaminated by sharing a specific factor). The figure .857 is not PUC: it is the proportion of items whose general loading exceeds their specific loading (12/14).

**Identification and convergence of the bifactor solution (moved from §3.1.4).** A caveat: with `TYPE = COMPLEX` the bifactor model did not identify in Mplus — the run reported that the standard errors could not be computed, named the specific-factor loading of BEH-06 (item 14) on the behavioural factor as the offending parameter, and returned a condition number of $0.332 \times 10^{-11}$ — so the bifactor indices below come from the unclustered lavaan solution and should be read as indexing the same structure rather than as a clustered comparison. For the unclustered lavaan solution the indices are in fact computed from, the condition number of the parameter covariance matrix was 19,900 with no negative eigenvalues — well short of the 1,000,000 conventionally taken to signal severe ill-conditioning, though a condition number of that size still inflates the standard error of the weakest parameter roughly $\surd(19{,}900) \approx 140$-fold, which is a further reason to read the four indices below as descriptive of this solution rather than as precise estimates — but two standardised loadings are near zero (AWA-02, item 7, on the cognitive–awareness specific factor, .019; BEH-01, item 9, on the behavioural specific factor, .036), which is the same degeneracy the clustered run flagged. Figure 2 plots the two loadings of every item. Bifactor indices were computed as defined by Rodriguez, Reise and Haviland [33]:

**Labelling conventions for the specific-factor indices (moved from §3.1.4).** Two labelling conventions are in circulation for the specific-factor indices, so both values are given: with the total subscale-score variance in the denominator, $\omega_{hs}$ is .201 and .132; with only the subscale-specific variance in the denominator (i.e. the general factor's contribution removed), it is .727 and .745. The .201/.132 figures are the ones that answer the substantive question — how much of a subscale score is attributable to its specific factor — and they show that the two specific factors carry a small share of subscale variance. The figure .857 is not PUC: it is the proportion of items whose general loading exceeds their specific loading (12/14); the PUC is .527. All four indices are recomputed from the standardised bifactor loadings by a single script, deposited with the data (Supplementary Text S2 / Figshare deposit), so that each figure can be reproduced line by line.

#### Table S7. Analysis provenance: preregistered, interpretive and exploratory

Three layers are distinguished so that the preregistered status of each result is unambiguous.

**Layer 1 — Preregistered confirmatory results.** H1 (structural validity), H2 (internal consistency), H3 (convergent validity), H5 (criterion-related validity), H6 (incremental validity), H7 (known groups), H9 (test–retest reliability). These are reported in §3.1–§3.5 and summarised in §3.8. H9 was not supported.

**Layer 2 — Interpretive supplements to the preregistered results (not preregistered).** These were undertaken *after* seeing the results, in order to determine what a preregistered result means or how far it reaches — they did not test new hypotheses. They were not planned in advance. Most bear on H9; the others bear on H3, H5 and H7 (the latent-correlation model in §2.9 item 1(b); the covariate-adjusted analyses in §3.4).

| Analysis | Main finding | Location |
| --- | --- | --- |
| **Internal comparator** | An established general health literacy measure (HLS-EU-Q16) co-administered to the same respondents gave ICC = **.414** (n = 60), numerically lower than the PHL-14 (.492); on the same 60 pairs the PHL-14 gave .466, so the difference ($-.052$) had a bootstrap CI spanning zero. ICC/$\alpha$ ratios were near-identical (.53 vs .47). | §3.5, Table S6 |
| **ICC/$\alpha$ ratio** | Internal consistency indexes the non-transient part of the variance; the ratio (.53 for the PHL-14) shows how much of it survives two weeks. | §3.5 |
| **$SDC_{95}$ against the observed SD** | SEM = 0.71, $SDC_{95}$ = 1.98 against an observed SD of 0.97. Note that $SDC_{95}$ = 2.77 × SEM, so this is **not independent evidence**: it is equivalent to an ICC below about .87. | §3.5, §4.4 |
| **DIF by major type** | Uniform DIF on **7 of 14 items** ($\lvert b \rvert$ = 0.39–0.82, OR 0.51–2.26); no non-uniform DIF. Decides the scope of group comparisons, hence Layer 2 rather than Layer 3. | §3.3 |
| **Anchors that cannot change in two weeks** | Year of study 87.8% exact agreement ($\kappa = .692$); sex 93.2% ($\kappa = .832$); age 79.2%. | §3.5 |
| **Invariance and DIF by sex** | Same sequence as by major type, on the same five-category collapsed format: configural CFI .967 → metric .977 (ΔCFI **+.010**) → scalar .970 (ΔCFI **−.008**), both criterion steps met. Uniform DIF on **5 of 14 items** (COG-03, COG-04, BEH-02, BEH-03, BEH-05; $\lvert b \rvert$ .39–.50, OR 0.61–1.49) and non-uniform DIF on 1 (BEH-02). Sex is therefore not a cleaner grouping variable than major type. Decides the scope of group comparisons, hence Layer 2 rather than Layer 3. | §3.3, Table S10 |

| Analysis | Main finding | Location |
|---|---|---|
| **Latent correlation with general health literacy (H3)** | A three-factor ordinal model (cognitive–awareness, behavioural self-regulation, HLS-EU-Q16; WLSMV, unclustered, $n = 658$, CFI .985, RMSEA .040) gives latent correlations of **.506** [.421, .590] and **.515** [.431, .599] between the two PHL factors and the HLS-EU-Q16 factor (.531 with the PHL items collapsed to one factor). This models **item-level** measurement error only and therefore does not involve the occasion-to-occasion component that the two-week ICCs (§4.2) carry. It is the reading reported in §2.9 item 1(b). **It does not change the preregistered verdict on H3.** Specification, fit and the full latent correlation matrix are in **Supplementary Table S11**. | §2.9 item 1(b), §3.4, Table S11 |
| **Covariate-adjusted H5 and H7** *(Layer 2, added after the Wave 2 analysis was closed)* | H5 is robust (zero-order $-.217 \rightarrow$ partial $-.210$ $[-.278, -.141]$, $n = 753$; rank $-.176 \rightarrow -.174$, $n = 709$). H7 is **not** robust: with sex, grade, screen time and exercise frequency added, the sports–non-sports coefficient falls from $+0.47$ to $+0.03$ (cluster-robust SE 0.10, $t = 0.31$, $p = .75$, $n = 756$). H7 stands on its preregistered zero-order criterion; the difference is not attributable to major type. H3 was not adjusted. | §3.4, Table S12 |

#### Layer 3 — Exploratory analyses (not preregistered; none of them carries the verdict on a preregistered hypothesis — the verdicts in Table 7 rest on the Layer 1 analyses alone).

| Analysis | Main finding | Location |
|---|---|---|
| **IRT (graded response model, mirt)** | Test information concentrated at $\theta \leq +1.35$ (conditional reliability $\geq .90$ for **86.5%** of respondents); the $\theta \geq +1.0$ region held 18.1% of respondents but drew only **4.6%** of the information actually delivered (5.9% under the prior); threshold for the top category median 0.56. | §3.2; Table S2 |
| **Ceiling mechanism** | Ceiling **compresses between-person variance** rather than destabilising responses: mean $\lvert\Delta\rvert$ 0.73/0.75/0.71 across thirds of baseline; 0.58 among those scoring $\geq 6.5$; across the 17 measures administered, between-person SD correlated with ICC ($\rho = .699$), a correlation driven largely by the three physical measurements (height, weight, BMI) and falling to $\rho = .473$ without them when they are excluded. | §3.2, §3.5 |
| **Three-way variance decomposition** | person $\times$ occasion (0.459) $\approx$ between-person (0.480); item-level error projected onto the 14-item mean only 0.063 $\rightarrow$ about **88%** of the composite's error variance is occasion-specific movement of the whole self-rating (*transient error*). | §3.5 |
| **Wave 2 vs Wave 3 invariance** | Scalar invariance held ($\Delta$CFI $= -.0006$; n = 1,129); the two groups are not independent. | §3.1.3 |
| **Code-collision calibration** | Using Wave 1 $\cap$ Wave 3 as a near-pure collision control (a respondent present in all three administrations would appear in it; main text §3.7), sex agreement among incidental matches was 54.2% (chance 47.6%). Applying the worst case (genuine pairs agreeing on sex 100% of the time) to the observed 93.2% in the 74 pairs puts the collision share at $\leq$17%, i.e. **at most about 12 of the 74 pairs** could be incidental collisions. | §3.5 |
| **DIF-purified total** | Removing the 7 uniform-DIF items leaves a 7-item total correlating .964 with the 14-item total ($\alpha = .869$) and the known-groups difference falls only from $d = .498$ to .439 (the 7 DIF items alone: .519). | Table S8; §3.3 |
| **Pairing-error bound and simulation** | Agreement on sex (93.2% vs 59.9% chance from these pairs' own marginals) caps mismatched pairs at $\approx$17% ($\approx$12 of 74); at that ceiling the reliability implied by .492 is $\approx$.59, and reaching .70 would require $\approx$30% mismatched pairs ($\approx$22 of 74). A Monte-Carlo check gives a median observed ICC of .58 at $\rho = .70$ and $f = 16.8\%$, and $\mathrm{P}(\mathrm{ICC} \leq .492) = .17$. | Text S3; §3.5 |
| **H6 cross-wave comparison** | The two factors could not be distinguished from each other within either wave ($p = .167$ / $.323$); the between-wave difference in that contrast was non-significant (bootstrap 95% CI $-0.880$ to $+0.106$). | §3.4 |

| Analysis | Main finding | Location |
|---|---|---|
| **Screen time as a criterion** *(Layer 3, added after the Wave 2 analysis was closed)* | Self-reported daily screen time (ordinal 1–6), collected in Wave 2 and previously used only as a retest-agreement indicator: Spearman $\mathbf{-.185}$ $[-.260, -.115]$ with the PHL-14 total ($n = 781$), $-.125$ ($-.195$, $-.051$) cognitive–awareness, $-.235$ ($-.309$, $-.164$) behavioural self-regulation. Direction was not preregistered. | §3.4 |
| **Exercise frequency and 12-month pain sites** *(Layer 3, added after the Wave 2 analysis was closed)* | Exercise frequency (ordinal 1–4): Spearman $\mathbf{+.249}$ $[+.169, +.324]$ ($n = 781$). NMQ 12-month pain-site count (the preregistered H5 criterion used the **7-day** frame): Spearman $\mathbf{-.238}$ $[-.303, -.171]$ ($n = 747$). Both were collected in Wave 2 but had entered no criterion analysis. | §3.4 |
| **PHL-14 score by sex** *(Layer 3, added after the Wave 2 analysis was closed)* | Men scored higher than women: total 5.72 vs 5.41, Welch $t(561) = 4.28$, $p < .001$, $\boldsymbol{d = .325}$ (cluster-robust $b = -.313$, SE .086, $t = -3.63$, $p < .001$); behavioural self-regulation $d = .385$. Reported alongside the by-sex invariance and DIF above, which are what license the comparison — provisionally, at the total-score level, in the collapsed format. | §3.4 |
| **Design projection from the variance decomposition** *(Layer 3, added after the Wave 2 analysis was closed)* | Averaging over independent occasions: $k = 3$ gives .689–.723, $k = 4$ gives .729–.772, so three to four occasions are needed for .70. Adding items of the same kind asymptotes at .511. Projection, not a promise; assumptions stated in Text S3. | §4.4, Text S3 |
| **Attribute-matching rule and the enlarged retest set** *(Layer 3, added after the Wave 2 analysis was closed)* | Not adopted. The rule (same class, sex, year, major, height ±1 cm, weight ±1 kg; unique candidate) was tested on the 74 code-confirmed pairs, where a true match is guaranteed: unique hit for 35 of 74 (47%), 31 correct — precision 89% (95% CI 74–96%, Wilson). Applied to the 425 Wave 3 records it gives 121 unique hits, 90 of them not already a primary pair, 82 with PHL-14 at both occasions, of which **78 use no Wave 3 record already in the primary analysis** (the other 4 do) and 5 share a Wave 2 record used in it; the combined **152** pairs give ICC .637 (95% CI .532–.723), so the point estimate stays below .70 while the interval no longer excludes it (§4.5, Table S4, Text S3). Script: `verify_enlarged_set.py` (working repository; needs the class identifier, which is not deposited). | §4.5; Table S4; Text S3 |
| **Wave 1 split-half CFA** *(Layer 3, post hoc)* | Random halving of the Wave 1 sample (stratified, fixed seed 20260717): half 1 ($n = 600$) EFA, half 2 ($n = 593$) CFA by WLSMV, CFI .942, TLI .930, RMSEA .161, SRMR .066. Not an independent sample — the two halves are random halves of the data the exploratory solution came from — so it checks stability within Wave 1; it is reported as supporting evidence on the absolute-fit criterion, not as an independent replication. | §3.1.2; §4.5 limitation 4 |

#### Table S8. Post hoc check of whether the known-groups difference in Wave 2 is carried by the seven items with uniform differential item functioning.

| Score | Items | $\alpha$ | Sports $M$ ($n = 182$) | Non-sports $M$ ($n = 575$) | $t$ | Cohen's $d$ | $r$ with the 14-item total |
|---|---|---|---|---|---|---|---|
| **PHL-14 total (reported)** | 14 | .930 | 5.875 | 5.403 | 5.77 | **.498** | — |
| Purified total | 7 (DIF items removed) | .869 | 5.902 | 5.478 | 5.13 | **.439** | **.964** |
| DIF items only | 7 (DIF items only) | .873 | 5.849 | 5.329 | 5.98 | .519 | .967 |

*Note.* Wave 2 respondents with complete PHL-14 data and a known major type ($n = 757$; 182 sports, 575 non-sports). The seven items with uniform DIF by major type (§3.3) are COG-03, COG-04, COG-05, BEH-02, BEH-03, BEH-04 and BEH-05; removing them leaves COG-01, COG-02, AWA-01, AWA-02, AWA-03, BEH-01 and BEH-06. This analysis is post hoc and exploratory: it was carried out to check whether the group difference is an artefact of the differentially functioning items, not to propose a shorter score, and it does not alter the reported 14-item results. The purified total correlates $r = .964$ with the 14-item total, and the group difference falls only from $d = .498$ to .439, while the seven DIF items alone give .519 — the difference is therefore not carried by the DIF items. Script and output are included in the Figshare deposit.

#### Text S3. Retest details moved from the main text

These are the detailed passages behind the summary given in the main text.

Was the low agreement caused by the longer retest questionnaire? The retest administration departed from the protocol by carrying the full ancillary battery (≈54 items instead of ≈22; §2.10), and Wave 3 did show more repetitive responding. Within the 74 matched pairs, the proportion with a within-person SD $< 0.5$ rose from 20.3% at first administration to 33.8% at retest. Comparing subgroup ICCs points in the opposite direction to that confound: respondents who gave near-uniform answers had somewhat *higher* agreement, not lower (retest SD $< 0.5$: ICC $= .557$ [.214, .777], $n = 25$; SD $\geq 0.5$: ICC $= .437$ [.179, .638], $n = 49$; first-administration SD $< 0.5$: ICC $= .643$ [.219, .864], $n = 15$ versus .411 [.173, .603], $n = 59$). The confidence intervals of these subgroups overlap almost completely, so with 74 pairs the data cannot separate the two explanations — a genuine quality effect from the ceiling-driven variance compression. The subgroup comparison is reported, but it neither confirms nor excludes a fatigue effect, and no interaction test is attempted because it is not estimable with this sample size.

A three-way variance decomposition (person × occasion × item; 74 matched pairs × 14 items × 2 occasions; 2,068 non-missing observations) confirmed that the instability is a shift in the person's overall level rather than item-level noise. The person × occasion component (0.459) was as large as the between-person component (0.480), accounting for 48.9% of their sum, whereas the item-level error projected onto the 14-item mean was only 0.063 (implied composite ICC $= .479$, observed .492). About 88% of the composite's error variance (i.e. of the variance not attributable to the person: 0.459 / [0.459 + 0.063]) is therefore occasion-specific movement of the whole self-rating, not inconsistent responding across items.

This decomposition is the classical separation of transient error from item- and scale-specific error [37]. Framed in those terms, the present data locate the PHL-14's problem squarely in the occasion-specific component — which on these data cannot be separated from occasion-specific response style (limitation 9): internal consistency (which indexes the non-transient part) is high, while the person × occasion interaction — transient error — is as large as the between-person component itself. The low ICC is therefore not evidence of careless answering or of poor item writing, but of a large occasion-specific component in a self-report measure whose between-person variance is already compressed by the ceiling.

**How many occasions would it take? A design projection from the same components.**

The decomposition also answers the question a revision faces — how many administrations would be needed to reach the preregistered criterion of .70. Treating the occasion-specific component (0.459) as independent across occasions, leaving the between-person component at 0.480, and averaging over $k$ administrations gives: $k = 2$, .641 (permissive: item-level error also averages) or .621 (conservative: it does not); $k = 3$, .723 or .689; $k = 4$, .772 or .729. Three to four independent occasions would therefore be required, and which end of that range applies depends on whether the item-level component reduces across occasions: of the 0.063 projected onto the 14-item mean, 0.015 is person × item and does not average out, while the remaining 0.048 does. Adding items of the same kind cannot substitute — the person × occasion component is independent of test length, and the projection asymptotes at .511 however many items are added (14 items .479, 42 items .500, 100 items .506, and .510 at 1,000). Adding *harder* items is a different lever: it acts on the between-person term in the numerator rather than on the occasion term in the denominator, which is why the ceiling remedy of §4.4 is not in tension with this projection. Three assumptions should be stated with the figures: (i) occasion-specific errors are independent across occasions, which memory or practice effects at short intervals would violate, and which a state-driven transient would not satisfy at any interval; (ii) the between-person component stays at 0.480, i.e. the ceiling is unchanged; (iii) the same 14 items under the same administration conditions. The components come from 74 pairs, below the COSMIN threshold of 100, so the item-level term is the least stable of the three.

**How far could pairing error have depressed the ICC? A bound and a simulation.** Adding this analysis responds to the question of whether the low agreement reflects instability of the scale or imperfection of the pairing. The data do not identify mismatched pairs, but they bound their number. Under a two-component mixture in which genuinely matched pairs agree on an attribute with probability $A\_\text{true}$ and incidental collisions agree at the chance rate $A\_\text{chance}$, the observed agreement is $A\_\text{obs} = (1 - f) \cdot A\_\text{true} + f \cdot A\_\text{chance}$, so $f \leq (A\_\text{true} - A\_\text{obs})/(A\_\text{true} - A\_\text{chance})$. Taking the most conservative value $A\_\text{true} = 1$ and the chance rate computed from these 74 pairs' own marginals, the observed sex agreement of 93.2% (chance 59.9%) caps collisions at 16.8% of pairs (≈12 of 74); year of study (87.8% against 60.5%) caps them at 30.8%, and agreement on both attributes (86.5% against 27.0%) at 18.5%. The tightest of these, 16.8%, is the bound quoted in the main text; if genuinely matched pairs agree on sex only 97% of the time, the bound falls to 10.1% (≈7.5 pairs).

If a fraction $f$ of pairs is mismatched and the two administrations are otherwise the same, the observed ICC is attenuated by roughly $(1 - f)$, so the true reliability implied by .492 is about .57 at $f = 13.5\%$ (the observed discordance rate) and about .59 at the 16.8% ceiling. Reaching the preregistered criterion of .70 while observing .492 would require about 30% of pairs (≈22 of 74) to be mismatched — about 1.8 times the 16.8% ceiling, and just under the 30.8% figure under the year-of-study definition. The attribute-based ceilings are not mutually compatible under a single $A\_\text{true}$: taking the 16.8% sex ceiling leaves $A\_\text{true}$ at .999 on sex, .933 on year of study and .985 on agreement on both attributes, whereas the 30.8% year-of-study ceiling would require $A\_\text{true} = 1.080$ on sex and 1.130 on both attributes, above 1 and therefore inadmissible (the 18.5% both-attribute ceiling is inadmissible on the same ground, requiring 1.008 on sex). Only the 16.8% reading is admissible, which is why the 1.8-fold ratio is conditional on it; the 30.8% reading is retained only as a stress case, in which the attenuation implied by .492 is .712, above .70. A Monte-Carlo check (B = 5,000 simulated studies per cell; $n = 74$ pairs; scores generated with the observed across-occasion SD of 0.999 and the stated true reliability, with a proportion $f$ of second-occasion scores replaced by an independent respondent's score drawn from the empirical distribution of the observed retest scores rather than from a normal distribution — the observed scores pile up at the seven-point ceiling and are strongly skewed; ICC(2,1) recomputed in each replicate) reproduces the observed value when $\rho = .70$ and $f = 29.7\%$ (median ICC .495) and gives, for a true reliability of .70: median observed ICC .699 at $f = 0$ ($\text{P}[\text{ICC} \leq .492] = .003$), .607 at $f = 13.5\%$ ($\text{P} = .11$) and .582 at $f = 16.8\%$ ($\text{P} = .17$). Drawing the mismatched scores from a normal distribution instead gives .609 and $\text{P} = .18$ at $f = 13.5\%$ — the two samplers agree to within Monte-Carlo error. One dependence the simulation does not model is that mismatched pairs may not be a random subset of the sample (if the pairs that failed to match are disproportionately low scorers, the direction of the attenuation changes); the bound and the simulation are therefore stated as a sensitivity analysis, not as a correction. Two consequences are stated in the main text: the point estimate stays far below .70 under the sex-based ceiling, and the confidence interval cannot exclude .70 — de-attenuating the interval's upper limit (.648) at the 16.8% ceiling still leaves .78. The simulation script and its output are included in the Figshare deposit.

Two departures from the pre-registered protocol should be noted. First, H9 was executed on the Wave 2 cohort only; the Wave 1 window (July 2026) had closed some five months earlier and retesting was not possible, so no test–retest data exist for Wave 1. Second, the realised sample (74 pairs) fell short of the COSMIN *very good* threshold of 100, and the realised retest questionnaire was substantially longer than the 22-item instrument specified a priori, because the ancillary measures were carried forward into the retest administration — which, as Table S6 shows, carried an unintended co-administered comparator; its ICC is reported descriptively and cannot be read as an instrument-independent baseline (§3.5). **Item-level detail moved from §3.5.** Internal consistency at retest was $\alpha = .949$ (mean inter-item $r = .58$) against $\alpha = .923$ at first administration in the same individuals; item-level ICCs were low across all 14 items (median .39, range .15–.53) rather than concentrated in a few; item means moved in both directions (6 down, 7 up, within $-0.34$ to $+0.29$); completion time was unrelated to the absolute discrepancy ($r = -.029$). Excluding responses that failed either instructional manipulation check gave ICC = .545 [.335, .703], $n = 58$, and excluding those that failed a check or straight-lined gave .553 [.342, .710], $n = 57$; neither point estimate approaches .70. One further, purely diagnostic variant discards the 28% of pairs that differed by more than one point and gives ICC .887 — which is what it must give, since it removes the disagreement it is meant to measure; it is listed in Table S4 for completeness and is not a reliability estimate.

**Interval methods.** The 95% CIs in Table S16 are F-based intervals: the endpoints are the ICC(2,1) estimator evaluated with the mean square for subjects replaced by its lower and upper F limits (df $n - 1$ and $(n - 1)(k - 1)$), which retains the rating-occasion term $k(\mathrm{MSC} - \mathrm{MSE})/n$ and differs by at most .004 from the Shrout–Fleiss form that drops it — the present intervals are reproduced exactly by that form. A percentile bootstrap (B = 2,000, resampling pairs, fixed seed in the deposited script) gives, for the same 74 pairs, [.28, .67] for the total score, [.18, .60] for the cognitive–awareness score and [.35, .71] for the behavioural self-regulation score: the behavioural factor's upper limit crosses .70 under the bootstrap but not under the F-based interval, and the total score's lies below .70 under both.

**Why the paired sample is 74.** The size of the paired sample reflects where the pairing information was lost rather than how strictly pairs were screened afterwards. Of the 776 Wave 2 respondents who answered the re-contact item, 285 agreed (36.7%) and 491 declined (63.3%), with 5 not answering; 244 of the 285 supplied a usable code; the willingness question was answered before Wave 3 existed, so it cannot have been affected by any later analysis decision. The fingerprint rule of Table S4 (same class, sex, year, major, height ±1 cm, weight ±1 kg; unique candidate) was tested on the 74 code-confirmed pairs, where a true match is guaranteed: it returned a unique hit for 35 of 74 (47%), of which 31 were the true partner — precision 89% (95% CI 74–96%, Wilson). It therefore supports but cannot establish identity, and it was not used to expand the primary analysis; the enlarged set it produces (152 pairs, ICC .637, 95% CI .532–.723) is reported in Table S4 as not adopted.

**The Wave 3 rule set in full (moved from §2.7).**

**Wave 3 rule set.** The retest administration applied its own frozen rule set rather than the Wave 1–2 cleaning cascade of §2.5, and the two differ in the opposite direction on attention checks (Table S5, deviation 12): the Wave 1–2 cascade excludes respondents who fail both instructional manipulation checks, whereas Wave 3 excludes on a completion time below 60 s and only flags manipulation-check failures and straight-lining. Responses that fail those checks are therefore retained in the primary H9 analysis, and the analysis that excludes them is reported as a sensitivity check (Table S4; §3.5). The Wave 3 rule set also did not apply the screening exclusion: the two screening items (history of spinal surgery; current musculoskeletal rehabilitation) were administered in Wave 3 as in Waves 1–2 but were **not** used to exclude there, so 28 of the 425 Wave 3 responses (6.6%) were screening-positive and were retained (Table S5, deviation 21). It applies no filter on the Wave 2 willingness item: it was applied to all 425 retest responses, not to the invited subsample alone. Consent for the retest was taken in the same way as for the other two administrations — digital informed consent before proceeding (§2.11) — and every Wave 3 respondent gave it; what the spread affects is the *invited pool*, not the consent

(§3.5; §4.5, limitation 2).

**Retest detail moved from §3.5.**

**Three versions of the retest analysis are therefore reported side by side.** All 74 pairs: ICC = .492 (95% CI .297–.648) — the frozen-rule primary analysis. The 68 code-unique pairs: .496 (.293–.656). The 64 pairs remaining after dropping the 10 whose sex or year disagreed: .565 (95% CI .371–.711, an upper limit that crosses .70; this exclusion is post hoc and data-driven and is not adopted). The retest evidence is therefore not adjudicable on its own: agreement is far below .70 on the preregistered sample, but the data cannot establish whether the deficit reflects instability of the scale or imperfection of the pairing. We treat H9 as not supported on the preregistered sample and the *magnitude* of the instability as unresolved. “Not supported” refers to that preregistered verdict; it does not mean the scale is demonstrably unstable (§4.5, limitation 2).

**The ceiling is a plausible contributor.** Absolute occasion-to-occasion fluctuation was essentially constant across score levels (mean $|\Delta|$ 0.73, 0.75 and 0.71 in the low, middle and high thirds) and smallest near the ceiling (0.58 among those with a baseline mean $\geq 6.5$), so scores do not fluctuate *more* at the top; what is depressed is between-person variance (SD 0.97) against absolute noise of about one point. A three-way variance decomposition (74 pairs $\times$ 14 items $\times$ 2 occasions, 2,068 non-missing observations) found the person $\times$ occasion component (0.459) as large as the between-person component (0.480) against item-level error of only 0.063 projected onto the 14-item mean — about 88% of the composite’s error variance is occasion-specific movement of the whole self-rating [37] (Figure 3c); the decomposition, its assumptions and the design projection it implies are in Supplementary Text S3 and Table S6.

#### Text S4. Wave comparability and response quality (full text)

This section gives the detail behind the summary in the main text and Table S17.

##### Wave comparability and response quality (full detail for main-text §3.7)

Because the two administrations differed in timing and organisation, response-quality indicators were compared across waves to establish that the confirmatory sample was not of lower quality than the exploratory sample.

The two-wave response-quality table is **Table S17** in the supplementary tables.

Wave 2 was not of lower response quality than Wave 1 on any indicator.

**Wave 3 (the retest) was not of the same quality as Wave 2, and this bears on H9.** Because the retest administration carried the full ancillary battery rather than the 22-item protocol version (§2.10, deviation 8), its response-quality indicators were worse than Wave 2’s and, on two of them, worse than Wave 1’s: a run of $\geq 8$ identical consecutive options appeared in 42.0% of Wave 3 responses (Wave 2: 26.3%; Wave 1: 36.1%), and a within-person $SD < 0.5$ in 19.8% (Wave 2: 8.6%; Wave 1: 12.7%). The full ten-indicator three-wave table is Table S3. Two points should be read together with this. First, the elevated repetitive responding is what one would expect from a longer questionnaire administered a second time, and it is recorded as a protocol deviation (§2.10). Second, it does not account for the low retest ICC: within the 74 matched pairs, respondents who gave near-uniform answers were *somewhat more* stable across occasions, not less (retest $SD < 0.5$: ICC = .557 [.214, .777], $n = 25$; $SD \geq 0.5$: ICC = .437 [.179, .638], $n = 49$; §3.5) — but those confidence intervals overlap almost completely, so with 74 pairs the data cannot separate a quality effect from the ceiling-driven variance compression, and we do not claim that they do. We report the quality gap rather than leave it for the reader to find.

**The two waves are administratively separate rather than independent.** Both waves collected the same self-generated anonymous pairing code (maternal surname initial + solar-calendar birth month and day). Comparing the code pools on the cleaned samples (313 unique codes in Wave 1, 233 in Wave 2) yielded 18 shared codes, which enumerated 22 same-code pairs; after requiring agreement on sex, height ($\pm 3$ cm) and weight ($\pm 5$ kg), three of those pairs were confirmed as the same individual in both waves. Because only 27.6% of Wave 1 and 31.2% of Wave 2 respondents supplied a usable code, taking the three confirmed pairs as the numerator gives approximately 35 respondents

($\approx$4% of Wave 2), whereas taking all 18 shared codes as genuine gives approximately 209 ($\approx$27%). How many of the shared codes are genuine overlaps rather than incidental collisions cannot be settled from these data: the attribute check passes 20.8% of pairs in the Wave 1 $\cap$ Wave 3 near-pure collision set (10/48; Table S4), above the 13.6% observed here (3 of 22), and that set cannot be assumed to be a pure-collision baseline while the Wave 1 $\cap$ Wave 2 overlap is itself the question. The overlap is therefore reported as a range ($\approx$4%–27% of Wave 2) rather than a point estimate, and any overlap acts in one direction only — it makes the two waves less independent than the design states (main text §3.7). All confirmatory analyses were repeated with these three respondents excluded, and the results were unchanged (CFI .936 in both; RMSEA .134 vs .135). The two samples are described throughout as *administratively separate*.

**Contrast tests for the cross-wave “reversal” (moved from §3.4).** The contrast is the difference between the two unstandardised regression coefficients, i.e. on the 1–7 response scale (equivalently, a difference of $+0.102$ and $-0.105$ standardised units); the two waves’ standard errors also come from different estimators (ordinary least squares in Wave 1, cluster-robust in Wave 2), so the two contrasts are compared on their point estimates and by bootstrap rather than by a difference test on the standard errors. The bootstrap interval used 2000 resamples per wave, with a cluster bootstrap in Wave 2.

**Layer 3 detail moved from §3.4 (covariate adjustment, which is Layer 2, is in Text S1).**

**Layer 3 (exploratory, not preregistered): exploratory correlates and scores by sex.** (The covariate-adjusted H5 and H7 findings are Layer 2 and are given in Text S1 and Table S12.) Men scored higher than women on the total score ($d = .33$, $p < .001$), licensed only to the extent the invariance test licenses it (total score, five-category collapsed format, provisionally); and three Wave 2 variables that had entered only the retest table — screen time, exercise frequency and the 12-month pain-site frame — correlate $-.185$, $+.249$ and $-.238$ with the total. All three are unadjusted, carry no preregistered hypothesis, run in the direction a postural health literacy scale would predict, and should not be read as validity coefficients. The models, the by-sex means and the exact intervals are set out in Supplementary Text S1.

#### Table S9. The PHL-14 as administered: item wording, legacy item code, factor membership, and the access–understand–appraise–apply process each item draws on.

| # | Item wording (English) | Legacy code | Factor | Health-literacy process |
|---|---|---|---|---|
| 1 | I believe that maintaining good posture has an important effect on my overall health. | COG-01 | 1 | belief (outside the four processes) |
| 2 | When I have persistent pain in my neck, shoulders or lower back, I know I should see a doctor promptly rather than rely on self-treatment or simply putting up with it. | COG-02 | 1 | **appraise** |
| 3 | When I see tutorials online about correcting posture, I can judge whether they are scientifically sound. | COG-03 | 1 | **appraise** |
| 4 | I know that many “instant correction” products promoted online (for example posture sticks) are of doubtful effectiveness. | COG-04 | 1 | **appraise** |
| 5 | I know that the spine has a natural physiological curvature, and that poor posture damages this curvature and affects health. | COG-05 | 1 | **understand** |
| 6 | I consciously check whether my body is overly tense. | AWA-01 | 1 | proprioceptive awareness (outside the four processes) |
| 7 | With my eyes closed, I can clearly sense whether my spine is straight. | AWA-02 | 1 | proprioceptive awareness (outside the four processes) |

| # | Item wording (English) | Legacy code | Factor | Health-literacy process |
|---|---|---|---|---|
| 8 | If discomfort in my neck, shoulders or lower back lasts more than two days, I recognise it as a bodily signal that needs attention rather than something to endure. | AWA-03 | 1 | **appraise** |
| 9 | I deliberately limit how long I keep my head down or sit for long periods. | BEH-01 | 2 | **apply** |
| 10 | I can identify spare moments during the day and consciously use them for postural adjustment or a brief activity. | BEH-02 | 2 | **apply** |
| 11 | Once I notice a postural problem, I set myself a specific improvement goal rather than changing things as they come to mind. | BEH-03 | 2 | **apply** |
| 12 | I sometimes review my recent postural habits and try to adjust them. | BEH-04 | 2 | **apply** |
| 13 | When a postural problem persists, I actively seek guidance from a professional (for example a PE teacher or a rehabilitation therapist) rather than working it out on my own. | BEH-05 | 2 | **access** |
| 14 | When I realise my posture is incorrect, I correct it immediately. | BEH-06 | 2 | **apply** |

*Note.* Translation. The instrument was administered in Chinese; the English wording above is a working translation for readers of this article and was not itself the administered text. The administered Chinese wording, the full response instructions and the daily-life situational frame are reproduced in the Wave 2 questionnaire in the Figshare deposit (https://doi.org/10.6084/m9.figshare.35479741). Response format. Seven points, anchored 1 = completely disagree, 2 = mostly disagree, 3 = somewhat disagree, 4 = neutral / undecided, 5 = somewhat agree, 6 = mostly agree, 7 = completely agree; the response instructions specified a daily-life (non-training) situational frame. Scoring. No item is reverse-keyed. The PHL-14 total is the mean of all 14 items (1–7); factor 1 (cognitive–awareness) is the mean of items 1–8 and factor 2 (behavioural self-regulation) the mean of items 9–14. Missing responses. A score is the mean of the items answered; respondents who left more than three of the core PHL items blank were excluded at cleaning, so the Wave 2 scores rest on 12–14 items for 23 respondents and on all 14 for the rest (§3, Sample description). Eligibility items (not part of the 14, and therefore not numbered in the table above). The administered questionnaire carried two screening items — whether the respondent has ever had spinal surgery, and whether they are currently receiving rehabilitation or physiotherapy for a musculoskeletal problem — and a positive answer to either excluded the respondent in Waves 1 and 2 (§2.5, §2.6); both items were also administered in Wave 3, whose rule set did not apply the exclusion. Three items of the 17-item pool were excluded before Wave 2 — the pain-discrimination item (item 18; it offered a “not applicable” option that was set to missing, giving 1,223 non-missing responses), and the two reverse-keyed items (items 22 and 28, PHL items 11 and 17) — and are not part of the 14. Both reverse-keyed items were scored $8 - x$ before analysis; as administered, item 22 had $M = 4.85$ ($SD = 1.62$) with 9.7% in the two lowest options and 19.5% in the highest, and item 28 $M = 3.82$ ($SD = 1.79$) with 25.6% and 10.2% (Wave 1 analysis sample, $n = 1{,}231$; non-missing 1,229 and 1,228). Framework mapping. The four access–understand–appraise–apply processes are a content specification used to generate the item pool, not a hypothesis about factor structure; column 5 is a post hoc content assignment made for this table. Coverage is uneven: access 1 item, understand 1, appraise 4, apply 5, and 3 items measure proprioceptive awareness or belief, which lie outside the four processes. The digital postural health literacy (DPHL) module, designed to carry access to and appraisal of online information, was not administered.

#### Table S10. Measurement invariance across sex (Wave 2, five-category collapsed response format, unclustered ordinal WLSMV) and item-level DIF by sex.

| Model | $\chi^2$ | df | CFI | TLI | RMSEA | SRMR | $\Delta$CFI |
|---|---|---|---|---|---|---|---|
| Configural | 1113.5 | 152 | .967 | .961 | .130 | .060 | — |
| Metric | 832.7 | 164 | .977 | .975 | .104 | .062 | +**.010** |
| Scalar | 1083.3 | 192 | .970 | .971 | .111 | .060 | −**.008** |

*Note.* Wave 2 respondents with complete PHL-14 data and a known sex: $n = 756$ (286 male, 470 female; two of the 758 listwise respondents did not report sex and enter no sex-grouped model — the invariance models and the DIF screen therefore both use 756). Five-category collapsed format (categories 1–3 pooled for both groups), ordinal models estimated in lavaan with WLSMV, unclustered; the criterion is $\Delta$CFI $\geq -.010$ [27]. The configural baseline fits as poorly as the one by major type (RMSEA .130), so the same three caveats apply (Supplementary Text S1; §3.3).

Item-level DIF by sex (ordinal logistic regression, matched on the rest-score of the other 13 items, Benjamini–Hochberg corrected; $n = 756$):

| Item | Uniform DIF LR $\chi^2$ | $p$ | $q$ | $b$ | SE | OR | Non-uniform $q$ |
|---|---|---|---|---|---|---|---|
| COG-03 | 10.39 | .001 | **.009** | −0.471 | 0.147 | 0.62 | .585 |
| COG-04 | 6.68 | .010 | **.027** | 0.396 | 0.153 | 1.49 | .402 |
| BEH-02 | 6.70 | .010 | **.027** | −0.386 | 0.149 | 0.68 | **.005** |
| BEH-03 | 11.35 | .001 | **.009** | −0.498 | 0.148 | 0.61 | .124 |
| BEH-05 | 8.03 | .005 | **.021** | −0.412 | 0.146 | 0.66 | .893 |

*Note.* Only the five items with uniform DIF at $q < .05$ are shown; the other nine had $q \geq .094$. A positive $b$ means that, at an equal total score, women selected a higher response category. Uniform DIF by sex is therefore present on 5 of 14 items and non-uniform DIF on 1 (BEH-02); for comparison, DIF by major type is present on 7 of 14 items (§3.3).

#### Table S11. Specification, fit and latent correlations of the three-factor ordinal model used to estimate the association between the PHL-14 and the HLS-EU-Q16 (Wave 2).

##### Panel A. Specification and fit

| Element | Value |
|---|---|
| Model | three correlated factors: cognitive–awareness (items 1–8), behavioural self-regulation (items 9–14) and HLS-EU-Q16 |
| Indicators | 14 PHL-14 items, **ordinal, 7 categories**; the 16 HLS-EU-Q16 items, **binary** (very easy / easy = 1, difficult / very difficult = 0 — the scoring rule of §2.8) |
| Estimator | WLSMV (lavaan 0.6-21), `ordered =` on both blocks |
| **Clustering** | **none — unclustered.** lavaan does not support clustered standard errors with categorical data (§2.10, deviation 17); the class-level ICC for the PHL-14 total was .111 |
| Sample | $\boldsymbol{n = 658}$ Wave 2 respondents complete on all 30 items |
| $\chi^2$ (scaled) / df | 1027.5 / 502 |
| CFI / TLI | **.985** / .987 |
| RMSEA / SRMR | .040 / .066 |

##### Panel B. Latent correlations (standardised), with 95% CI

| | Cognitive–awareness | Behavioural self-regulation | HLS-EU-Q16 |
|---|---|---|---|
| Cognitive–awareness | — | **.830** [.807, .852] | **.506** [.421, .590] |
| Behavioural self-regulation | | — | **.515** [.431, .599] |
| HLS-EU-Q16 | | | — |

*Note.* Observed-score correlations on the same 658 respondents, for comparison: PHL-14 total $\leftrightarrow$ HLS-EU-Q16 .408; cognitive–awareness .378; behavioural self-regulation .380.

**Preferred reading.** Of the specifications in Panel C, the main specification is the reading reported in §2.9 item 1(b) and §3.4: it corrects **item-level** measurement error only, so it is the reading that corresponds to a cross-sectional association rather than to stability over time, and it puts the two instruments' shared variance at about a quarter ($.506^2 = .26$). It sits below the .90 and .66 disattenuations of §2.9 item 1(b) and above the .45 one obtained with both instruments' $\alpha$; the .634 / .619 variant, in which the HLS-EU-Q16 items keep their four response categories, is the least favourable of the three and is reported as such.

**Panel C. Sensitivity specifications**

| Specification | Fit | Latent correlation with HLS-EU-Q16 |
| --- | --- | --- |
| Main specification (above) | CFI .985, TLI .987, RMSEA .040, SRMR .066 | CA **.506**, BH **.515** |
| PHL-14 items collapsed to a single factor | CFI .977, TLI .981, RMSEA .048, SRMR .071 | **.531** [.451, .611] |
| HLS-EU-Q16 items kept at their original 4 categories (reverse-coded, $5 - x$) | CFI .983, RMSEA .060, SRMR .053 | CA **.634** [.593, .675], BH **.619** [.579, .658] |

**How this table is used.** §2.9 item 1(b) sets out three reliability-based disattenuations of H3 (.90, .66 and .45) and then this model's estimate. The latent correlation corrects item-level measurement error only: it does not involve the occasion-to-occasion component that the two-week ICCs carry (§3.5, §4.2), which is why it corresponds to a cross-sectional association rather than to stability over time. The model is reported in §2.9 item 1(b) and §3.4, and is classified Layer 2 in Table S7. It does not change the preregistered verdict on H3. It is reproducible from the analysis script and output deposited with the data.

#### Table S12. Sensitivity analyses: covariate-adjusted associations for H5 and H7 in Wave 2 (Layer 2, interpretive) and a design projection from the three-way variance decomposition of the retest data (Layer 3, exploratory).

Nothing in this table was preregistered. The covariate-adjusted associations are Layer 2 (interpretive): they bear on how far the H7 difference reaches, not on whether H7 was met — H5 and H7 keep the verdicts they earned on the criteria written into the protocol, which are zero-order comparisons and were reported as run (§3.8). The design projection is Layer 3 (exploratory) and is not used to interpret any preregistered result. What this table shows is how far those zero-order results survive adjustment for variables collected in the same wave.

**Panel A. H5 criterion-related associations, zero-order and adjusted**

| Association (Wave 2) | Zero-order | $n$ | Adjusted for the four covariates | 95% CI | $n$ |
| --- | --- | --- | --- | --- | --- |
| PHL-14 ↔ NRS pain intensity (Pearson) | −.217 | 755 | **−.210** | −.278, −.141 | 753 |
| PHL-14 ↔ NMQ 7-day pain-site count (Spearman) | −.176 | 711 | **−.174** | −.245, −.101 | 709 |

*Note.* Adjustment by residualisation: each variable is regressed on the four covariates and the residuals are correlated (ranks used for the Spearman row). Covariates: sex (1 = male, 2 = female), year of study (1–4), self-reported daily screen time (1–6) and exercise frequency (1–4), all self-report and entered as ordinal codes. Two of the 755 NRS respondents have a missing covariate. The zero-order column reproduces Table 5 exactly.

**Panel B. H7 known-groups difference, before and after covariates (linear models, cluster-robust standard errors by teaching class)**

| Model | Sports–non-sports $b$ | Cluster-robust SE | $t$ | $p$ | $R^2$ |
|---|---|---|---|---|---|
| *sport_major* alone ($n = 756$) | **+0.470** | 0.107 | +4.39 | $< .001$ | .043 |
| + sex | +0.383 | 0.111 | +3.46 | $< .001$ | .048 |
| + sex + year of study | +0.230 | 0.103 | +2.23 | .027 | .066 |
| **+ sex + year + screen time + exercise** | **+0.032** | 0.104 | +0.31 | .75 | .124 |

Covariate coefficients in the full model: sex $-0.144$ (with sex coded 1 = male, 2 = female, so women score lower), year of study $+0.233$, screen time $-0.146$, exercise frequency $+0.208$. Entering year of study as three dummy variables instead of a linear term leaves the major-type coefficient at $+0.027$ (cluster-robust SE 0.103, $p = .80$). On the fuller Wave 2 sample that does not require complete item data ($n = 779$), the coefficient falls from $+0.458$ to $+0.014$ (cluster-robust SE 0.097). The unadjusted coefficient on the $n = 757$ sample used in Table S15 is $+0.472$ (cluster-robust SE 0.107, $t = 4.42$), against the Welch $t = 5.77$ reported there.

**Panel C. Design projection: ICC(2,1) of a mean over $k$ independent occasions**

| Occasions $k$ | Permissive (item-level error also averages) | Conservative (item-level error does not average) |
|---|---|---|
| 1 (single administration) | .479 | .479 |
| 2 | .641 | .621 |
| 3 | **.723** | .689 |
| 4 | .772 | **.729** |
| 5 | .805 | .755 |

**Panel D. Design projection: ICC(2,1) of a single occasion as the number of items increases (same kind of item)**

| Items | 14 | 28 | 42 | 56 | 100 | large $m$ |
|---|---|---|---|---|---|---|
| ICC(2,1) | .479 | .494 | .500 | .502 | .506 | **.511** |

*Note.* The projection uses the three-way variance decomposition reported in Supplementary Text S3 (person 0.480; person × occasion 0.459; item-level error projected onto the 14-item mean 0.063, of which 0.015 is person × item and does not average out across occasions). At $k = 1$ the projection reproduces the decomposition's implied composite ICC of .479 against an observed .492 (that value, the one quoted in Text S3, keeps the negligible occasion × item term inside the residual; retaining that term in the item-level error instead gives 0.4785, i.e. .478 — a difference in the third decimal that does not change any projection above). Three assumptions: (i) occasion-specific errors are independent across occasions — memory or practice effects at short intervals would violate this, and a state-driven transient would not average out at any interval; (ii) the between-person component stays at 0.480, i.e. the ceiling is unchanged; (iii) the same 14 items under the same administration conditions. This is a projection from 74 pairs, not a result; it is reported to turn a known variance structure into a design requirement, and it is not a claim that any particular number of retests would in fact reach .70.

#### Table S13. Item-level descriptive statistics and floor/ceiling percentages in Wave 2.

| Item | Content | $M$ | $SD$ | Skew | Floor % | Ceiling % |
|---|---|---|---|---|---|---|
| 1 | Posture matters for overall health | 6.35 | 1.03 | −2.02 | 0.7 | **62.0** |
| 2 | Persistent pain warrants medical consultation | 5.93 | 1.37 | −1.34 | 1.8 | **50.0** |
| 3 | Can judge whether an online tutorial is credible | 5.29 | 1.48 | −0.45 | 1.1 | **30.5** |
| 4 | Skeptical of “instant correction” products | 5.80 | 1.56 | −1.41 | 3.4 | **48.7** |
| 5 | Knows spinal physiological curvature | 6.09 | 1.18 | −1.53 | 1.2 | **51.2** |

| Item | Content | $M$ | $SD$ | Skew | Floor % | Ceiling % |
|---|---|---|---|---|---|---|
| 6 | Consciously checks for bodily tension | 5.60 | 1.38 | −0.80 | 1.5 | **36.5** |
| 7 | With my eyes closed I can clearly sense whether my spine is straight | 4.89 | 1.38 | −0.12 | 1.3 | **17.9** |
| 8 | Two-day discomfort signals something to attend to | 5.61 | 1.32 | −0.82 | 1.2 | **34.0** |
| 9 | Deliberately limits head-down / prolonged sitting | 5.38 | 1.40 | −0.60 | 1.5 | **29.3** |
| 10 | Uses fragmented time for postural adjustment | 5.26 | 1.31 | −0.31 | 0.7 | **23.2** |
| 11 | Sets specific postural improvement goals | 5.21 | 1.34 | −0.30 | 0.7 | **23.2** |
| 12 | Reviews recent postural habits | 5.39 | 1.22 | −0.38 | 0.7 | **24.4** |
| 13 | Seeks professional guidance | 5.14 | 1.41 | −0.24 | 0.8 | **24.5** |
| 14 | Corrects posture immediately once aware | 5.30 | 1.25 | −0.29 | 0.5 | **23.0** |

*Note.* Item codes used in the text: items 1–5 = COG-01…COG-05 (cognitive), 6–8 = AWA-01…AWA-03 (awareness), 9–14 = BEH-01…BEH-06 (behavioural self-regulation); items 1–8 belong to the cognitive–awareness factor and items 9–14 to the behavioural self-regulation factor.

#### Table S14. Measurement invariance across major type (Wave 2; $n = 182$ sports, $n = 575$ non-sports).

| Model | $\chi^2$ | df | CFI | TLI | RMSEA | SRMR | $\Delta$CFI |
|---|---|---|---|---|---|---|---|
| Configural | 1088.3 | 152 | .966 | .959 | .128 | .060 | — |
| Metric | 778.0 | 164 | .978 | .975 | .100 | .062 | +**.012** |
| Scalar | 1030.7 | 192 | .969 | .971 | .108 | .060 | −**.009** |

*Note.* Five-category collapsed response format (categories 1–3 pooled in both groups); ordinal models estimated in lavaan with WLSMV, unclustered; the criterion is $\Delta\mathrm{CFI} \geq -.010$ [27]. The scaled $\chi^2$ values are on WLSMV scales that are not comparable across the three models and are not to be subtracted; the $\chi^2$ rise of 252.7 at the scalar step (df +28) and the fall of 310.3 at the metric step (df +12) are therefore not read as difference tests — invariance is judged on $\Delta$CFI and $\Delta$RMSEA only (−.028 metric, +.008 scalar). The scalar step adds 28 df ($192 - 164$) because lavaan's delta parameterization frees 14 intercepts and 14 scale parameters while the thresholds are equated across groups (4 thresholds × 14 items = 56 equalities): 56 constraints − 28 newly free parameters = 28 df.

#### Table S15. Known-groups comparison: sports versus non-sports majors (H7).

| Score | Sports $M$ ($SD$), $n = 182$ | Non-sports $M$ ($SD$), $n = 575$ | $t$ | Cohen's $d$ |
|---|---|---|---|---|
| PHL-14 total | 5.88 (0.97) | 5.40 (0.94) | 5.77 | **0.498** |
| Cognitive–awareness | 5.93 (1.01) | 5.62 (0.94) | 3.68 | 0.325 |
| Behavioural self-regulation | 5.80 (1.07) | 5.11 (1.11) | 7.49 | **0.623** |

*Note.* Welch $t$ tests; all three comparisons $p < .001$.

#### Table S16. Test–retest agreement over a median 14-day interval ($n = 74$ pairs).

| Scale | First M (SD) | Retest M (SD) | ICC(2,1) | 95% CI | SEM | $SDC_{95}$ |
| --- | --- | --- | --- | --- | --- | --- |
| PHL-14 total (14 items) | 5.24 (0.97) | 5.22 (1.03) | **.492** | .297–.648 | 0.71 | 1.98 |
| Cognitive–awareness (8 items) | 5.46 (1.09) | 5.37 (1.04) | **.390** | .178–.567 | 0.83 | 2.31 |
| Behavioural self-regulation (6 items) | 4.94 (1.05) | 5.02 (1.18) | **.552** | .372–.693 | 0.75 | 2.08 |

*Note.* Three-row extract of Table S6. ICC(2,1) = two-way random effects, absolute agreement, single measurement; $SEM = SD \times \surd(1 - ICC)$ using the pooled across-occasion SD; $SDC_{95} = 1.96 \times \surd 2 \times SEM$. The 95% CIs are F-based, not bootstrap intervals; the exact form (which retains the rating-occasion term) and the percentile bootstrap intervals are in Supplementary Text S3.

#### Table S17. Response-quality indicators in Waves 1–2 (raw samples). Wave 3 indicators are reported in the text and in full in Table S3.

| Indicator | Wave 1 ($N = 1{,}466$) | Wave 2 ($N = 870$) |
| --- | --- | --- |
| Median completion time | 3.4 min | **4.7 min** |
| Completed in $< 2$ min | 18.8% | **5.1%** |
| Both manipulation checks incorrect | 9.4% | **6.5%** |
| One manipulation check incorrect | 21.2% | **14.2%** |
| Longest run of identical consecutive responses (median) | 6.0 | **5.0** |
| Run of $\geq 8$ identical options | 36.1% | **26.3%** |
| Within-person $SD < 0.5$ | 12.7% | **8.6%** |
| Overall exclusion rate | 16.0% | **10.2%** |

*Note.* The two instructional-manipulation-check rows are proportions of the responses entering that check — Wave 1: 127/1,358; Wave 2: 54/835 — not of all raw responses, which is why they differ from the raw-sample denominators in the column headings; the overall exclusion rate is of all raw responses. “Within-person SD $< 0.5$”, “longest run” and “run $\geq 8$” are computed on the 17 PHL items for all three waves with one consistent definition. Wave 3 indicators are given in the text and in full in Table S3.
